# Greater spatial reconfiguration and reduced temporal flexibility in major depression measured with functional near-infrared spectroscopy

**DOI:** 10.64898/2026.12.28.26371588

**Authors:** Hongzhou Wu, Mengqi Niu, Yiping Luo, Yiran Shao, Yuxuan Xing, Elijah Agoalikum, Haiyu Zhang, Jinming Xiao, Chengxiao Yang, Abbas F Almulla, Yingqian Zhang, Bharat B Biswal, Benjamin Klugah-Brown, Xia Deng, Michael Maes

**Author notes:** These authors contributed equally (Hongzhou Wu, Mengqi Niu). **Corresponding authors: Prof. Dr. Michael Maes, M.D., Ph.D., Dr. HC** Address: International NIMETOX Center; Sichuan Provincial Center for Mental Health, Sichuan Provincial People’s Hospital, School of Medicine, University of Electronic Science and Technology of China, Chengdu 610054, China, **Dr. Xia Deng** Address: International NIMETOX Center; Sichuan Provincial Center for Mental Health, Sichuan Provincial People’s Hospital, School of Medicine, University of Electronic Science and Technology of China, Chengdu 610054, China.

## Abstract

Understanding how cortical hemodynamic states adapt to cognitive demands is important for characterizing cortical dysfunction in major depressive disorder (MDD), yet their joint expression in oxygenated (HbO) and deoxygenated (HbR) hemoglobin signals remains poorly characterized. We applied joint coactivation pattern (CAP) analysis to functional near-infrared spectroscopy recordings at rest and during graded N-back tasks (MDD, n = 71, and healthy controls, n = 34). HbR retained 79.1% of its state entropy after conditioning on HbO. Integrating both signals revealed four reproducible cortical hemodynamic states (held-out adjusted Rand index, 0.844). In the pooled sample with complete data (n = 95), eight temporal measures explained an additional 25.2% of the variance in depression severity beyond age, sex, body mass index, metabolic syndrome and smoking. A separate model with two temporal indices explained an additional 18.9% beyond the same covariates. Greater temporal rigidity and weaker recruitment of a state spatially associated with vision (CAP2) each tracked greater depression severity after accounting for the other. Participants with MDD showed greater spatial reconfiguration between conditions, yet switched less frequently between states during the task. At the highest memory load, they remained in CAP3 and CAP4 for about two seconds longer per visit and made one fewer entry into CAP2 per minute. These findings show how greater spatial reconfiguration can coexist with reduced temporal flexibility and link depression severity to the persistence and selective recruitment of cortical states.

## Introduction

Understanding how the spatial and temporal organization of brain activity supports cognition, and how this organization changes in disease, has long been a central question in cognitive neuroscience [1–4]. Much of our current understanding of large-scale human functional organization has emerged from functional magnetic resonance imaging (fMRI). This work has demonstrated that network integration varies with cognitive demands and predicts performance, while shared brain states support cognitive control across diverse tasks [1,2]. These advances have also connected functional organization to clinically meaningful variation: combined resting-state and task-based fMRI has identified biotypes of depression and anxiety distinguished by symptoms, cognitive performance and treatment response, while studies of major depressive disorder (MDD) have revealed altered relationships between intrinsic activity and working-memory activation [5,6]. However, the cost, limited portability and restrictive acquisition environment of conventional fMRI make repeated assessments across clinical and everyday settings challenging [7,8]. Extending these insights beyond the scanner therefore calls for accessible approaches that can characterize cortical hemodynamic organization across repeated measurements and changing cognitive demands.

Functional near-infrared spectroscopy (fNIRS) offers this opportunity by optically estimating changes in oxygenated (HbO) and deoxygenated (HbR) hemoglobin concentrations. Its portability, relatively low cost and compatibility with wearable systems facilitate measurements across experimental and naturalistic settings [7,8]. Recent platforms have demonstrated reproducible resting-state connectivity and task-evoked activation, with repeated sampling improving the reliability of individual functional profiles [7,9]. These capabilities have enabled increasingly detailed investigations of cognition and psychiatric dysfunction. During working memory, wearable fNIRS has resolved distinct activation dynamics across prefrontal subregions and linked their temporal engagement and connectivity to individual performance [10]. In MDD, task-based studies have identified altered frontal activation and frontotemporal connectivity, while analyses of static and dynamic connectivity have related optical signals to depressive, anxious and anhedonic symptoms [11,12]. A systematic review of 64 studies likewise found attenuated cerebral hemodynamic changes in depression, while calling for larger samples and standardized methods [13]. This evidence supports the cognitive and clinical relevance of fNIRS. It also motivates a more direct description of how cortical activity unfolds: which spatial configurations recur, how long they persist and how their recruitment changes as cognitive demands increase.

Coactivation pattern (CAP) analysis addresses these questions by clustering individual imaging frames by spatial similarity, yielding recurring activity patterns and their temporal sequences [14]. The approach has developed substantially in fMRI, with applications spanning cognitive performance, depressive symptoms and the heterogeneity of mood disorders [15–17]. Its application to fNIRS and related diffuse optical tomography remains sparse. An initial resting-state investigation identified six recurring CAPs and structured transitions from HbR-derived signals in thirteen healthy adults, including anticorrelated pairs and states of global positive and negative amplitude [18]. A subsequent study estimated HbO and HbR CAPs separately, revealing distinct spatial and temporal organization, clearer organization, clearer for HbR than for HbO, despite substantial similarity between their time-averaged networks [19]. Both studies examined healthy participants at rest and identified states separately using signals from individual chromophores; neither jointly clustered synchronized HbO and HbR patterns. This distinction matters because similar averaged networks can conceal different information about transient state organization. Simultaneous fNIRS and calibrated fMRI measurements further show that HbO and HbR relationships with hemodynamic and metabolic indices vary differently with flow-metabolism coupling [20]. An integrated CAP framework could therefore help determine whether the combined spatial expression of these signals defines a reproducible state repertoire, captures information beyond HbO alone and reveals how cortical hemodynamic states adapt from rest to cognitive challenge. How these adjustments relate to the severity of individual symptom domains across patients and controls remains unclear.

Here, we address this gap by developing a joint HbO-HbR CAP framework in individuals with MDD and healthy controls across rest and graded N-back conditions. We combined synchronized HbO and HbR signals before clustering, assessed the reproducibility of the resulting states and quantified HbR information beyond HbO. Within a systems biology framework, our primary objective was to quantify how much interindividual variation in symptom severity cortical hemodynamic state organization could explain. We examined whether greater symptom severity was associated with reduced temporal flexibility, reflected in longer state dwell times and lower switching rates. For the secondary group comparisons, we hypothesized that participants with MDD would show greater state persistence and less frequent switching than healthy controls. We examined individual CAP measures and combined related measures into indices of temporal rigidity, state recruitment and spatial reconfiguration. Additional analyses of spatial reconfiguration, sequence complexity, directed transitions and the task-related recruitment of specific states were exploratory.

## Results

The sample comprised 105 paired analysis units (71 MDD and 34 healthy controls). Table 1 summarizes their demographic and clinical characteristics.

**Table 1.**
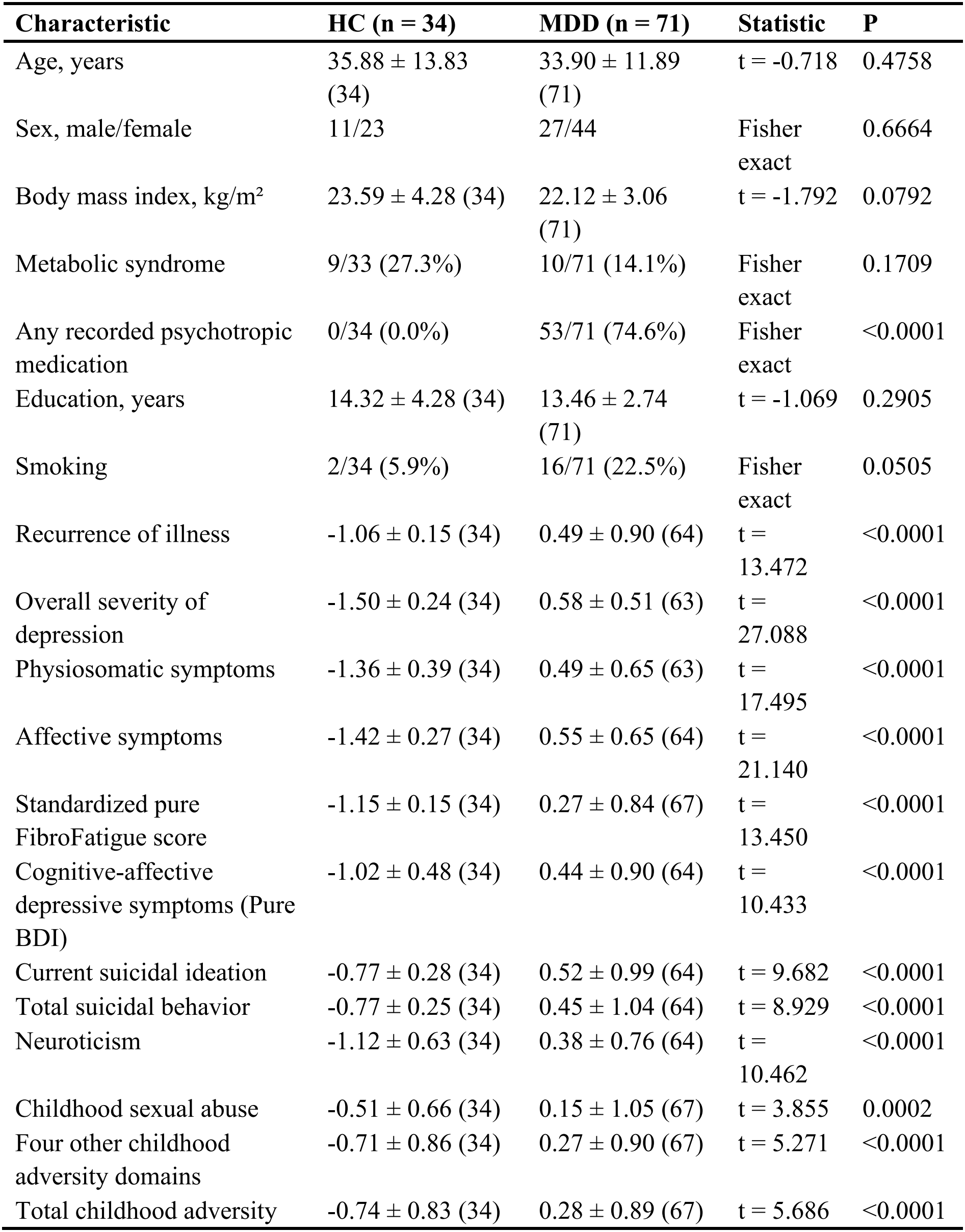
Demographic and clinical characteristics of the CAP analysis sample. Values are mean ± SD (available n) for continuous measures. Sex is reported as male/female counts. Other categorical measures are shown as n/available N (%). Metabolic syndrome status was missing for one control. Continuous variables were compared using two-sided Welch t-tests and categorical measures using two-sided Fisher exact tests. P values are unadjusted descriptive comparisons. Medication use denotes recorded use of one or more psychotropic drugs. Of 71 patients, 51 used antidepressants, 33 benzodiazepines, 5 mood stabilizers and 27 antipsychotics. A patient could use more than one class. Clinical measures are supplied as transformed scores, not raw questionnaire totals. Counts follow the 105 analysis units; score provenance and identifier mapping are detailed in Supplementary Methods SM**1** and Table S1. CAP, coactivation pattern. BDI, Beck Depression Inventory–II. HC, healthy control; MDD, major depressive disorder; SD, standard deviation.

### Complementary HbO-HbR information, CAP spatial organization and cognitive associations

HbR retained 79.1% of its state entropy after conditioning on HbO (95% CI, 77.8–80.4%): 1.455 of 1.839 bits, with 0.384 bits shared between chromophores (Figure 1A). Adding HbO–HbR co-occurrence features produced a small improvement in task-load decoding, reducing held-out logarithmic loss by 0.0069 bits per block (95% CI, 0.0022–0.0114; Figure 1B).

**Figure 1.**
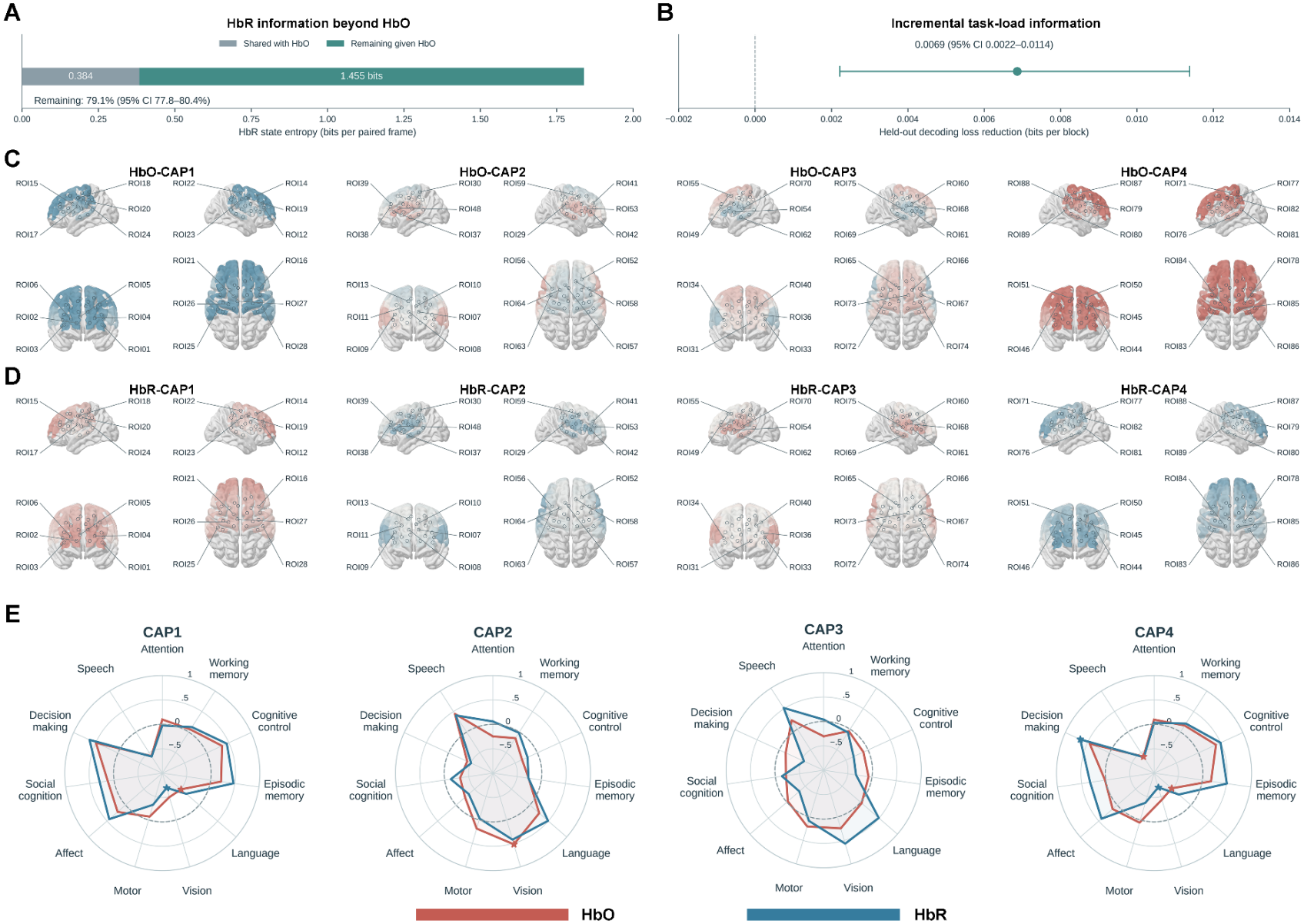
Complementary hemoglobin information, CAP spatial organization and cognitive annotation of joint coactivation patterns. (A) Decomposition of deoxygenated hemoglobin (HbR) state entropy into information shared with oxygenated hemoglobin (HbO) and conditional entropy remaining after observing the HbO state. Estimates were averaged equally across conditions and participants; the percentage denotes the residual-information fraction. (B) Reduction in held-out logarithmic loss when HbO–HbR co-occurrence features were added to HbO occupancy for task-load classification. The point and horizontal interval indicate the estimate and participant-bootstrap 95% confidence interval (CI); the dashed line indicates no information gain. (C, D) HbO and HbR readouts of the four coactivation patterns (CAPs) fitted jointly across rest and N-back conditions. Warm and cool colors indicate positive and negative recording-standardized centroid amplitudes. Markers identify the 85 physical channels contributing to clustering; ROI labels are distributed across CAPs for readability, with complete labels in Figures S1a and S1b. Surface interpolation is for visualization. (E) Spatial Spearman correlations between absolute CAP amplitudes and 11 cognitive-domain maps across 70 measured cortical parcels. Coral and blue profiles represent HbO and HbR, respectively; the dashed circle denotes zero correlation. Star-shaped markers indicate two-sided spatial-rotation tests surviving Benjamini-Hochberg false discovery rate (FDR) correction across both readouts and all 11 domains within each CAP (q < 0.05). The profiles describe spatial correspondence with meta-analytic maps.

Joint analysis identified four spatially distinct CAPs across 85 channels (Figure 1C, D; Figures S1a, S1b and S2A–D). CAP1 showed broadly negative HbO and positive HbR amplitudes, while CAP4 showed the opposite profile. CAP2 and CAP3 had more heterogeneous HbO distributions, including opposing amplitudes in inferior frontal regions, alongside predominantly negative and positive HbR amplitudes, respectively. The four-state solution was reproducible across independent training subsets (mean held-out adjusted Rand index, 0.844; SD, 0.057). Assignment agreement under alternative channel-quality thresholds ranged from 85.4% to 96.8%, and retention and usable-channel coverage did not differ significantly between groups (**Figures S3a and S3b; Table S1; Supplementary Results SR1**).

Cognitive annotation showed distinct spatial correspondence profiles across these states (Figure 1E; Figure S2E, F; Table S2). CAP2 absolute HbO amplitudes were positively correlated with the meta-analytic vision map (ρ = 0.521, q = 0.035), while CAP4 absolute HbR amplitudes were positively correlated with the decision-making map (ρ = 0.665, q = 0.041) and negatively correlated with the vision map (ρ = −0.696, q = 0.018). CAP1 and CAP4 also showed inverse associations with language. Refitting the joint atlas in a random 80% subsample recovered all four CAPs (all spatial r > 0.998) and their cognitive-domain profiles (Spearman ρ = 0.973–1.000; **Figure S3c and Table S3**). All seven significant associations and the separate HbO/HbR results are reported in **Supplementary Results SR1 and Figures S4a–S4c**.

### Reduced spatial correspondence and greater CAP reconfiguration in MDD

During 1-back, frame-to-centroid cosine similarity was lower in patients than in controls for CAP1, CAP3 and CAP4 (β = −0.043, −0.057 and −0.045; q = 0.012, 0.012 and 0.002), while CAP3 Euclidean distance was greater at rest (β = 0.367, q = 0.018; Figure 2A). Participant-specific maps showed corresponding reductions in similarity to shared centroids, involving all four CAPs at rest and CAP1, CAP3 and CAP4 during 1-back (Figure 2B; **Figure S5**).

**Figure 2.**
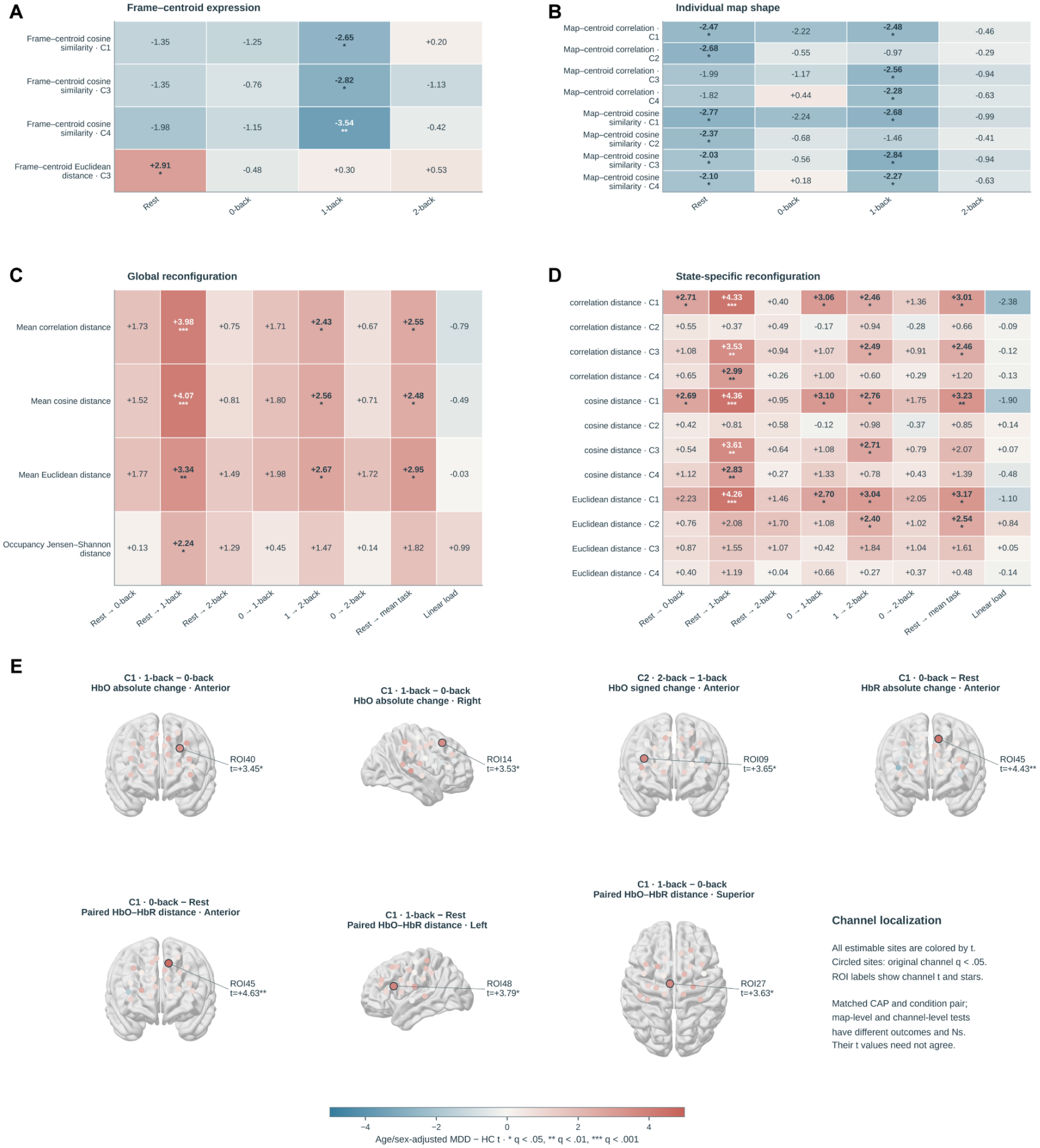
Group differences in the spatial expression and reconfiguration of joint HbO–HbR coactivation patterns. (A) Frame-to-centroid cosine similarity and Euclidean distance for the indicated CAPs and conditions. (B) Correlation and cosine similarity between participant-specific CAP maps and the corresponding group centroid. (C) Global reconfiguration, summarized by mean spatial distances across CAPs and Jensen–Shannon distance between occupancy distributions. (D) CAP-specific correlation, cosine and Euclidean distances between conditions. Mean-task reconfiguration is the equally weighted mean of the three rest-to-load distances; linear load is half the difference between rest-to-2-back and rest-to-0-back distances. Heatmap colors and numbers show age- and sex-adjusted MDD–HC t-statistics calculated with heteroskedasticity-consistent HC3 standard errors. (E) Channel-level localization of significant changes in CAP–condition combinations with significant corresponding state-level or global spatial-distance effects. The top row shows absolute or signed HbO/HbR changes, and the bottom row shows paired HbO–HbR Euclidean changes. All estimable channels are colored by t; outlined and labeled channels survive cross-channel FDR correction. Grey markers indicate unavailable tests. Channel-level amplitudes and whole-map distances are distinct endpoints. Positive t indicates higher values in MDD. Stars retain the correction from each complete analysis family: *q < 0.05, **q < 0.01 and ***q < 0.001. HC, healthy controls; MDD, major depressive disorder; CAP, coactivation pattern.

These within-condition differences were accompanied by greater spatial reconfiguration between conditions. Averaged across CAPs, correlation, cosine and Euclidean distances were higher in MDD for rest-to-1-back, mean rest-to-task and 1-back-to-2-back reconfiguration (all q ≤ 0.046; Figure 2C). The rest-to-1-back change in the occupancy distribution was also greater (q = 0.044). State-specific effects involved all four CAPs: CAP1 and CAP3 showed greater correlation and cosine distances from rest to 1-back and from 1-back to 2-back (all q ≤ 0.033); additional effects involved CAP1 from rest to 0-back and from 0-back to 1-back, CAP4 at rest to 1-back and CAP2 for mean rest-to-task and 1-back-to-2-back Euclidean distances (Figure 2D; **Figure S6**). No group difference in these distances survived correction for rest-to-2-back or 0-back-to-2-back, so the effects were concentrated in contrasts involving 1-back.

Channel-level analyses localized these changes to frontal and postcentral regions (Figure 2E). From 0-back to 1-back, absolute CAP1 HbO changes were greater in MDD in the right middle and left superior frontal gyri. From 1-back to 2-back, the signed CAP2 HbO change was more positive in MDD in the right middle frontal gyrus (ROI09, β = 0.326, q = 0.040). From rest to 0-back, the left superior frontal gyrus (ROI45) showed greater absolute CAP1 HbR change (q = 0.003) and greater joint HbO–HbR distance (q = 0.002). Joint distances also increased in the left inferior frontal and postcentral regions. Complete contrasts, channel effects and anatomical assignments are reported in **Supplementary Results SR2, Figures S7a–S7b, S8a–S8b and S9 and Tables S4 and S5**.

### Reduced temporal complexity and greater CAP persistence in MDD

Greater spatial reconfiguration was accompanied by more constrained temporal organization. MDD showed lower sequence complexity and transition entropy, higher predictability and self-transition probability, and fewer switches during 0-back and 2-back (Figure 3A–C). Switching rates were 1.674 and 2.628 switches/min lower, respectively (q = 0.030 and q < 0.001). These differences persisted in mean-task values (all q < 0.007). Because these metrics are derived from the same state sequences and several are mathematically related, they describe one effect rather than independent findings. Condition means and task contrasts are shown in **Figures S10a, S10b and S11A–C.**

**Figure 3.**
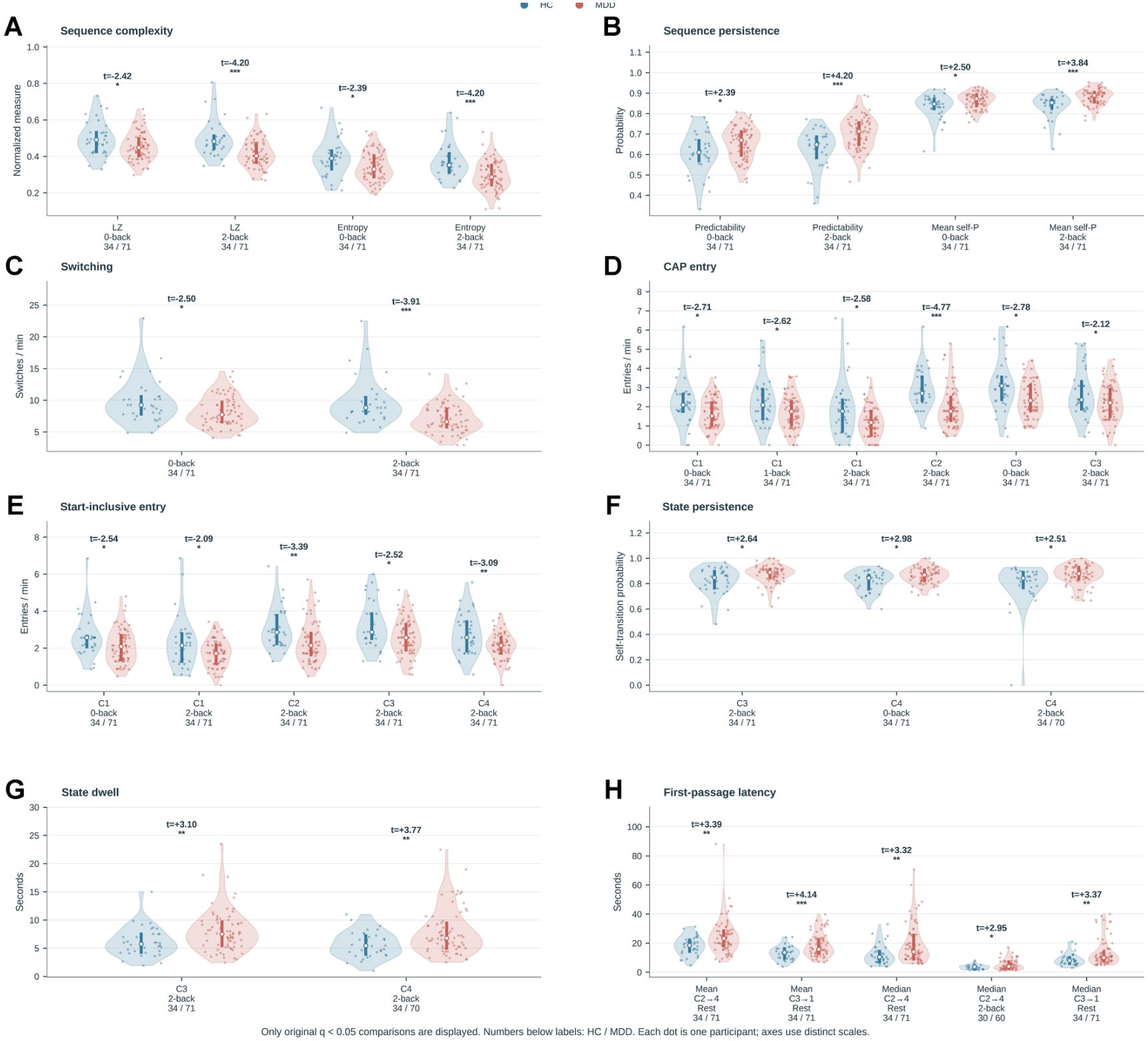
Altered temporal organization of joint HbO-HbR coactivation patterns in major depressive disorder. (A) Normalized Lempel-Ziv (LZ) complexity and transition entropy. (B) Transition predictability and mean self-transition probability. (C) Switching rate. (D, E) CAP-entry rates excluding or including the beginning of each continuous segment, respectively. (F) State-specific self-transition probability. (G) Mean dwell time. (H) Mean or median first-passage latency along the indicated directed paths. Violin outlines show participant distributions within the observed range; dots represent individuals, white markers indicate medians, and thick segments indicate interquartile ranges. Blue denotes healthy controls (HC), and coral denotes major depressive disorder (MDD). Numbers beneath each category give the available HC/MDD sample sizes. First-passage estimates require an observed passage along the specified path. Only significant condition-specific comparisons within the selected endpoint set are displayed. The printed t statistics and stars derive from age- and sex-adjusted HC3 group tests, with FDR correction performed in the complete metric/context families. *q < 0.05, **q < 0.01 and ***q < 0.001. Axes retain the units and scales of each metric; complementary or rescaled measures are not independent replications. CAP, coactivation pattern.

At the state level, CAP1 entry rates were lower in MDD across task loads, and CAP3 entry rates were lower during 0-back and 2-back. CAP2 entry was particularly reduced during 2-back (β = −0.998 entries/min, q < 0.001), with a more negative 2-back-minus-0-back contrast in MDD (β = −0.584 entries/min, q = 0.026; Figure 3D; Figures S10b and S11D). Including segment starts revealed lower entry rates for CAP1 during 0-back and all four CAPs during 2-back (Figure 3E). Reduced state recruitment was accompanied by increased state persistence: CAP4 self-transition probability increased during 0-back, and CAP3/CAP4 self-transition probabilities increased during 2-back (all q ≤ 0.027; Figure 3F). Mean dwell times during 2-back were longer by 1.931 s for CAP3 (q = 0.005) and 2.340 s for CAP4 (q = 0.001; Figure 3G).

First-passage analyses identified path-specific delays at rest (Figure 3H). Mean latency was longer from CAP2 to CAP4 (β = 6.353 s, q = 0.004) and CAP3 to CAP1 (β = 5.370 s, q < 0.001), with corresponding increases in median latency. Median CAP2-to-CAP4 latency was also longer during 2-back (β = 1.686 s, q = 0.012; 30 HC and 60 MDD with an observed passage). Additional contrasts and separate-atlas results, including comparable high-load changes in HbO-derived dynamics, are detailed in **Supplementary Results SR3, Figures S11H, S12a–S12d and S13, and Table S6**.

### Task-related alterations in directed CAP transitions in MDD

Directed transitions localized this restriction to specific routes (Figure 4A; Figure S14). During 0-back, MDD showed fewer CAP4-to-CAP2 transitions (β = −3.22 percentage points, q = 0.015) and greater CAP4 self-transition probability (β = 4.76 points, q = 0.011). CAP3-to-CAP1 transitions were reduced during 1-back (β = −3.52 points, q = 0.003), while CAP3 and CAP4 self-transitions increased during 2-back (β = 5.23 and 7.60 points; q = 0.038 and 0.041).

**Figure 4.**
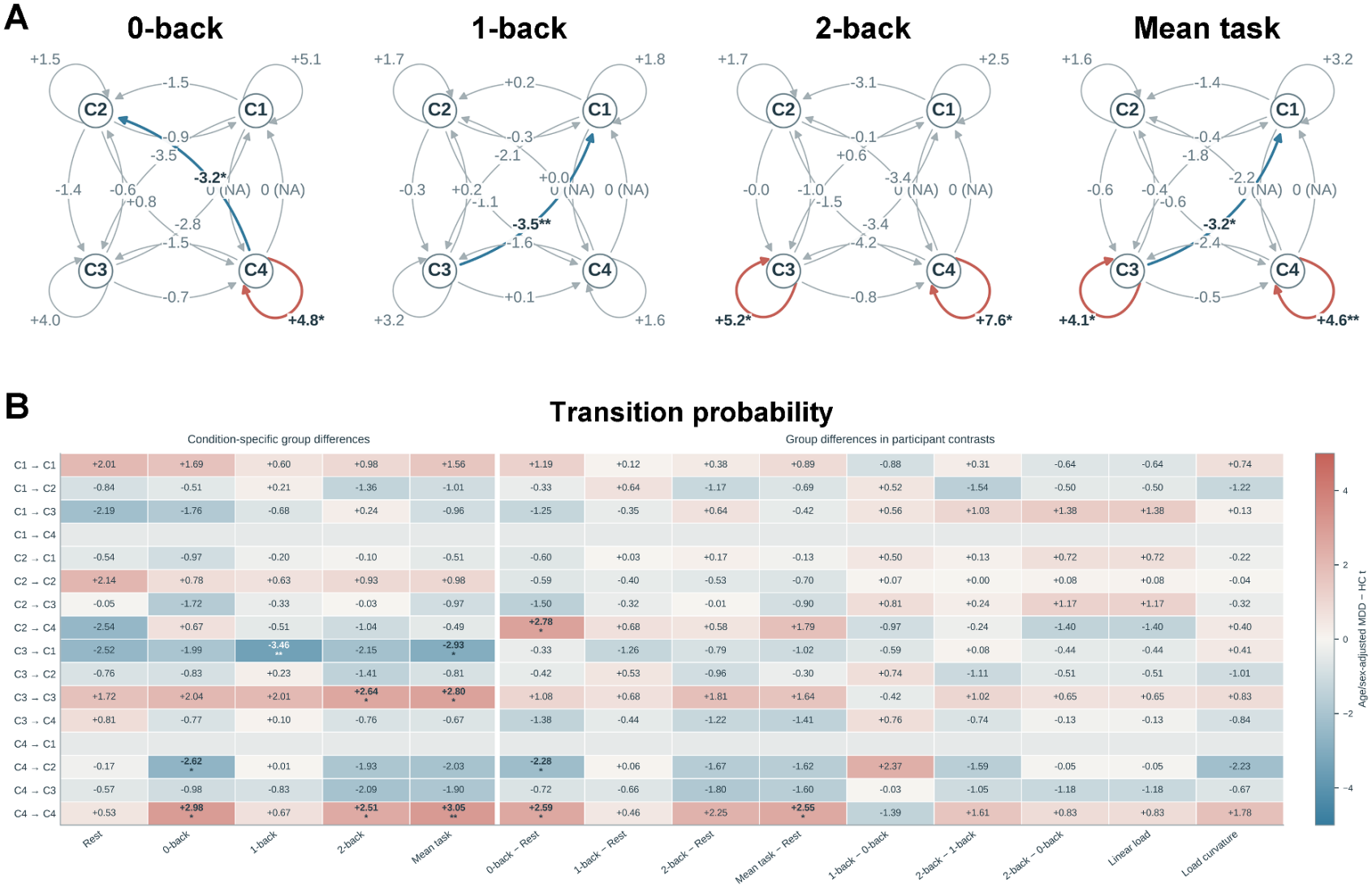
Directed transitions between joint HbO-HbR coactivation patterns across working-memory loads. (A) Adjusted MDD–HC differences in transition probabilities during 0-back, 1-back, 2-back and the mean task condition. Nodes denote CAPs and arrows indicate transition direction, including self-transitions. Edge labels report group coefficients in percentage points; coral and blue highlight significant increases and decreases, respectively, and grey edges denote nonsignificant tests. A label of 0 (NA) identifies a constant-zero path for which the group test was unavailable. (B) All 16 source–target pairs across resting state, task conditions, mean task and participant-level condition/load contrasts. Colors and cell values show age- and sex-adjusted HC3 t-statistics; grey cells indicate unavailable tests. Mean-task values were calculated within participants as the equal-weight mean across all three loads. Condition contrasts were formed within participants before group comparison. FDR correction was applied across eligible target states within each source-CAP, metric and context family, including self-transitions. *q < 0.05, **q < 0.01 and ***q < 0.001. HC, healthy controls; MDD, major depressive disorder; CAP, coactivation pattern.

The task-average estimates likewise showed reduced CAP3-to-CAP1 transitions and greater CAP3/CAP4 self-maintenance. Task–rest contrasts further identified more positive 0-back-minus-rest changes in CAP2-to-CAP4 transitions and more negative changes in the reverse direction in MDD (β = 3.07 and −3.14 percentage points; q = 0.026 and 0.037), accompanied by greater CAP4 self-maintenance (Figure 4B; **Table S6**). Complete condition contrasts and separate HbO/HbR findings are provided in **Supplementary Results SR4 and Figures S15a and S15b.**

### Altered task-locked recruitment and attenuated load-related CAP2 modulation in MDD

We next examined whether these transition differences were accompanied by altered recruitment within task blocks. Age- and sex-adjusted analyses of participant-demeaned trajectories identified group differences for CAP1 during 0-back and CAP2/CAP4 during 2-back under first-trial alignment (q = 0.042, 0.011 and 0.007). The CAP2/CAP4 differences persisted with block-trigger alignment (both q = 0.028), and the CAP2 difference remained in five-second bins (q = 0.046; Figure 5A; Figures S16a and S16b).

**Figure 5.**
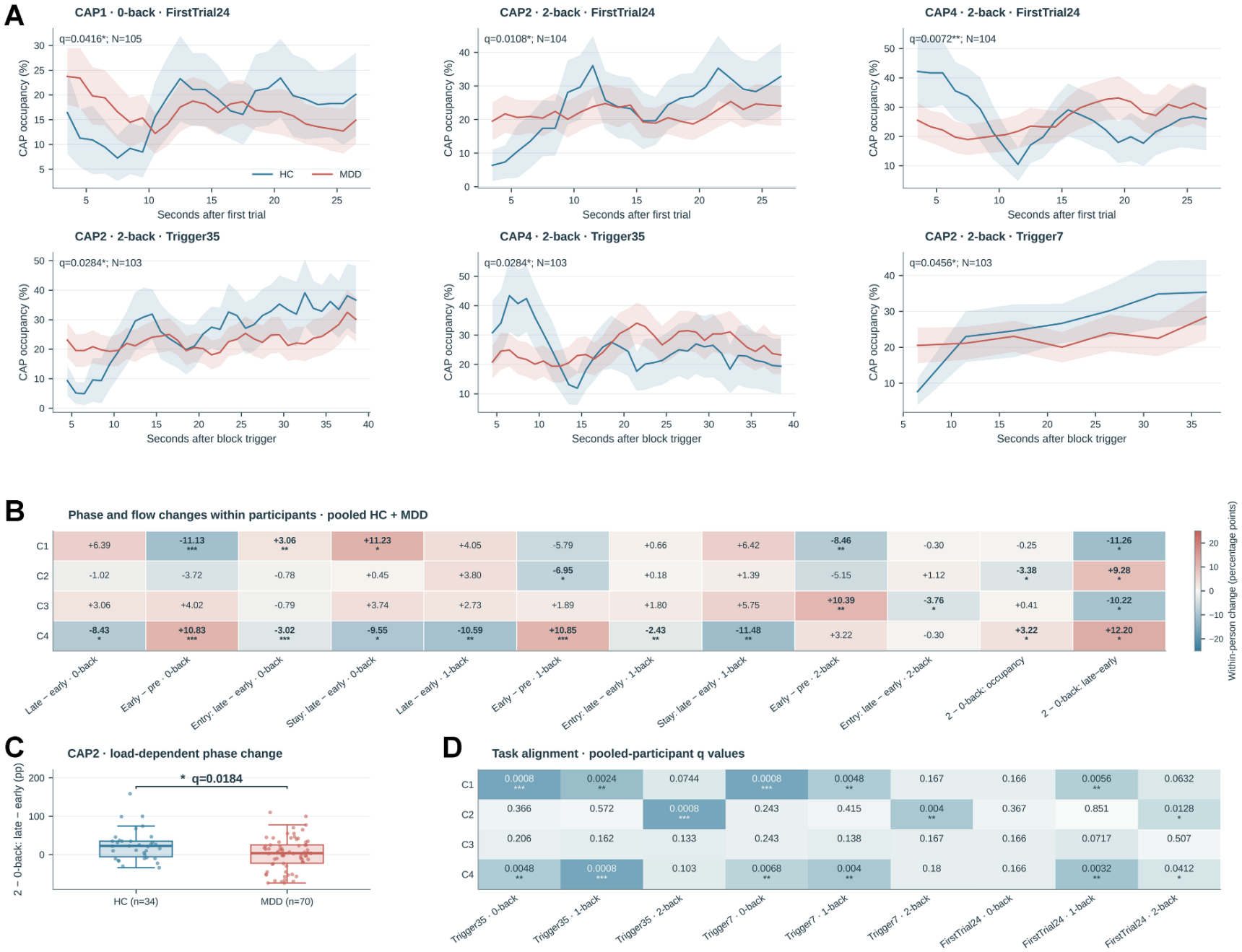
Task-locked recruitment and load-dependent phase changes of joint HbO-HbR coactivation patterns. (A) Six CAP occupancy trajectories with significant group differences in temporal shape. Lines and shaded bands show raw participant means and pointwise 95% CIs for healthy controls (HC; blue) and major depressive disorder (MDD; coral). FirstTrial24 covers 3–27 s after the first recorded trial; Trigger35 covers 4–39 s after the block trigger; Trigger7 summarizes the latter window in seven 5-s bins. Displayed q values test the complete participant-demeaned trajectory using age- and sex-adjusted residual-curve permutations, with FDR correction across four CAPs within each window and load. They do not identify significant individual bins. (B) Within-participant changes in occupancy, entry probability and maintenance probability, pooled across groups and expressed in percentage points. Pre, early and late intervals are −5–0, 4–14 and 29–39 s relative to the block trigger. Entry and maintenance are conditional on being outside or inside the CAP at the preceding sample, respectively. (C) CAP2 late-minus-early occupancy change at 2-back minus the corresponding change at 0-back (34 HC; 70 MDD). Boxes show medians and interquartile ranges, whiskers extend to 1.5 times that range, and dots represent individuals. The bracket reports the adjusted residual-permutation group test (q = 0.0184). (D) Temporal-alignment tests using circular shifts of participant state profiles. Cells display q values and color encodes −log10(q). Stars indicate *q < 0.05, **q < 0.01 and ***q < 0.001 within the respective test families. CAP, coactivation pattern; CI, confidence interval.

Within-participant analyses pooled across groups revealed distinct phase-dependent recruitment patterns (Figure 5B). CAP4 occupancy increased from the pretrigger interval to the early phase during 0-back and 1-back (Δ = 10.83 and 10.85 percentage points; both q < 0.001), then decreased toward the late phase, with lower entry and maintenance probabilities. During 2-back, early recruitment instead involved increased CAP3 occupancy (Δ = 10.39 points, q = 0.002) and reduced CAP1 occupancy (Δ = −8.46 points, q = 0.010).

For CAP2, the 2-back-minus-0-back change in late-minus-early occupancy was smaller in MDD (β = −23.79 percentage points; 95% CI, −40.61 to −6.97; q = 0.018; Figure 5C). Corresponding unadjusted mean contrasts were 24.67 points in HC and 1.81 in MDD. CAP2 also showed a group difference in load-related trajectory shape (q = 0.042; **Figure S16c; Table S7**).

Circular-shift tests supported task alignment of CAP2 during 2-back across all three temporal representations (q = 0.001–0.013; Figure 5D). Complete phase, alignment and separate-atlas findings are reported in **Supplementary Results SR5 and Figures S17a and S17b.** The joint group differences persisted in all five models for temporal and task measures (all q < 0.009) and in four of the five models for spatial measures (all q < 0.007). In the model that included psychotropic medication, the spatial group difference was no longer significant (q = 0.585, Supplementary Results SR**6** and **Table S8**).

### Temporal rigidity and weaker CAP2 recruitment accompany greater depression severity

Across patients and controls, eight temporal CAP measures jointly explained an additional 25.2% of the variance in overall depression severity and 25.6% in physiosomatic symptoms beyond age, sex, body mass index (BMI), metabolic syndrome (MetS) and smoking (n = 95 for each, both q < 0.001, Figure **6**A and Table S**9**). In separate adjusted models, greater depression severity was associated with longer CAP4 dwell time (β = 0.331), lower Lempel–Ziv complexity (β = −0.335), less frequent switching (β = −0.327) and fewer CAP2 entries (β = −0.345) during 2-back (n = 95–96, all q < 0.01, Figure **6**B–F and Table S**10**).

**Figure 6.**
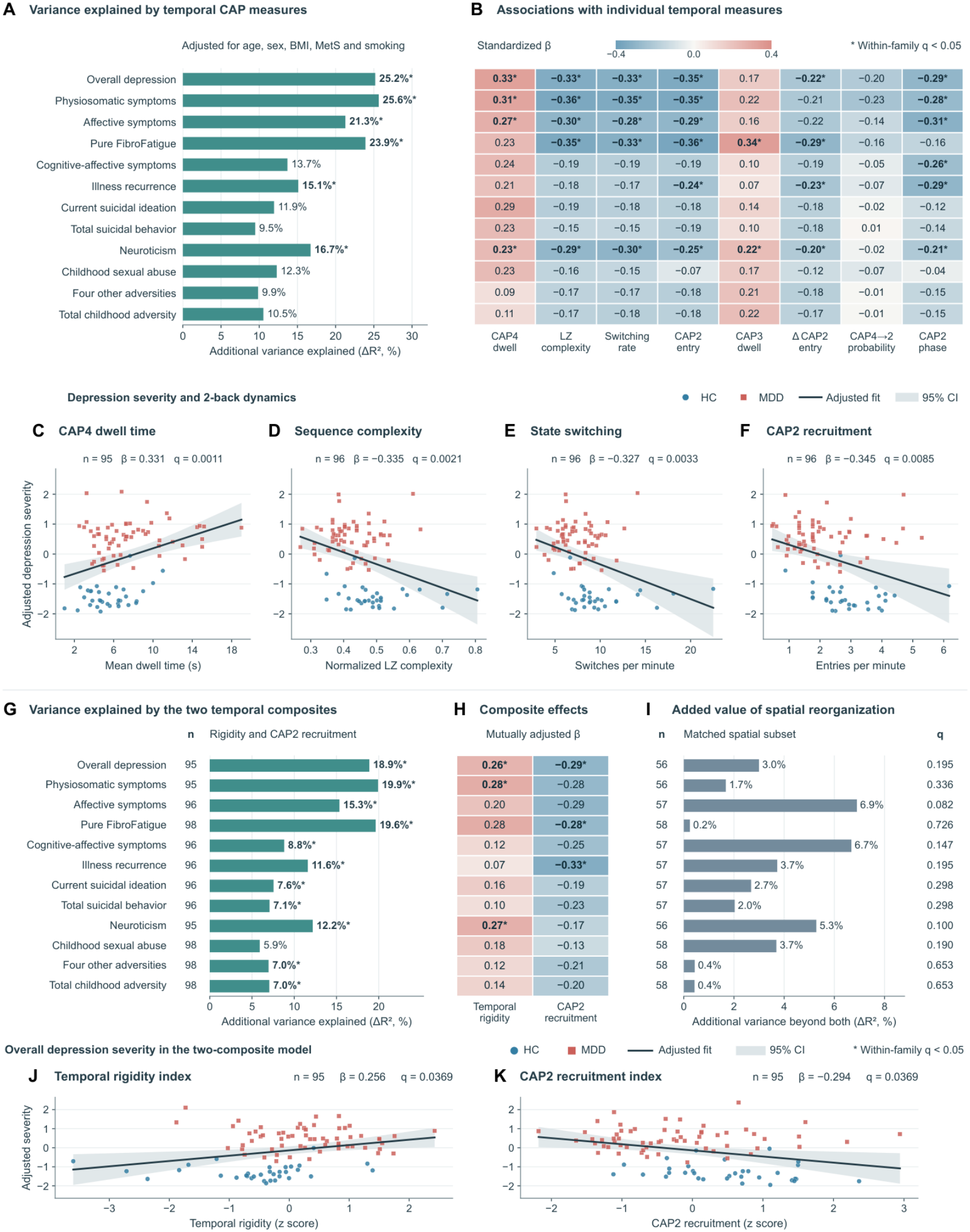
Individual and composite measures of cortical hemodynamic state dynamics in relation to clinical scores. (A) Additional variance (ΔR²) explained jointly by eight temporal coactivation pattern (CAP) measures. (B) Standardized coefficients (β) from separate models for each measure. Dwell times, normalized Lempel–Ziv (LZ) complexity, switching and CAP2 entry rates refer to 2-back. Δ CAP2 entry and CAP2 phase denote 2-back minus 0-back differences in entry rate and late-minus-early occupancy, respectively. CAP4→2 is the 0-back transition probability. (C–F) Adjusted associations of overall depression severity with four individual 2-back measures. (G, H) Joint ΔR² and mutually adjusted β for temporal rigidity and CAP2 recruitment. (I) Additional variance explained by spatial reorganization beyond the two temporal composites in the same participants with complete spatial data. The q values test the spatial term. (J, K) Associations with each composite holding the other at its mean. All models included age, sex, body mass index, metabolic syndrome and smoking. Blue circles and red squares distinguish controls and patients with MDD, respectively. Lines show fitted means with pointwise 95% confidence intervals based on HC3 standard errors. Each point is the adjusted mean at the observed predictor value plus the participant’s residual. Asterisks denote within-family q < 0.05, with separate correction for joint and coefficient tests.

We summarized dwell times, switching and sequence complexity as temporal rigidity and combined CAP2 entry, occupancy and load-related modulation into a recruitment index. Together, these indices increased the variance explained in overall depression severity from 5.35% to 24.24% (ΔR² = 0.1889, q < 0.001). Greater rigidity (β = 0.256, 95% CI 0.068 to 0.444) and weaker recruitment (β = −0.294, 95% CI −0.519 to −0.069) each contributed after accounting for the other (both q = 0.037, Figure **6**G, H, J and K). The two indices also explained an additional 19.9% of variance in physiosomatic symptoms and 15.3% in affective symptoms (Figure S**18** and Tables S**11** and S**12**).

Among participants with complete spatial data, adding spatial reorganization to the two temporal indices explained a further 3.0% of the variance in overall depression severity (n = 56, q = 0.195, Figure **6**I and Table S**13**). The two-index model yielded higher mean cross-validated R² than the eight-measure model for all 12 outcomes. For overall depression severity, mean cross-validated R² rose from −0.009 to 0.068. The sensitivity analysis adjusting for diagnosis is reported in Supplementary Results SR**7** and Table S**12**.

Within the MDD group, higher current suicidal ideation scores correlated with lower resting CAP3 oxygenated hemoglobin amplitude in the right postcentral gyrus (n = 53, Spearman ρ = −0.560, q < 0.001). Higher cognitive-affective depression scores correlated with greater resting transition asymmetry (n = 64, ρ = 0.347, q = 0.029). The six illustrated associations met the within-family threshold for both Spearman and Pearson correlations (Figure S**19** and Table S**14**). Separate-atlas correlations are shown in Figure S**20**.

In the matched sample of 100 participants, adding childhood adversity to joint CAP features, sex, BMI and MetS improved case–control discrimination (Supplementary Results SR**8**, Figures S**21**, S**22**, S**23** and S**24**, and Table S**15**).

## Discussion

Across patients and controls, greater depression severity was associated with both more persistent cortical hemodynamic states and weaker recruitment of CAP2 as working memory demands increased. These two aspects of temporal organization jointly accounted for nearly one-fifth of the variance in overall depression severity beyond demographic and metabolic factors and smoking. Integrating HbO and HbR revealed four reproducible states in which greater spatial reconfiguration between conditions coexisted with reduced flexibility within conditions. This distinction connects the dimensional symptom findings to the group differences in state dynamics.

### Representational value of joint HbO-HbR states

Joint HbO-HbR analysis captures complementary aspects of cortical hemodynamic organization. The substantial HbR information retained after conditioning on HbO, together with improved task-load decoding from co-occurrence features, supports the value of considering both signals. Previous optical imaging identified similar time-averaged networks from HbO and HbR but distinct CAP topographies and dynamics [19]. Simultaneous fNIRS-fMRI measurements further show that HbO maintains a stable relationship with blood flow and oxygen metabolism, whereas the corresponding HbR relationships strengthen at higher flow-metabolism coupling [20]. Joint estimation allows these complementary contributions to inform a common representation of state dynamics.

Within this representation, the broad opposing profiles of CAP1/CAP4 coexisted with more heterogeneous CAP2/CAP3 patterns. Their reproducibility across independent training subsets, together with sensitivity analyses across quality thresholds, supports their use as a common basis for comparing conditions. This organization accords with fMRI evidence for reproducible CAPs whose temporal properties covary with cognition and emotion regulation, and corresponding coactivation states whose recruitment changes between rest and movement [21,22]. Our four CAPs thus represent recurring hemodynamic configurations with context-dependent temporal expression.

The same cognitive domain ranked first for each CAP and chromophore in both the full cohort and the subsample (Figure S3c and Table S3). CAP2’s positive correspondence with vision and CAP4’s correspondence with decision making, alongside inverse language-related associations for CAP1/CAP4, distinguish amplitude distributions across functionally annotated territories. They provide a tentative functional context for N-back performance, which involves visual processing, memory maintenance and response selection. Shared dynamic states predict performance across cognitive tasks, while CAP recruitment has also been linked to anhedonia in MDD [2,23]. The annotations therefore generate hypotheses about the functional context of reduced CAP2 modulation and greater CAP4 persistence rather than demonstrating the cognitive roles of these states.

### Greater spatial reconfiguration and constrained temporal dynamics in MDD

Building on this characterization, the spatial and temporal findings describe complementary aspects of altered state organization. Spatial reconfiguration captures changes in regional expression between conditions, whereas switching and persistence describe temporal deployment within a condition. A state can therefore change substantially across cognitive contexts while remaining more persistent once recruited. This distinction explains how greater spatial reconfiguration can coexist with reduced temporal flexibility.

The spatial changes suggest altered adjustment of cortical hemodynamic patterns from rest to task and across working-memory loads. Their localization to the superior, middle, and inferior frontal regions and postcentral cortex is consistent with reduced rest–task correspondence in MDD, including in the left prefrontal cortex [6], and with a meta-analysis of N-back fMRI studies that found blunted frontal activity in mood disorders and schizophrenia [24]. Recent work also distinguishes regional connectivity changes from recruitment of broader connectivity states, showing that both contribute to cognitive and clinical variation [25]. Our results extend this perspective to joint hemodynamic states, linking spatial adjustment with the organization of state sequences.

The temporal findings indicate an altered balance between maintaining and recruiting states. Reduced complexity, switching, and entry rates accompanied greater CAP3/CAP4 persistence under high cognitive load. Greater persistence has also been reported for a default-mode-dominated CAP in unmedicated first-episode MDD and, with a hidden-state model, for an anterior default-mode-dominated state during N-back performance, where greater expression of that state was related to slower responses [26,27]. These observations are consistent with the interpretation that selective persistence may reflect less flexible adjustment of ongoing processing to task demands.

Directed-transition analyses localized these differences to specific routes. Reduced CAP4-to-CAP2 transitions were accompanied by greater CAP4 self-maintenance, while CAP3-to-CAP1 transitions and resting first-passage latencies identified additional changes in state accessibility. Similar links between visual-attentional/limbic-default mode transitions and depression severity support the clinical relevance of specific routes [23]. Fewer CAP4-to-CAP2 transitions link greater CAP4 persistence to reduced recruitment of the visually associated CAP2.

### Attenuated task-related modulation of CAP2 during working memory

The task-locked findings show how altered recruitment unfolds within those blocks. CAP2 occupancy was aligned with 2-back timing, yet its early-to-late occupancy contrast differentiated high from low load less strongly in MDD. Increasing memory demands therefore elicited less redistribution of CAP2 engagement across the block. An N-back MEG study identified transient networks with distinct encoding, maintenance and retrieval profiles, showing why the timing of recruitment matters for working memory [28]. Our result concerns adjustment over a longer, block-level timescale: allocating state engagement across sustained task performance.

CAP2’s visual correspondence provides a functional context for this reduced modulation. N-back performance requires coordinating processing of incoming letters with the maintenance and updating of previously presented items. Human MEG evidence links occipital and frontoparietal bursts to sensory filtering, preparation for encoding and the transition to retention [29]. In MDD, EEG findings show attenuated load-related frontal N2 modulation during encoding and poorer performance at high load [30]. The attenuated CAP2 response suggests that recruitment of this visually associated state varies less with increasing memory load in MDD.

The entry and transition findings connect this task adjustment to broader state dynamics. Fewer CAP2 entries during 2-back and a greater load-related decrease in entry rate indicate less frequent recruitment under high load (Figure 3). Reduced CAP4-to-CAP2 transitions at 0-back identify an additional alteration in access to this state (Figure 4). Together, these findings link altered transition routes to less frequent CAP2 recruitment and weaker within-block modulation.

### Temporal flexibility and variation in clinical scores

The two temporal indices capture different aspects of state regulation. A participant can remain in a state for longer or enter a particular state less often. Both tendencies were associated with higher depression severity when modeled together. The association with CAP2 recruitment therefore extends beyond a general tendency to switch less frequently. This distinction complements evidence that resting and task-related circuit profiles capture variation in symptoms and cognitive performance across depression and anxiety [5].

The two indices also accounted for variation in physiosomatic and affective symptoms, consistent with earlier work linking distinct patterns of brain dynamics to somatic symptoms and suicidality in mood disorders [17]. The two-index model performed better in held-out participants, although the eight-measure model explained more variance in the fitted sample. The two indices tracked symptom severity across the cohort, with differences between patients and controls accounting for much of the association.

The within-MDD correlations provided complementary anatomical detail. Current suicidal ideation was associated with lower resting CAP3 HbO amplitude in the right postcentral gyrus, whereas cognitive-affective symptom severity was associated with greater asymmetry of resting transitions. These findings connect local somatosensory state expression and the direction of state changes to distinct symptom dimensions. Previous work has likewise implicated somatomotor and visual dynamics in suicidal ideation [31].

Childhood adversity correlated with load-dependent CAP3 HbR expression at another right postcentral channel. The two channels localized to the same gyrus but captured different signals and conditions. This regional overlap provides a link to work in CAN-BIND showing that childhood maltreatment and neural characteristics jointly distinguish illness courses and treatment outcomes [32].

Earlier fMRI studies identified altered resting CAP dynamics in depression [16] and linked brain network dynamics to symptom profiles across diagnoses [4]. Our findings extend this work by relating depressive symptom severity to both state persistence and the recruitment of a specific state during working memory.

### Limitations

The single-center, cross-sectional design limits inference about changes over the illness course. Despite motion correction and channel quality control, the absence of short-separation channels leaves potential contributions from systemic and extracerebral hemodynamics [33]. In addition, N-back conditions were presented in ascending load order, so load-related effects may include contributions from practice or fatigue; counterbalanced designs would help separate these influences. Medication is a further constraint. Psychotropic medication use was recorded in 53 of 71 patients and none of the 34 healthy controls. Medication and diagnosis were therefore strongly confounded, and the spatial group difference was not significant after medication adjustment. One longitudinal fNIRS study of initially medication-naive patients found no change in task-evoked HbO after antidepressant treatment [34], but that result concerns activation amplitude and does not exclude effects of antidepressants, benzodiazepines or antipsychotics on CAP dynamics.

Clinical models used CAP measures identified in the same cohort. Cross-validation assessed the fitted regressions with a common atlas and feature set. The within-MDD correlations met the family-specific threshold but did not survive correction across the full correlation screen. Cognitive annotations describe spatial correspondence with meta-analytic maps. Behavioral performance data were unavailable to test whether CAP2 recruitment tracked task accuracy.

## Conclusion

Joint HbO–HbR analysis identified four reproducible cortical states across rest and working memory demands. MDD was characterized by reduced sequence complexity, fewer switches and prolonged persistence of selected states. Spatial reconfiguration across conditions was also greater. Greater temporal rigidity and weaker CAP2 recruitment were each associated with higher depression severity across the cohort. Together with the larger spatial changes between conditions in MDD, these findings distinguish how cortical activity reorganizes across contexts from how readily states change within a given context.

## Methods

### Participants and clinical assessment

Participants were recruited from Sichuan Provincial People’s Hospital, Chengdu, China. Inpatients with MDD were diagnosed by a senior psychiatrist using DSM-5 criteria and structured interviews; healthy controls (HCs) were recruited from the community and hospital staff. Patients scored above 18 on the 21-item Hamilton Depression Rating Scale at admission. Participants were right-handed, aged 18–65 years and had at least six years of education. Paired resting-state and N-back data were available for 105 analysis units (71 MDD and 34 HC, Table S**1**). The hospital ethics committee approved the study [Ethics (Research) 2024–203], and participants or their legal representatives provided written informed consent. The recruitment and eligibility criteria for the parent cohort are described in a preprint [35]. We selected a subset of participants who met the analytical inclusion criteria for this study.

Twelve clinical measures covered illness recurrence, depressive and somatic symptoms, suicidality, neuroticism and childhood adversity. Supplied score transformations were retained, and each analysis used participants with the required clinical and imaging values. Detailed eligibility criteria, cohort accounting, instruments and score definitions are provided in **Supplementary Methods SM1**.

### Experimental protocol and fNIRS acquisition

A 10-min resting recording preceded a letter N-back task presented in ascending load order (0-, 1- and 2-back). Each condition comprised four planned blocks of 15 trials, with 30-s active periods and 30-s rest intervals. Synchronized markers recorded block and trial timing. An 89-channel continuous-wave system (BS-2000; 690/830 nm) sampled cortical signals at 100 Hz and then downsampled them to 10 Hz. The montage covered frontal, parietal, temporal and temporoparietal regions and contained no short-separation channels. Acquisition, registration and task details are provided in **Supplementary Methods SM2**.

### fNIRS data preprocessing and quality control

Homer2 and custom routines converted intensity to optical density, screened channel quality and corrected motion using spline interpolation and wavelet filtering [36]. Signals were filtered at 0.008–0.2 Hz and converted to HbO/HbR concentration changes using the modified Beer–Lambert law. Residual artifacts were censored, and eligible channel signals were standardized within recordings and resampled to 1 Hz. The spatial global signal was retained. Thresholds and sensitivity procedures are detailed in **Supplementary Methods SM3**.

### Identification of coactivation patterns

CAPs were estimated from pooled resting frames and task frames 4–39 s after block triggers [14,18]. The primary representation concatenated signed, synchronized HbO and HbR signals from 85 usable physical channels, yielding 170 coordinates. Clustering used observed coordinates for distance calculations and centroid updates. A four-state solution was selected from the joint-atlas elbow criterion; alternative model orders, participant-split stability (adjusted Rand index [37]), and separately fitted HbO and HbR atlases were evaluated as described in **Supplementary Methods SM4**.

### Complementary HbR information

We quantified HbR state entropy, HbO-HbR mutual information and conditional HbR entropy from synchronized assignments to the separate atlases. Incremental task information was evaluated by adding HbO-HbR co-occurrence features to HbO occupancy in nested participant-level classification, reconstructing both atlases within training partitions. Improvement was measured by the reduction in held-out logarithmic loss, with participant-bootstrap confidence intervals (**Supplementary Methods SM5**).

### Spatial expression and temporal organization of CAPs

Spatial analyses measured frame- and participant-map correspondence to CAP centroids and reconfiguration between conditions. Temporal analyses quantified occupancy, dwell time, entry and switching rates, directed transitions, sequence complexity (normalized Lempel–Ziv [38]) and first-passage latency. These measures distinguished spatial changes between conditions from state deployment within conditions. Sequences were interrupted at censored samples and recording or block boundaries. Within-participant task–rest and load contrasts were calculated before group comparisons; mean-task values equally weighted the three loads. Metric definitions and channel-level analyses are provided in **Supplementary Methods SM6**.

### Task-locked CAP recruitment

CAP occupancy trajectories were aligned to block triggers or the first recorded trial. Group differences in participant-demeaned trajectories were tested using 4,999 age- and sex-adjusted residual-curve permutations. Circular shifts assessed alignment with task timing. Phase analyses compared early (4–14 s) and late (29–39 s) occupancy, entry and maintenance probabilities, including the 2-back-minus-0-back change in late-minus-early occupancy. Timing criteria and test procedures are detailed in **Supplementary Methods SM7**.

### Cognitive annotation of CAP spatial patterns

Cognitive annotation used Neurosynth association maps, grouping 59 terms into 11 domains [39,40]. Spatial Spearman correlations related absolute HbO and HbR CAP amplitudes to domain maps across 70 measured Schaefer parcels. Significance was assessed using 10,000 hemisphere-preserving rotations and within-CAP false discovery rate (FDR) correction across domains and both readouts (**Supplementary Methods SM8**).

### Multiple regression of clinical scores on CAP measures

We modeled each of the 12 scores separately across all participants with complete data for that model. The baseline included age, sex, BMI, MetS and smoking. We tested eight temporal measures and three spatial measures in separate blocks and estimated individual associations in single-feature models. To summarize related features, we averaged equally weighted, directionally aligned z scores for temporal rigidity, CAP2 recruitment and spatial reorganization. We evaluated the two temporal indices jointly and assessed the additional contribution of spatial reorganization in a matched subset.

We quantified additional explained variance as the difference in R² from the corresponding baseline model and used HC3 robust Wald tests. We controlled the false discovery rate within each of five clinical families, separately for model and coefficient tests. We assessed stability using 19,999 wild bootstrap samples and mean held-out R² over 20 repeats of fivefold cross-validation. Sensitivity models included diagnosis in both the baseline and full regressions (Supplementary Methods SM**9**).

### Statistics and Reproducibility

As a secondary analysis, we used partial least squares discriminant analysis [41] to assess case–control discrimination and the additional contribution of childhood adversity (Supplementary Methods SM**10**).

Group differences were estimated using age- and sex-adjusted linear models with heteroskedasticity-consistent HC3 standard errors and two-sided tests [42]. Positive coefficients indicate higher values in MDD. Benjamini-Hochberg FDR correction was used with q < 0.05 within the corresponding analysis families [43]. Endpoint-specific sample sizes and complete correction families are described in Supplementary **Methods SM11**. We tested 11 CAP measures in multivariate models that retained age and sex and added body mass index, metabolic syndrome, psychotropic medication use, education or smoking one at a time. We treated the paired analysis units as independent observations. Reproducibility was assessed in held-out participants and by repeating clustering and cognitive annotation in a random 80% subsample (**Supplementary Methods SM4**).

## Data availability

Supplementary Data 1 contains the numerical data underlying the graphs and charts in Figures 1–6. The de-identified participant-level clinical and fNIRS data underlying this study are available from the corresponding authors, Michael Maes or Xia Deng, on reasonable request.

## Code availability

The custom scripts used for fNIRS preprocessing, coactivation pattern analysis and statistical analysis are available from the corresponding authors on reasonable request.

## Acknowledgements

This research received no funding.

## Author contributions

H.W. performed all analyses, prepared the figures and wrote the original manuscript. M.N. developed the recruitment criteria and recruited the participants. Y.L. acquired the data. M.M. supervised the study throughout and led manuscript revision. B.B.B. and B.K.-B. revised the manuscript. X.D. supervised the study and revised the manuscript. Y.S., Y.X., E.A., H.Z., J.X., C.Y., A.F.A. and Y.Z. contributed to the interpretation of the results and reviewed the manuscript.

