## Supplementary Information for "Greater spatial reconfiguration and reduced temporal flexibility in major depression measured with functional near-infrared spectroscopy"


#### Supplementary Methods

##### SM1. Participants and clinical assessment

Participants were recruited from the Psychosomatic Medicine Center of Sichuan Provincial People’s Hospital, Chengdu, China. Patients were inpatients diagnosed with major depressive disorder (MDD) by a senior psychiatrist through structured clinical interviews according to the Diagnostic and Statistical Manual of Mental Disorders, Fifth Edition (DSM-5) [1]. Eligibility for the MDD group required a score above 18 on the 21-item Hamilton Depression Rating Scale. Current and lifetime psychiatric disorders were assessed using the Mini-International Neuropsychiatric Interview [2]. Eligibility criteria were age 18–65 years, at least six years of formal education, no clinically significant structural brain abnormalities on magnetic resonance imaging, and right-handedness assessed using the Edinburgh Handedness Inventory [3]. We recruited healthy controls (HCs) from hospital staff and community volunteers, including relatives and acquaintances of staff. Controls in the parent cohort were group-matched to patients by age, sex, years of education and body mass index [4]. They had no lifetime history of psychiatric disorders and no family history of MDD, bipolar disorder, substance use disorders, or suicide.

Exclusion criteria comprised other major psychiatric or neurodevelopmental disorders; neurological disease or a history of traumatic brain injury; severe cardiovascular, hepatic, renal, or endocrine disease; severe systemic, autoimmune, inflammatory, or malignant disease or a recent severe infection; pregnancy or lactation; alcohol or non-medical substance abuse or dependence, except nicotine dependence; and severe cognitive impairment, contraindications to fNIRS, or inability to complete the experimental tasks. Additional exclusion criteria included surgery or antibiotic use within the preceding three months and current corticosteroid or other immunosuppressive treatment. We obtained written informed consent from all participants or their legal representatives. The Ethics Committee of Sichuan Provincial People’s Hospital approved the study [Ethics (Research) 2024–203].

Eighteen resting-state recordings (14 MDD and four HC) lacked a matching N-back recording and were excluded from the paired analysis. Eligibility for participant-level CAP analyses required at least 30 valid, CAP-assigned samples on the 1-Hz analysis grid for rest and each N-back condition after channel and time-point quality control. Sample sizes for clinical analyses additionally depended on the availability of the required clinical variables and CAP measures. We summarized all eligible recordings by the analysis identifier assigned in the clinical crosswalk. The paired sample comprised 105 analysis units (71 MDD and 34 HC; **Table S1**). Main Table 1 summarizes the demographic and clinical characteristics of this analysis sample.

We collected demographic information, medical and psychiatric history, and family psychiatric history through structured interviews. Clinical assessments were administered or supervised by the same senior psychiatrist on the day of fNIRS acquisition. Clinician-rated depressive and anxiety symptoms were assessed using the 21-item Hamilton Depression Rating Scale and the Hamilton Anxiety Rating Scale, respectively [5,6]. Self-reported depressive symptoms and state anxiety were assessed using the Beck Depression Inventory–II (BDI-II) and the State subscale of the State-Trait Anxiety Inventory [7,8]. Somatic and fatigue-related symptoms were assessed using the Somatic Symptom Scale-8 and the 12-item FibroFatigue Scale [9,10].

Current and lifetime suicidal ideation and suicide attempts were assessed using the Columbia–Suicide Severity Rating Scale [11]. Neuroticism was assessed using the Negative Emotionality domain of the Chinese Big Five Inventory–2 [12,13]. The Childhood Trauma Questionnaire–Short Form provided scores for sexual abuse, the other four childhood adversity domains, and total childhood adversity [14].

The CAP analyses examined 12 clinical variables: recurrence of illness, overall severity of depression, psychosomatic symptoms, affective symptoms, the standardized pure FibroFatigue score, cognitive-affective depressive symptoms, current suicidal ideation, total suicidal behavior, neuroticism, childhood sexual abuse, the composite of four other childhood adversity domains, and total childhood adversity. Recurrence of illness incorporated standardized measures of lifetime depressive episodes, suicidal ideation, and suicide attempts. The pure FibroFatigue score summed the standardized scores for FibroFatigue items 1–3 and 9–12. The cognitive-affective depression score (Pure BDI) summed BDI-II items 1–10, 12–15 and 20 [15]. Current suicidal ideation referred to the preceding month. The supplied clinical scores and their existing transformations were retained. Each feature–scale analysis used the participants with both measures available.

Clinical scores were linked to participants by study identifier and retained their original transformations and any upstream imputation. We performed no further imputation. We obtained body mass index ($kg/m^2$), metabolic syndrome status, medication use, years of education and smoking status from the linked clinical records. Medication use indicated recorded use of an antidepressant, benzodiazepine, mood stabilizer or antipsychotic; participants could receive more than one class. The baseline comparisons in main Table 1 used two-sided Welch t tests for continuous measures and two-sided Fisher exact tests for categorical measures, with unadjusted descriptive P values.

#### SM2. Experimental protocol and fNIRS acquisition

The protocol began with a 10-min resting-state recording, followed by a letter N-back task comprising 0-back, 1-back, and 2-back conditions. Participants were instructed to remain relaxed and minimize head and facial movements during recording. The task conditions were presented in ascending order of memory load. The planned design included four blocks per condition, yielding 12 blocks in total. Each block contained 15 trials. A letter was presented for 0.5 s, followed by a 1.5-s blank screen, resulting in a nominal active period of 30 s per block. Each block was followed by a 30-s rest interval. Participants responded to target stimuli by pressing a button. Task and trial events were recorded as synchronized markers in the fNIRS recordings and were used to identify the timing and memory load of each block. The temporal windows used to extract task-related CAP measures are described in Supplementary Methods SM**7**.

Cortical hemodynamic signals were acquired in a sound-attenuated room using an 89-channel continuous-wave fNIRS system (BS-2000; Wuhan Zilian Hongkang Co., Ltd., China). The montage comprised 27 dual-wavelength light sources operating at 690 and 830 nm and 25 detectors, covering frontal, parietal, temporal, and temporoparietal cortical regions. Source–detector separations were at least 30 mm, and the montage contained no short-separation channels. We acquired optical intensity signals at 100 Hz and downsampled them to 10 Hz before continuous preprocessing. The 1-Hz grid used for CAP analysis was generated subsequently.

The optode array was positioned symmetrically according to the international 10–20 system, with source S2 aligned to Fpz. A three-dimensional electromagnetic digitizer (NirMap; Wuhan Zilian Hongkang Co., Ltd., China) was used to record cranial landmarks and optode positions. Channel coordinates were probabilistically registered to Montreal Neurological Institute space using the NIRS-SPM spatial registration framework [16,17]. Both oxygenated and deoxygenated hemoglobin signals were used for CAP analyses. Following optical quality control, 85 physical channels contributed valid observations across the cohort, corresponding to 170 signal dimensions in the joint HbO-HbR representation.

#### SM3. Preprocessing and signal quality

Continuous fNIRS recordings were processed using Homer2 and custom MATLAB and Python routines [18]. Data previously downsampled to 10 Hz were converted from light intensity to optical density. Channel quality was assessed using intensity, signal-to-noise ratio and cardiac pulsatility criteria. Motion artifacts were corrected using spline interpolation followed by wavelet filtering, with residual artifacts reassessed after correction. These procedures were informed by established evaluations of motion correction in fNIRS [19,20].

Optical-density signals were band-pass filtered at 0.008-0.2 Hz. Additional contaminated intervals were identified from the global variance of temporal differences calculated separately before and after motion correction. Oxygenated hemoglobin (HbO) and deoxygenated hemoglobin (HbR) concentration changes were obtained using the modified Beer–Lambert law, with a partial pathlength factor of 6 at both wavelengths. Each channel and chromophore was standardized within its recording using the mean and standard deviation of eligible samples and resampled onto a 1-Hz analysis grid. Samples whose interpolation endpoints failed quality control were excluded. The primary analysis retained the spatial global signal. Short-separation regression was unavailable because the montage contained no short-separation channels.

Channels were initially screened using an intensity range of ($10^4$–$10^7$), a signal-to-noise threshold of 2 and a source–detector distance range of 0–45 mm. Cardiac pulsatility was assessed from optical-density spectra estimated using 60-s Hann windows with 50% overlap. Candidate peaks were identified between 0.8 and 1.6 Hz. Peak prominence was measured relative to the median spectral background between 0.55 and 1.95 Hz, excluding frequencies within ±0.12 Hz of the candidate peak. A channel passed the primary pulsatility criterion when a common candidate peak exceeded the background by at least 3 dB at both wavelengths.

Motion detection used a 0.5-s window, a 1-s mask extension, a standard-deviation threshold of 20 and an amplitude threshold of 0.5. Spline correction used $p = 0.99$, followed by wavelet correction with an interquartile-range multiplier of 1.5. Motion was reassessed after correction. Global variance of temporal differences was calculated as the root-mean-square optical-density change across retained wavelength–channel measurements. Values exceeding three times the recording mean were censored with a ±5-s extension. This procedure was applied to both uncorrected and motion-corrected band-pass-filtered signals. The primary inclusion mask combined manual exclusions, post-correction motion detection and both global-variance masks.

Channels additionally required nonzero variance and more than 99% finite concentration values in both chromophores. Unavailable coordinates remained missing. Pulsatility-threshold sensitivity analyses used 0- and 6-dB thresholds and reassigned eligible frames to the primary centroids, requiring at least 10 observed physical channels. Agreement and adjusted Rand indices were evaluated on frames common to the primary and sensitivity analyses. Quality-control group comparisons used participant-level summaries, age and sex adjustment, and 4,999 residual permutations.

#### SM4. CAP estimation, model order and stability

We identified coactivation patterns (CAPs) by clustering instantaneous multichannel activity, extending the framewise approach used in functional MRI and optical hemodynamic imaging [21,22]. Eligible resting-state frames and task frames obtained 4-39 s after each block trigger were pooled across participants.

The primary representation concatenated synchronized HbO and HbR values from corresponding channels while preserving each chromophore’s original sign. Eightyfive physical channels contributed usable observations across the sample, yielding 170 joint coordinates. Separate HbO and HbR representations used the same framework. Recording-specific unavailable coordinates were omitted from distance calculations and centroid updates.

For frame $t$, let $O_t$ denote the set of observed coordinates, $x_{tj}$ the standardized signal and $\mu_{kj}$ the centroid of state $k$. Clustering minimized

$$J = \sum_{t} \sum_{j \in O_t} \left( x_{tj} - \mu_{z_t j} \right)^2,$$

where $z_t$ denotes the assigned state. Each frame was assigned to the centroid minimizing its observed-coordinate squared error. Centroid coordinates were updated using only frames with an observed value at that coordinate. Initial centers were estimated from up to 4,700 randomly selected frames; channel-median substitution was used only for initialization. Final assignments and centroid updates used the observed-coordinate objective.

Three initializations were evaluated for each $K > 1$, with iterations continuing until assignments stabilized. CAPs were ordered by mean HbO amplitude in the joint representation and by mean amplitude in each single-chromophore representation.

The solution with the lowest observed-coordinate objective value was retained across the three initializations.

Candidate solutions were fitted for K = 1–15. The common four-state solution was selected from the elbow of the joint HbO–HbR within-cluster sum-of-squares curve over K = 1–12, defined by the maximum normalized separation from the chord connecting its endpoints. Silhouette, Calinski–Harabasz and Davies–Bouldin indices were evaluated separately. Subsequent analyses used the joint atlas as the primary representation; numerical CAP labels were specific to each atlas.

The elbow criterion was examined across ranges of 1–8, 1–10, 1–12, 1–15, 2–10, 2–12 and 2–15 states. An additional analysis gave equal weight to each participant and condition when summarizing reconstruction error. One thousand participant bootstrap samples assessed elbow variability conditional on the fitted centroids; clustering was not refitted in these bootstrap samples.

Atlas stability was assessed using repeated participant splits. Two nonoverlapping training subsets were used to fit separate atlases, which were then applied to a shared held-out subset. Agreement between held-out assignments was quantified using the adjusted Rand index. Spatial correspondence between training atlases was evaluated after optimal one-to-one centroid matching. The common $K = 4$ used for separate HbO and HbR analyses maintained comparable model complexity without imposing cross-atlas state correspondence.

In a single sensitivity analysis, we randomly sampled 80% of participants without replacement within each diagnostic group (57 with MDD and 27 controls; seed 20261130). Using all 80,821 eligible frames, we refitted the joint atlas for K = 1–15 and selected K using the original elbow criterion over K = 1–12. We matched subset and full-cohort centroids one to one by maximizing their total spatial correlation, repeated the cognitive annotation described in SM**8** and compared the 11-domain profiles for each CAP and chromophore using Spearman correlations.

#### SM5. Complementary hemoglobin information

To quantify the information contributed by HbR, we examined both state dependence and incremental discrimination of task conditions. This distinction was motivated by evidence that HbO and HbR can exhibit different time-resolved coactivation structures [23]. For each participant and condition, synchronized labels from the separate HbO and HbR atlases formed a $4 \times 4$ co-occurrence table. We calculated HbR-state entropy, mutual information between the two label sequences and conditional HbR entropy given HbO. Conditional entropy quantified the remaining uncertainty in HbR states after observing the HbO state. Estimates were averaged equally across the four conditions and then across participants. The residual-information fraction was defined as the ratio of mean conditional HbR entropy to mean HbR entropy [24].

Incremental task information compared multinomial ridge classifiers using HbO occupancy alone or supplemented with HbO–HbR co-occurrence features. Information gain was the reduction in held-out logarithmic loss, measured in bits.

For incremental task-information analysis, blocks required at least 18 of the 35 primary samples, and participants required eligible blocks at all three loads. HbO occupancy was represented by three orthonormal contrasts. The extended model retained these features and added 12 contrasts describing HbR-state occupancy within the four HbO states. Five outer participant folds and three inner participant folds were used. Separate HbO and HbR atlases were refitted in every inner and outer training partition; predictor scaling and ridge-penalty selection also used training data only. The penalty parameter was selected from 0.001, 0.01, 0.1, 1 and 10.

Held-out logarithmic losses were averaged equally across blocks within participant and load, across loads, and then across participants. Bootstrap intervals resampled paired participant-level losses while holding fitted models and folds fixed. Because task loads followed a fixed order, this analysis quantified discrimination of the recorded task conditions, which also differed in time on task.

Uncertainty was estimated using 10,000 group-stratified participant bootstrap samples.

#### SM6. Spatial and temporal metrics

Spatial expression was characterized at both frame and participant levels. For each assigned frame, cosine similarity and Euclidean distance to its CAP centroid were calculated over available coordinates. Participant-specific CAP maps were obtained by averaging valid observations assigned to each state within each condition. Their spatial organization was quantified using correlation and cosine similarity to the corresponding centroid, together with amplitude measures. Between-condition reconfiguration was assessed using correlation, cosine and Euclidean distances between participant-specific maps. Global reconfiguration was summarized by the mean spatial distance across available CAPs and the Jensen–Shannon divergence between state-occupancy distributions.

Temporal segments were interrupted at censored samples, recording boundaries, block boundaries and discontinuities in the 1-Hz grid. Transitions and dwell periods were therefore never extended across missing intervals. Condition-level summaries required at least 30 assigned frames. Task-rest differences, pairwise load differences, linear load effects and load curvature were calculated within participants before group comparison. Mean-task values were calculated as the equally weighted mean of all three available task loads. Metric definitions and channel-level procedures follow.

##### SM6.1. Spatial correspondence and channel-level measures

Frame-to-centroid cosine similarity was calculated on the frame’s available coordinates. Euclidean distances were scaled to the full representation as

$$d_E(a,b) = \sqrt{\frac{P}{m}\sum_{j\in O}\left(a_j - b_j\right)^2},$$

where $P$ is the full number of coordinates and $m = |O|$ is the number jointly observed. This scaling was used for descriptive distances; the clustering objective remained the summed observed-coordinate error.

Participant-specific state maps required at least three observed state frames per coordinate. Map-level geometry required at least 70% of atlas coordinates. Cosine distance was $1 - \cos(a,b)$, and correlation distance was $1 - \mathrm{corr}(a,b)$. Map magnitude was summarized by root-mean-square amplitude and its full-dimensional $L_2$ equivalent. Normalized spatial-weight entropy was calculated from the relative absolute amplitudes across available coordinates.

Spatial reconfiguration was evaluated between rest and each task load and between pairs of task loads. Mean task-related reconfiguration was the average of the three rest-to-load distances. Linear load-related reconfiguration was half the difference between the rest-to-2-back and rest-to-0-back distances. Spatial-expression and reconfiguration results for the separately fitted HbO and HbR CAPs are presented in Figures S7a and S7b, respectively.

Channel-level state amplitudes required at least 10 observed state frames. Signed change was the difference between condition-specific amplitudes, and absolute change was its absolute value. Joint channel reconfiguration was

$$d_{\mathrm{HbO,HbR}} = \sqrt{(\Delta \mathrm{HbO})^2 + (\Delta \mathrm{HbR})^2}.$$

Observed transition-step amplitudes were calculated separately as the mean signal difference between consecutive frames assigned to a specified source–target transition, requiring at least three observed transitions per channel. These signal changes were distinct from transition probabilities. Channel-level effects for between-condition CAP changes and observed transition steps are shown in Figures S8a and S8b, respectively. Standardized effect estimates for the resting HbO CAP3-to-CAP4 transition are provided in Figure S9.

CAP maps were displayed on the ICBM152 surface using a bounded geodesic Gaussian kernel with a 7.5-mm standard deviation and a 15-mm cutoff. Statistical inference used measured channels or assigned parcels; surface interpolation was used only for visualization. The complete ROI-to-channel correspondence, source and detector identifiers, MNI coordinates, anatomical labels and Yeo-7 network assignments are listed in Supplementary Table S5.

#### SM6.2. Temporal metrics and condition contrasts

For state $k$, occupancy was $n_k/N$, where $n_k$ was the number of assigned frames and $N$ the total number of eligible frames. Dwell times were calculated from consecutive runs of identical labels at 1-Hz resolution. Completed dwell times excluded spells touching either boundary of a continuous segment.

Let $C_{ij}$ denote the number of observed adjacent frame pairs assigned to states $i$ and $j$. Transition probability was

$$P_{ij} = \frac{C_{ij}}{\sum_j C_{ij}}.$$

Entry rate into state $j$ was $\frac{60}{A}\sum_{i \neq j} C_{ij}$, where $A$ was the number of observed adjacent one-second intervals. Switching rate was $\frac{60}{A}\sum_i \sum_{j \neq i} C_{ij}$. A separate start-inclusive entry measure counted all state spells, including those beginning at segment boundaries, and divided by total valid duration.

Normalized transition entropy was

$$H_{\mathrm{tr}} = -\frac{1}{\log K} \sum_i w_i \sum_j P_{ij} \log P_{ij},$$

$$w_i = \frac{\sum_j C_{ij}}{\sum_i \sum_j C_{ij}}.$$

Transition predictability was $1 - H_{\mathrm{tr}}$. Lempel–Ziv complexity was calculated separately for each uninterrupted sequence. The phrase count was normalized by sequence length and alphabet size, bounded to $[0, 1]$, and combined across segments using length weights [25].

First-passage latency was calculated from each source-state frame to the next strictly subsequent target-state frame within the same segment. Only observed passages contributed to the mean and median; unavailable passages were retained as missing and were not replaced by segment duration.

For a condition-level measure $M$, linear load and load curvature were defined as

$$M_{\text{linear}} = \frac{M_{2\text{-back}} - M_{0\text{-back}}}{2},$$

$$M_{\text{curvature}} = M_{2\text{-back}} - 2M_{1\text{-back}} + M_{0\text{-back}}.$$

All contributing conditions were required for a contrast to be available. Within-participant condition changes were tested using one-sample tests of the paired differences, separately in the pooled sample and each diagnostic group. Within-participant changes in CAP dynamics with task load and mean task engagement are shown in Figure S13.

#### SM7. Task alignment and phase analyses

Task-related recruitment was examined by aligning CAP assignments to block triggers and averaging state-indicator sequences across repeated blocks within participants. The primary window covered 4–39 s after the trigger and was represented using either 35 one-second bins or seven five-second bins. An alternative alignment covered 3–27 s after the first recorded trial in blocks meeting the timing criteria specified below.

Group differences in trajectory shape were assessed after subtracting each participant’s temporal mean, thereby separating temporal modulation from overall occupancy. Age- and sex-adjusted group effects were evaluated using 4,999 permutations of participant residual curves. Temporal alignment within participants was assessed using circular shifts of complete state-probability profiles. These permutation procedures preserved the dependence among observations belonging to the same participant [26].

To characterize changes within blocks, occupancy was summarized during early, middle and late phases, defined as 4–14, 14–29 and 29–39 s after the trigger. Entry probability was calculated conditional on the preceding frame being outside the target CAP, whereas maintenance probability was calculated conditional on the preceding frame being inside that CAP. We examined late-minus-early changes and their modulation by task load, including the within-participant difference between 2-back and 0-back. Whole-trajectory tests and scalar phase contrasts were analyzed as distinct endpoints.

Task-phase summaries required at least half of the scheduled samples in each block phase. Five-second trajectory bins required at least three valid samples. First-trial alignment included blocks with the first trial occurring 1–5 s after the trigger, the last trial occurring 28–36 s after the trigger, and a first-to-last trial interval of at least 27 s. Pretrigger comparisons used the interval −5 to 0 s and additionally required complete scheduled coverage and no recorded trial or block trigger during the preceding 10 s.

Repeated-block occupancy profiles were averaged within recordings and subsequently within participants. Entry and maintenance probabilities were calculated from their respective event counts and eligible transition opportunities. Scalar within-participant effects were evaluated using 4,999 sign permutations. Group trajectory tests permuted complete participant residual curves after age and sex adjustment. Reported trajectory confidence intervals were pointwise intervals for participant means.

#### SM8. Cognitive annotation

CAPs were annotated using meta-analytic association maps from NeuroSynth [27]. The reference library comprised 123 cognitive and behavioral terms distributed with the study by Hansen et al. [28]. For domain-level summaries, we grouped 59 terms into 11 defined cognitive domains. Each term map was standardized across the full cortex before equal-weight averaging within its domain.

Channel locations were mapped to the Schaefer 400-parcel atlas, retaining assignments within 10 mm of the corresponding cortical parcel and averaging channels assigned to the same parcel [29]. This procedure yielded 70 measured parcels. Spatial Spearman correlations were calculated between CAP amplitudes and reference maps over this fixed measurement footprint. The main domain profiles used absolute CAP amplitudes, with HbO and HbR readouts evaluated separately. Significance was assessed using 10,000 hemisphere-preserving spatial rotations with one-to-one parcel reassignment, followed by restriction to the measured parcels [30]. False discovery rate correction was applied within each CAP and amplitude representation, pooling the two readouts of the joint atlas.

The 11 cognitive domains comprised attention; working memory; cognitive control; learning and episodic memory; language and semantics; visual recognition; action and motor control; affect and regulation; social cognition; decision and reward; and audition and speech. These were analysis-defined summaries of published term maps. HbO and HbR readouts from the joint atlas were evaluated against the same reference maps and measured parcels.

Spatial null distributions were generated by rotating the full 400-parcel reference maps before selecting the 70 measured parcels. Parcel ranks were recalculated after each rotation. Two-sided empirical probabilities were obtained from the smaller of the upper and lower null-tail counts, with a plus-one correction. Reference checks included 114 available, independently downloaded exact-term Neurosynth maps and an expanded catalogue of 1,332 verified association-test maps. Different reference libraries and amplitude representations retained separate correction families.

#### SM9. Clinical score regression and complementary correlations

##### SM9.1. Participants, outcomes and predictor sets

We fitted a separate ordinary least squares model for each clinical score across participants with major depressive disorder (MDD) and healthy controls (HC). The baseline included an intercept, age, sex, body mass index (BMI), metabolic syndrome (MetS) and smoking. One control lacked MetS data. We used participants with complete records for each outcome and predictor set and fitted nested models to identical observations. Clinical scores retained the supplied transformations and upstream imputation. We performed no additional imputation.

The 12 outcomes followed five categories in the clinical dataset. Illness profile comprised recurrence and overall depression severity. Symptom burden comprised physiosomatic symptoms, affective symptoms, pure FibroFatigue and cognitive-affective depressive symptoms. Suicidality comprised current ideation and total suicidal behavior. Personality was represented by neuroticism. Early stress comprised childhood sexual abuse, the four other adversity domains combined and total adversity.

We selected 11 joint-atlas measures characterized in the group analyses in the same cohort. The temporal model included CAP3 and CAP4 mean dwell times, normalized Lempel–Ziv complexity, switching rate and CAP2 entry rate during 2-back, the 2-back minus 0-back change in CAP2 entry rate, the corresponding change in late-minus-early CAP2 occupancy and the 0-back CAP4-to-CAP2 transition probability. The spatial model included 1-back CAP3 frame-to-centroid cosine similarity, mean CAP-map correlation distance from rest to 1-back and the 2-back minus 1-back change in CAP2 HbO amplitude at the right middle frontal channel ROI09. We also modeled each measure separately with the five covariates.

##### SM9.2. Construction of CAP composites

To summarize related measurements, we standardized each component across participants with complete imaging data for that index and averaged the signed z scores with equal weights. Component definitions and directions were specified before fitting the composite models, after the individual measures had been examined. No weights were estimated from symptom scores.

Temporal rigidity averaged the standardized mean dwell times of CAP3 and CAP4 and the negatives of the standardized switching rate (switches per minute) and normalized Lempel–Ziv complexity, all during 2-back. Higher values indicate longer persistence and less frequent or less complex switching. CAP2 recruitment averaged 2-back entry rate and fractional occupancy, the 2-back minus 0-back entry-rate difference and the difference between loads in late-minus-early occupancy, each standardized. Early and late windows were 4–14 and 29–39 s after the block trigger. The recruitment index thus includes fractional occupancy in place of the CAP4-to-CAP2 probability used in the eight-measure analysis.

Spatial reorganization averaged the standardized mean correlation, cosine and Euclidean distances between resting and 1-back CAP maps. We fitted each composite separately, then included both temporal indices together. We assessed the additional contribution of spatial reorganization by comparing the two- and three-index models within the same subset. We also repeated the temporal model after omitting one component at a time. In a separate sensitivity analysis, we added diagnosis to both baseline and full models to quantify the contribution of imaging measures after accounting for group mean differences.

##### SM9.3. Regression inference and internal validation

We report the change in explained variance ($\Delta R^2$) relative to the corresponding baseline, HC3 robust Wald F tests for jointly added variables and two-sided t tests with HC3 standard errors for standardized coefficients. Within each clinical family, Benjamini–Hochberg correction covered all outcomes and tests in each of five sets separately. These sets comprised the two original predictor blocks, the 11 individual measures, the three single-composite models, the two joint composite models and their five conditional coefficients. We applied the same procedure separately to sensitivity analyses. Restricted wild bootstrap tests used 19,999 draws with Rademacher weights, leverage-adjusted residuals under the null and HC3 studentization.

We compared models in the same participants with identical fivefold partitions over 20 repetitions. Composite standardization used the training folds only. For each repetition, we pooled held-out predictions across folds and computed $R^2$ as one minus the ratio of squared prediction errors to the total sum of squares around the sample mean. We averaged these $R^2$ values across repetitions. The CAP atlas and selected features were held fixed. A negative value indicates larger squared errors than prediction by the overall sample mean.

For fitted curves, we varied the displayed predictor over its observed range and held other predictors at their sample means. Points represent the adjusted mean at each participant’s observed value plus the residual from the full model. Bands show pointwise 95% confidence intervals for the fitted mean.

##### SM9.4. Complementary correlations within MDD

Within the MDD group, we calculated unadjusted Spearman correlations between joint-atlas features and clinical scores, with Pearson correlations as complementary estimates. We used two-sided sequential permutation tests [31]. We calculated FDR q values within endpoint families and separately over the complete correlation screen for each method.

For clinical correlations, a feature–scale pair was eligible when it contained at least 20 participants and at least 80% of participants with an available value for that scale. Constant and insufficiently varying features were excluded. The joint-atlas screen comprised 16,214 eligible pairs per correlation method. Sequential permutation testing stopped at the 500th exceedance of the observed absolute correlation or after 499,999 permutations. The probability was $500/L$ when the stopping threshold was reached at permutation $L$, and $(g + 1)/(B + 1)$ otherwise, where $g$ was the number of exceedances in $B$ permutations.

For separate HbO and HbR atlases, partial Pearson correlations were calculated between age- and sex-residualized variables. Partial Spearman correlations were calculated after ranking the variables and covariates and then residualizing the ranked variables. Their significance was evaluated using the residual degrees of freedom. These analyses were distinct from the unadjusted joint-atlas correlations.

The lines and bootstrap bands in the correlation plots are descriptive. Significance was determined by the permutation tests.

#### SM10. Multivariate discrimination and validation

Partial least squares discriminant analysis (PLS-DA) was used to evaluate multivariate discrimination between MDD and healthy controls by relating CAP-derived predictors to a binary diagnostic response [32]. Four imaging-only models were evaluated: joint HbO-HbR, HbO, HbR, and feature fusion from independently fitted HbO and HbR atlases. The joint HbO-HbR atlas provided the primary imaging model and the CAP features for the paired ACE comparison.

##### SM10.1. Predictors and nested cross-validation

The initial imaging feature sets contained 3,644 joint-atlas features and 2,284 features for each single-chromophore atlas. Features represented channel amplitudes, framewise expression, participant-map properties, state timing, sequence organization, transitions, first-passage latency, and spatial and global reconfiguration. The basis comprised resting-state values, mean-task-minus-rest changes, linear and quadratic load contrasts, and rest-to-task reconfiguration measures.

Within each training partition, features required at least 80% available values. Remaining missing entries were replaced by training medians. Features with negligible variance or deviations from their median in fewer than 5% of training participants were removed, subject to a minimum of two varying observations. Redundancy was reduced within each feature domain using an absolute correlation threshold of 0.98 and a deterministic feature order. Retained features were standardized and weighted to balance the contributions of domains and input blocks. Principal component analysis was fitted to the resulting training matrix and retained 90% of its variance.

Threefold inner cross-validation selected one to three PLS components, choosing the smallest model whose mean squared error was within one standard error of the minimum [33]. Performance was evaluated using five repetitions of stratified fivefold outer cross-validation [34]. All preprocessing transformations were fitted within the respective training partitions.

For each participant, the five out-of-fold prediction scores were averaged before calculating AUC, average precision, accuracy, balanced accuracy, sensitivity and specificity. MDD was coded as 1, and the classification threshold was fixed at 0.5. Model-level Benjamini–Hochberg correction was applied separately across the four imaging-only models and the two models in the ACE comparison.

For primary PLS-DA inference, 499 permutations shuffled labels within the first outer repetition’s test-fold strata, preserving foldwise case–control totals. Each permutation repeated supervised fitting and inner component selection; outcome-independent training transformations could be reused. Permutation probabilities referred to first-repetition AUC, separately from performance calculated using predictions averaged across all five repetitions.

AUC confidence intervals were defined by the 2.5th and 97.5th percentiles of 600 group-stratified bootstrap samples of fixed participant-level mean out-of-fold scores.

These intervals were conditional on the fitted predictions and excluded uncertainty from refitting the analysis pipeline.

##### SM10.2. Childhood adversity and training-fold CAP validation

The paired analysis included 67 participants with MDD and 33 healthy controls with data on joint CAP features, sex, body mass index (BMI), metabolic syndrome (MetS) and total adverse childhood experiences (ACEs). The reference model used joint fNIRS features, sex, BMI and MetS. The extended model added the supplied rank-based total ACE score (zRtotalACE), retaining any upstream imputation. Both models used the same inner and outer folds. Each non-imaging predictor was standardized within the training partition and divided by $\sqrt{3}$ before joint principal component analysis, keeping the weights of the shared predictors identical across models.

AUC differences were evaluated on the same participants using fixed mean out-of-fold scores, with percentile intervals from 1,000 group-stratified paired bootstrap samples. Two-sided paired DeLong tests [35] used FDR correction across the five imaging-only comparisons. The single paired ACE contrast used an unadjusted p-value. These comparisons were conditional on the fitted predictions and excluded model-refitting uncertainty.

The primary models used a fixed CAP dictionary estimated from the whole imaging sample, and their cross-validation estimates were conditional on this shared atlas. A separate sensitivity analysis reconstructed CAPs within each training fold and assigned held-out participants to the resulting atlas.

Training-fold CAP validation used a separate shuffled fivefold partition generated independently of diagnosis. Channel selection and CAP fitting used training participants only. Channels required at least 20% training-participant coverage in either recording; frame assignment required at least 40% of the selected physical channels. Four-state atlases were fitted using balanced sampling of up to 95 frames per participant–condition combination, and held-out frames were assigned to the corresponding training atlas.

Reduced features comprised occupancy, dwell time, transition probabilities, switching and state-specific channel maps for each condition and task–rest change. Preprocessing and PCA were fitted within training folds, with one fixed PLS component. The four imaging models were evaluated using 999 label permutations with the partition held fixed, followed by Benjamini–Hochberg correction of AUC tests across models. These estimates were reported separately because their atlas procedure, feature set and validation design differed from the primary analysis.

##### SM10.3. Score visualization and feature importance

Full-sample PLS scores were used only for descriptive visualization. Component signs were aligned to positive diagnostic loadings, and scores were standardized across participants. One-component score plots show the median and empirical 2.5th–97.5th percentiles for each group.

Variable importance in projection (VIP) was derived from PLS weights back-projected through the PCA loadings to retained predictors. Within-component normalized squared weights were combined according to explained response variance, multiplied by the number of retained predictors and square-rooted [33]. Stability was assessed using 300 group-stratified participant bootstrap samples, repeating preprocessing, PCA and PLS fitting with the selected final component count fixed. Percentile intervals were conditional on feature retention, and retention proportions were also reported. VIP, its reference value of 1 and coefficient signs supported interpretation rather than featurewise significance testing.

#### SM11. Statistical inference and multiple comparisons

Between-group differences in participant-level CAP measures were assessed using linear models including diagnosis, age and sex. Heteroskedasticity-consistent HC3 standard errors were used to calculate group coefficients, confidence intervals and two-sided tests [36]. Positive group coefficients indicated higher values in MDD. Within-participant condition contrasts were evaluated separately from between-group differences in those contrasts. Multiple testing was controlled using the Benjamini-Hochberg procedure, with ($q<0.05$) as the significance threshold [37]. Correction families followed the tested endpoint and comparison structure set out below. Sample sizes were determined separately for each estimable endpoint, and graphical selection did not alter the original correction families.

Benjamini–Hochberg correction was applied to all estimable tests within each defined family. Unavailable or degenerate tests remained missing. Figures showing selected endpoints retained the correction obtained from the complete original family.

| Analysis | Correction family |
| --- | --- |
| State-specific spatial or temporal measures | CAPs within a fixed atlas, metric and condition or contrast |
| Transition probabilities and first-passage measures | Target states within a fixed source state, atlas, metric and context |
| Global sequence and reconfiguration measures | Related measures within a fixed atlas, domain and context |
| Channel-level effects | Testable physical channels within a fixed atlas, readout, metric, state or directed path, and context |
| Task-locked effects | CAPs within a fixed atlas, window, load, contrast and statistical model |
| Clinical regression of individual measures and sets | Within each clinical category, both predictor sets across outcomes for the joint tests, or all 11 measures across outcomes for the individual tests. |

| Analysis | Correction family |
| --- | --- |
| Clinical regression of composites | Within each clinical category, separate families for three single-composite models, two joint models and five conditional coefficients across outcomes. |
| Within-MDD correlations | Tests within the specified scale, domain, context and endpoint family; channel families additionally fixed CAP and readout, and directed families fixed source CAP |
| Screen-wide clinical inference | All eligible feature–scale pairs, separately for Pearson and Spearman correlations |
| Cognitive annotation | All reference terms or domains within a fixed CAP, reference library and amplitude representation; joint-atlas families pooled HbO and HbR readouts |
| PLS-DA imaging-only discrimination | Four imaging models; first-repetition nested-permutation AUC tests |
| PLS-DA discrimination in the ACE sample | Two models in the matched ACE sample (first-repetition nested-permutation AUC tests) |
| Training-fold CAP validation | Four imaging models; AUC tests using 999 label permutations |
| PLS-DA paired model comparisons | Five imaging-only contrasts in one FDR family. The single paired ACE contrast used an unadjusted p value. |

Screen-wide correction applied only to the complementary correlation analyses. Likewise, cognitive-domain results retained their own correction and were not interpreted as passing correction across the expanded Neurosynth catalogue.

For the covariate sensitivity analysis, Pillai’s trace tested 11 joint-atlas measures from Figures 2–5 in two sets (three spatial, eight temporal and task). Each model retained group, age and sex and added BMI, metabolic syndrome (MetS), psychotropic medication use, education or smoking. Reference models used the same participants as each expanded model. We applied Benjamini–Hochberg correction separately to the 10 expanded multivariate tests and the 55 individual HC3 t tests.

### Supplementary Results

#### SR1. State stability and cognitive annotation

The four-state joint solution had a mean held-out adjusted Rand index of 0.844 (SD, 0.057) across independent training subsets. Assignment agreement under alternative channel-quality thresholds ranged from 85.4% to 96.8%. Data retention and usable-channel coverage showed no significant MDD–HC differences after FDR correction (all $q \geq 0.634$; Figures S3a and S3b and Table S1). CAP2 and CAP3 had heterogeneous HbO distributions, including opposing amplitudes in inferior frontal regions, alongside predominantly negative and positive HbR amplitudes, respectively (Figures S1a, S1b and S2A–D).

Spatial correlation analysis further revealed different cognitive-domain associations across CAPs (main Figure 1E; Supplementary Figure S2E, F). For CAP1, absolute HbO amplitudes were negatively correlated with the language map ($\rho = -0.493$, $q = 0.037$), while absolute HbR amplitudes were negatively correlated with the vision map ($\rho = -0.686$, $q = 0.037$). CAP2 showed a positive correlation between absolute HbO amplitudes and the vision map ($\rho = 0.521$, $q = 0.035$). CAP4 exhibited the largest number of significant associations: its absolute HbO amplitudes were negatively correlated with language ($\rho = -0.523$, $q = 0.018$) and speech ($\rho = -0.598$, $q = 0.041$), whereas its absolute HbR amplitudes were negatively correlated with vision ($\rho = -0.696$, $q = 0.018$) and positively correlated with decision making ($\rho = 0.665$, $q = 0.041$). All seven associations survived FDR correction. No cognitive-domain correlations survived FDR correction for CAP3 (Supplementary Table S2).

The 84-participant subsample yielded the same four CAPs, with spatial correlations of 0.9984–0.9998 between matched joint centroids. All eight HbO and HbR profiles retained their highest-ranked cognitive domain (profile $\rho$ = 0.973–1.000). All seven original domain associations retained their direction and six met the FDR threshold in the subsample. Vision remained the strongest correlate of CAP2 HbO (full cohort, $\rho = 0.521$, $q = 0.035$; subsample, $\rho = 0.476$, $q = 0.057$; Figure S3c and Table S3).

Separate HbO and HbR analyses also identified spatially differentiated CAPs and significant cognitive-domain associations (Supplementary Figures S4a–S4c). The HbO-only analysis similarly showed negative correlations with language and positive correlations with vision, together with a negative correlation with decision making (all $q \leq 0.022$). In the HbR-only analysis, CAP2 was negatively correlated with cognitive control and decision making and positively correlated with language, vision and speech (all $q = 0.018$) (Supplementary Table S2).

#### SR2. Spatial expression and channel localization

Using the four-state joint HbO-HbR atlas, we next examined whether CAP spatial expression and its reconfiguration across conditions differed between MDD and HC. After adjustment for age and sex, MDD showed lower frame-to-centroid cosine similarity during 1-back for CAP1, CAP3 and CAP4 ($\beta$ = −0.043, −0.057 and −0.045; $q$ = 0.012, 0.012 and 0.002, respectively), together with greater frame-to-centroid

Euclidean distance for CAP3 at rest ($\beta = 0.367$, $q = 0.018$; main Figure 2A). Corresponding differences were evident in participant-specific CAP maps. Map-to-centroid cosine similarity was lower in MDD for all four CAPs at rest ($q = 0.028$–$0.045$), while both correlation and cosine similarity were lower for CAP1, CAP3 and CAP4 during 1-back (all $q \leq 0.035$; main Figure 2B; **Supplementary Figure S5**).

These within-condition differences were accompanied by greater spatial reconfiguration between conditions. Averaged across CAPs, correlation, cosine and Euclidean distances were higher in MDD for rest-to-1-back reconfiguration (all $q \leq 0.004$), mean rest-to-task reconfiguration across the three loads (all $q \leq 0.043$), and the change from 1-back to 2-back (all $q = 0.046$; main Figure 2C). The rest-to-1-back change in the CAP occupancy distribution was also greater in MDD ($q = 0.044$). At the individual-state level, CAP1 and CAP3 showed greater correlation and cosine distances from rest to 1-back and from 1-back to 2-back (all $q \leq 0.033$). CAP1 additionally showed greater reconfiguration from 0-back to 1-back across all three distance measures (all $q \leq 0.034$). Greater distances were also observed for CAP4 from rest to 1-back using correlation and cosine measures ($q = 0.005$ and $0.009$), and for CAP2 using Euclidean distance for mean rest-to-task reconfiguration and the 1-back-to-2-back change ($q = 0.027$ and $0.037$, respectively; main Figure 2D; **Supplementary Figure S6**).

Channel-level analyses identified localized amplitude changes within these CAP-condition comparisons (main Figure 2E). For CAP1, MDD showed greater absolute HbO changes from 0-back to 1-back in the right middle frontal gyrus (ROI14) and left superior frontal gyrus (ROI40; both $q = 0.044$), and greater absolute HbR changes from rest to 0-back in the left superior frontal gyrus (ROI45; $q = 0.003$). Joint HbO-HbR channel distances were also greater in the left superior frontal gyrus (ROI45) from rest to 0-back ($q = 0.002$), the left inferior frontal gyrus (ROI48) from rest to 1-back ($q = 0.024$), and the left postcentral gyrus near the midline (ROI27) from 0-back to 1-back ($q = 0.047$). For CAP2, the signed HbO change from 1-back to 2-back was more positive in MDD in the right middle frontal gyrus (ROI09, $\beta = 0.326$, $q = 0.040$, main Figure 2E). Numerical results are provided in **Supplementary Table S4**, and complete ROI localization and network assignments are provided in **Supplementary Table S5**.

Spatial expression and reconfiguration for the independently fitted HbO and HbR atlases are shown in Figures S7a and S7b. Channel-level between-condition changes and observed transition-step amplitudes are provided in Figures S8a and S8b, with standardized resting HbO CAP3-to-CAP4 transition-step effects in Figure S9.

#### SR3. Temporal organization and first passage

Having characterized differences in CAP spatial expression, we next examined the temporal organization of the joint HbO-HbR states. After adjusting for age and sex, MDD showed lower normalized Lempel-Ziv complexity and transition entropy during 0-back and 2-back, along with higher transition predictability and mean self-transition probability (all $q = 0.030$ during 0-back and $q < 0.001$ during 2-back; main Figure 3A, B). Switching rates were also lower in MDD during 0-back ($\beta = -1.674$ switches/min,

$q = 0.030$) and 2-back ($\beta = -2.628$ switches/min, $q < 0.001$; main Figure 3C). These differences were retained in the equally weighted task averages (all $q < 0.007$; **Supplementary Figures S10a and S11A–C**).

At the individual-state level, CAP1 entry rates were lower in MDD across all three task loads ($q = 0.016$-$0.040$), while CAP3 entry rates were lower during 0-back and 2-back ($q = 0.016$ and $0.048$, respectively). CAP2 showed a pronounced reduction during 2-back ($\beta = -0.998$ entries/min, $q < 0.001$; main Figure 3D), together with a more negative 2-back-minus-0-back contrast in MDD ($\beta = -0.584$ entries/min, $q = 0.026$; **Supplementary Figures S10b and S11D**). When segment starts were included in the entry count, lower rates were observed for CAP1 during 0-back and all four CAPs during 2-back (all $q < 0.05$; main Figure 3E). Reduced entry was accompanied by greater persistence of selected states. Self-transition probability was higher in MDD for CAP4 during 0-back ($q = 0.014$) and for CAP3 and CAP4 during 2-back (both $q = 0.027$; main Figure 3F). Mean dwell times during 2-back were longer by 1.931 s for CAP3 ($q = 0.005$) and 2.340 s for CAP4 ($q = 0.001$; main Figure 3G).

First-passage analyses additionally identified path-specific delays at rest (main Figure 3H). Mean first-passage latency was longer in MDD from CAP2 to CAP4 ($\beta = 6.353$ s, $q = 0.004$) and from CAP3 to CAP1 ($\beta = 5.370$ s, $q < 0.001$), with corresponding increases in median latency (both $q < 0.004$). Median CAP2-to-CAP4 latency was also longer during 2-back ($\beta = 1.686$ s, $q = 0.012$). For CAP3-to-CAP1 mean latency, the MDD-HC difference was smaller during task than at rest, as indicated by the negative group difference in the mean-task-minus-rest contrast ($\beta = -4.129$ s, $q = 0.022$; **Supplementary Figures S10b and S11H**).

Complementary analyses using the independently fitted HbO atlas showed the same pattern of reduced sequence complexity and switching, together with increased persistence, during 2-back (all $q < 0.001$; **Supplementary Figures S12a and S12b**). Corresponding global sequence measures from the HbR-only atlas showed the same directions of group differences but did not survive FDR correction (**Supplementary Figures S12c and S12d**). Numerical results for the joint-CAP temporal analyses are provided in **Supplementary Table S6**.

Within-participant changes in temporal measures with linear load and mean task engagement are shown in Figure S13.

#### SR4. Directed transitions and condition contrasts

To characterize the specific transitions accompanying reduced switching and greater state persistence, we next examined directed transition probabilities between joint HbO-HbR CAPs. After adjustment for age and sex, MDD showed a lower probability of transitioning from CAP4 to CAP2 during 0-back ($\beta = -3.22$ percentage points, $q = 0.015$), accompanied by a higher CAP4 self-transition probability ($\beta = 4.76$ percentage points, $q = 0.011$). During 1-back, the probability of transitioning from CAP3 to CAP1 was lower in MDD ($\beta = -3.52$ percentage points, $q = 0.003$). During 2-back, significant differences were confined to higher self-transition probabilities for

CAP3 and CAP4 ($\beta = 5.23$ and $7.60$ percentage points; $q = 0.038$ and $0.041$, respectively; main Figure 4A; **Supplementary Figure S14**). These differences were also evident when transition probabilities were averaged equally across the three task loads. MDD showed a lower CAP3-to-CAP1 transition probability ($\beta = -3.23$ percentage points, $q = 0.012$), together with higher self-transition probabilities for CAP3 ($\beta = 4.15$ percentage points, $q = 0.012$) and CAP4 ($\beta = 4.64$ percentage points, $q = 0.009$; main Figure 4A, B). No resting-state transition differences survived FDR correction.

Within-participant task-rest contrasts further identified group differences involving CAP2 and CAP4 (main Figure 4B). The 0-back-minus-rest contrast was more positive in MDD for CAP2-to-CAP4 transitions ($\beta = 3.07$ percentage points, $q = 0.026$) and more negative for the reverse CAP4-to-CAP2 transition ($\beta = -3.14$ percentage points, $q = 0.037$). CAP4 self-transition probability also showed a more positive task-rest contrast in MDD during 0-back ($\beta = 4.27$ percentage points, $q = 0.033$) and across the mean task condition ($\beta = 4.14$ percentage points, $q = 0.037$). Group differences in pairwise task-load, linear-load and load-curvature contrasts did not survive FDR correction. Numerical results for the joint-atlas transition analyses are provided in **Supplementary Table S6**.

Complementary analyses using the independently fitted HbO atlas also identified reduced between-state transitions and increased self-transitions. During 2-back, MDD showed lower CAP2-to-CAP1 and CAP4-to-CAP2 transition probabilities, together with higher self-transition probabilities for CAP2 and CAP4 (all $q \leq 0.038$; **Supplementary Figure S15a**). No transition-probability differences survived FDR correction in the independently fitted HbR atlas (**Supplementary Figure S15b**).

#### SR5. Task phase modulation and temporal alignment

Within-participant analyses pooled across both groups revealed distinct recruitment patterns across task phases (main Figure 5B). CAP4 occupancy increased from the pre-trigger interval to the early phase in both 0-back and 1-back ($\Delta = 10.83$ and $10.85$ percentage points, respectively; both $q < 0.001$), then decreased from the early to late phase ($\Delta = -8.43$ and $-10.59$ percentage points; $q = 0.043$ and $0.009$). These later decreases were accompanied by lower CAP4 entry and maintenance probabilities at both loads (all $q \leq 0.024$). During 2-back, early-phase recruitment instead involved increased CAP3 occupancy ($\Delta = 10.39$ percentage points, $q = 0.002$) and reduced CAP1 occupancy ($\Delta = -8.46$ percentage points, $q = 0.010$), relative to the pre-trigger interval.

Circular-shift tests supported temporal alignment between CAP recruitment and task timing in the pooled sample (main Figure 5D). CAP1 and CAP4 showed significant alignment during 0-back and 1-back using both one-second and five-second trigger-aligned profiles (all $q \leq 0.007$). CAP2 showed significant alignment during 2-back across all three temporal representations ($q = 0.001$-$0.013$), while first-trial alignment additionally identified significant temporal modulation of CAP4 during 2-back ($q = 0.041$). Separate-atlas analyses also identified group differences in task-locked recruitment. Using five-second trigger-aligned trajectories, we detected differences in

HbO CAP3 during 1-back ($q = 0.028$) and in HbR CAP2 and CAP3 during 2-back ($q = 0.016$ and 0.020, respectively; **Supplementary Figures S17a and S17b**). Within the independently fitted HbR atlas, CAP2 additionally showed a smaller 2-back-minus-0-back change in late-minus-early occupancy in MDD ($\beta = -32.40$ percentage points, $q = 0.003$; **Supplementary Figure S17b**).

#### SR6. Covariate sensitivity of CAP group differences

Temporal and task measures jointly differed between groups in all five models (all $q < 0.009$). Spatial measures jointly differed with BMI, MetS, education or smoking (all $q < 0.007$). With medication use added, the spatial effect fell from Pillai’s $V = 0.293$ to 0.042 ($q = 0.585$). Five of the 30 patients in that model had no recorded medication use.

All 11 individual contrasts retained their direction across models. All met the FDR threshold with BMI, MetS, education or smoking, and seven did so with medication use. CAP2 entry during 2-back was consistently lower in MDD ($\beta = -1.254$ to $-0.943$ entries/min, all $q < 0.001$). The CAP2 occupancy contrast had a similar estimate with medication use ($-23.67$ versus $-23.79$ percentage points) and a wider 95% CI ($-56.81$ to 9.47, Table S8).

#### SR7. Dimensional associations with clinical scores

The eight temporal measures jointly met the within-family threshold for six outcomes, including overall depression severity, physiosomatic and affective symptoms, pure FibroFatigue, recurrence and neuroticism. The three original spatial measures did not reach the joint threshold for any outcome (Tables S**9** and S**10**). The temporal indices were available for 104 participants each and the spatial index for 63. Complete-record samples ranged from 95 to 98 for the two-index models and from 56 to 58 for the three-index models.

Temporal rigidity and CAP2 recruitment jointly accounted for significant additional variance in 11 of the 12 outcomes after within-family correction, with childhood sexual abuse as the exception. Wild bootstrap tests supported the same 11 associations. For overall depression severity, temporal rigidity and CAP2 recruitment contributed 5.26 and 6.62 percentage points of unique variance, respectively. Removing any one of the eight constituent measures preserved both coefficient directions and yielded a joint $\Delta R^2$ of 15.3–19.9% (Tables S**11** and S**12**).

In the 56 participants with complete spatial and overall depression data, the two temporal indices accounted for an additional 26.7% of the variance over the covariates. This increased to 29.7% with spatial reorganization. The incremental spatial effect did not meet the within-family threshold for any outcome. Mean held-out $R^2$ for overall depression severity changed from 0.167 to 0.170 in this subset (Figure S**18** and Table S**13**). In the pooled model for overall depression severity ($n = 95$), adding diagnosis to both the baseline and full models reduced the joint $\Delta R^2$ of the two temporal indices from 18.89% to 0.11% ($q = 0.8135$, Table S**12**). After this adjustment, none of the 12 two-index models met the within-family threshold. Tables S**9** and S**13** report the corresponding sensitivity analyses for the individual measure sets and the three-index model. The corresponding patient-only correlation estimates are provided in Figures S**19** and S**20** and Table S**14**.

#### SR8. Classification performance and feature contributions

We used partial least squares discriminant analysis (PLS-DA) to assess how well CAP features distinguished participants with MDD from healthy controls. In the imaging sample of 71 participants with MDD and 34 HCs, the joint HbO-HbR PLS-DA model selected one component in all 25 outer training folds and in the final full-sample fit (Figure S21A; Supplementary Figure S22). With the fixed atlas, mean out-of-fold predictions yielded an area under the receiver operating characteristic curve (AUC) of 0.694 and an average precision of 0.805 (Figure S21B, C). At the prespecified threshold of 0.5, accuracy was 67.6% and balanced accuracy was 59.2%, with sensitivity of 83.1% and specificity of 35.3% (Figure S21D). The first-repetition AUC used for permutation testing was 0.710 and survived FDR correction ($q = 0.012$; Figure S21F).

A separate validation analysis that reconstructed CAPs within training folds yielded an AUC of 0.657, an average precision of 0.790 and a balanced accuracy of 57.5%; permutation significance was retained after FDR correction ($q = 0.024$; Figure S21B, C, E, F). In the fixed-atlas comparisons, the joint model achieved a higher AUC than the HbR-only model ($\Delta\text{AUC} = 0.229$, $q = 0.011$), whereas its differences from the HbO-only model and feature fusion from separately fitted HbO and HbR atlases did not survive FDR correction ($q = 0.507$ and 0.057, respectively; **Supplementary Figure S23 and Supplementary Table S15**).

Feature-importance analyses identified contributions from both sequence organization and condition-related reconfiguration (Figure S21G, H). Resting mean self-transition probability had the highest VIP score (6.582), followed by resting normalized Lempel-Ziv complexity (5.645) and the rest-to-mean-task change in the CAP occupancy distribution (5.511). Higher self-transition probability and lower sequence complexity contributed to higher MDD-oriented prediction scores. Other leading predictors included changes in transition distributions, transition-matrix distance and load-related sequence complexity. At the feature-family level, global reconfiguration and sequence measures had the highest median VIP values. Bootstrap estimates of feature importance and component-selection results are shown in **Supplementary Figure S22**.

In the matched sample of 67 participants with MDD and 33 healthy controls, the reference model comprising joint fNIRS features, sex, BMI and MetS yielded an out-of-fold AUC of 0.592. Adding the total ACE score increased AUC to 0.788 ($\Delta\text{AUC} = 0.196$, 95% CI 0.063–0.323, paired $p = 0.0039$; **Supplementary Figure S24** and **Table S15**).

### Supplementary Figures

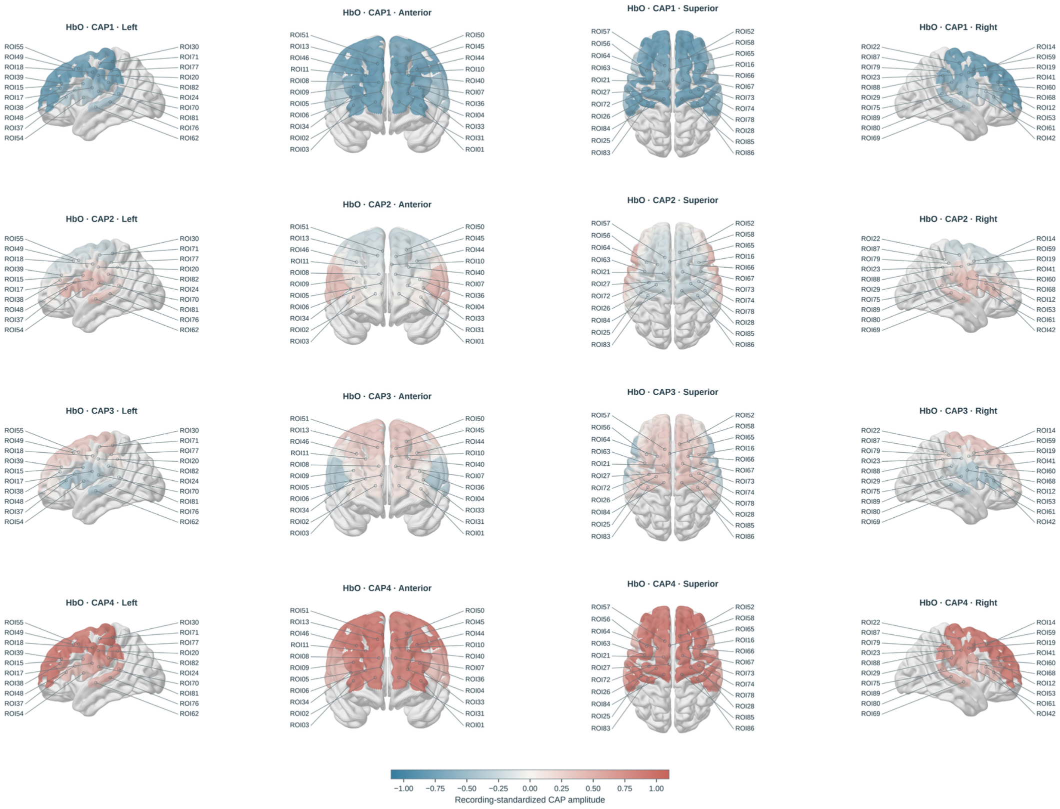


**Figure S1a. Complete channel labeling of the HbO readout of joint HbO–HbR CAPs.** CAP1–CAP4 are shown from left, anterior, superior and right cortical views. Colors represent recording-standardized oxygenated hemoglobin (HbO) centroid amplitudes on a common scale from −1.1 to +1.1. All 85 physical channels used in clustering are shown, with each ROI identifier labeled once across the four views of each CAP. Montage channels ROI32, ROI35, ROI43 and ROI47 did not contribute to clustering and are omitted. Values are displayed on the ICBM152 surface using a geodesic Gaussian kernel (standard deviation 7.5 mm; cutoff 15 mm). Interpolation is for display and does not imply measurements between channels. The maps are pooled fitted centroids, not group differences. HbO and HbR readouts share the same joint CAP assignments. CAP, coactivation pattern; ROI, region-of-interest channel identifier. Full montage and anatomical information for all 89 ROIs is provided in Table S5.

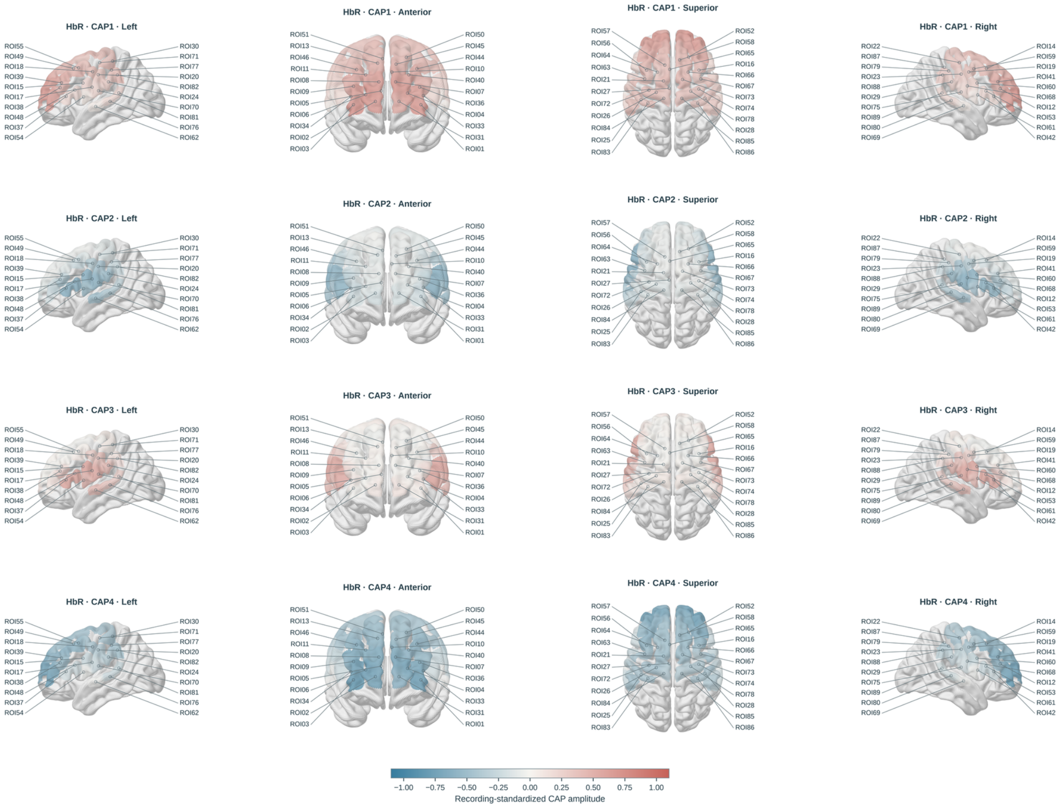


**Figure S1b. Complete channel labeling of the HbR readout of joint HbO–HbR CAPs.** CAP1–CAP4 are shown from left, anterior, superior and right cortical views. Colors represent recording-standardized deoxygenated hemoglobin (HbR) centroid amplitudes on a common scale from −1.1 to +1.1. All 85 physical channels used in clustering are shown, with each ROI identifier labeled once across the four views of each CAP. Montage channels ROI32, ROI35, ROI43 and ROI47 did not contribute to clustering and are omitted. Values are displayed on the ICBM152 surface using a geodesic Gaussian kernel (standard deviation 7.5 mm; cutoff 15 mm). Interpolation is for display and does not imply measurements between channels. The maps are pooled fitted centroids, not group differences. HbO and HbR readouts share the same joint CAP assignments. CAP, coactivation pattern; ROI, region-of-interest channel identifier. Full montage and anatomical information for all 89 ROIs is provided in Table S5.

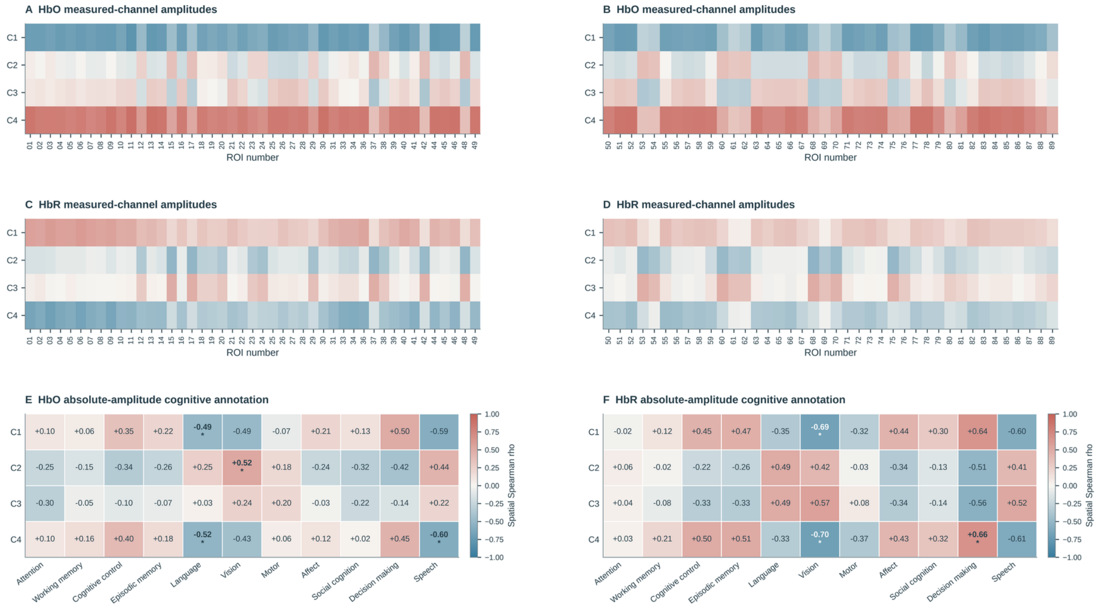


**Figure S2. Measured-channel CAP amplitudes and cognitive-domain correlations.** (A, B) HbO and (C, D) HbR centroid amplitudes of the joint atlas, split into channel ranges for readability. Columns identify montage channels and rows identify CAPs; unavailable values are blank. (E, F) Spatial Spearman correlations between absolute HbO and HbR CAP amplitudes and the 11 cognitive-domain maps underlying Figure 1E. Values are correlations across the 70 measured cortical parcels. Significance was evaluated with 10,000 spatial rotations and FDR correction across the 11 domains and both readouts within each CAP. Starred cells indicate $q < 0.05$. CAP, coactivation pattern; HbO/HbR, oxygenated/deoxygenated hemoglobin.

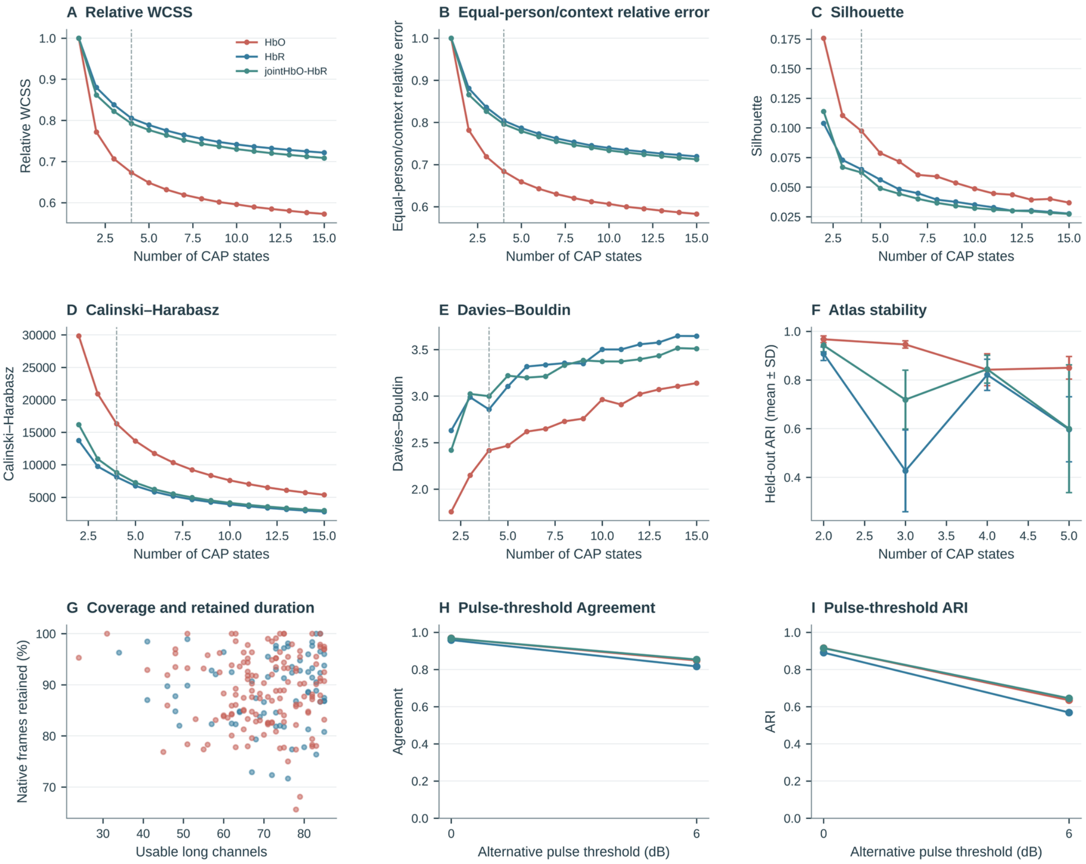


**Figure S3a. Signal quality, selection of the number of CAPs and sensitivity to channel-quality thresholds.** (A–E) Relative within-cluster sum of squares (WCSS), equally weighted participant/condition reconstruction error, silhouette score, Calinski–Harabasz index and Davies–Bouldin index for HbO, HbR and joint HbO–HbR representations. Dashed vertical lines indicate the common four-state solution, selected independently of diagnosis contrasts or classification performance. (F) Agreement between assignments from atlases fitted in separate training subsets, evaluated in a shared held-out subset using the adjusted Rand index (ARI). Error bars show the mean ± standard deviation across splits. (G) Recording-level numbers of usable long-separation channels and retained time points; blue and coral denote healthy controls and major depressive disorder, respectively. (H, I) Label agreement and ARI under alternative cardiac-pulsatility thresholds, calculated on frames valid in both analyses. CAP, coactivation pattern; HbO/HbR, oxygenated/deoxygenated hemoglobin.

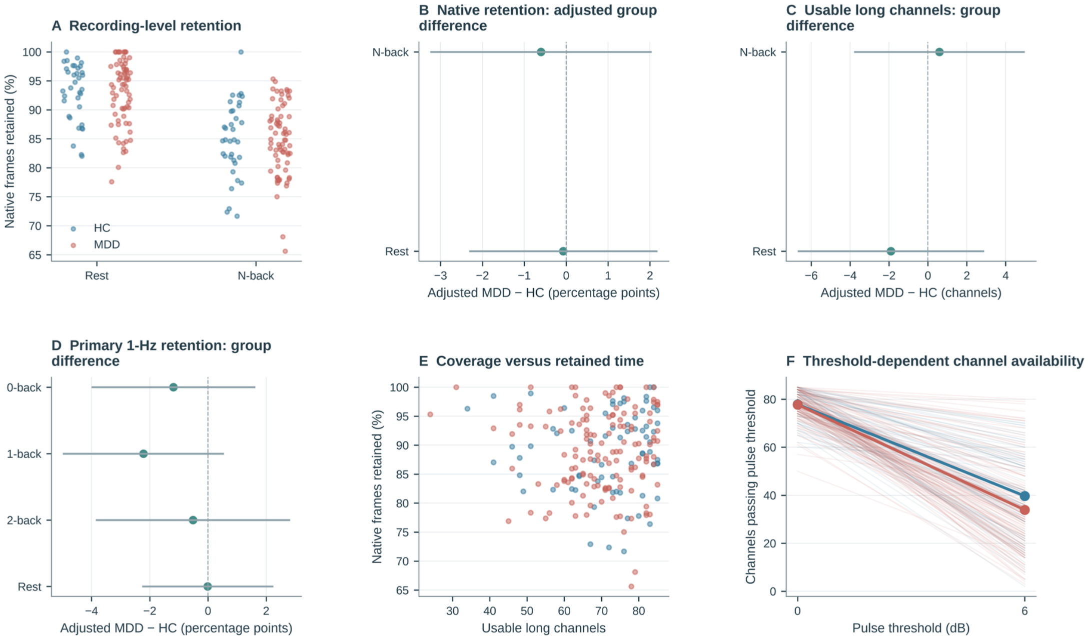



**Figure S3b. Quality-control comparisons between diagnostic groups.** (A) Recording-level data retention; blue and coral denote HC and MDD, respectively. (B–D) Age- and sex-adjusted MDD–HC differences in native-grid retention, usable long-separation channels and retention on the primary 1-Hz grid. Points and intervals show adjusted coefficients and 95% confidence intervals from participant-level analyses; significance was evaluated by residual permutations and FDR correction. (E) Relationship between usable-channel coverage and retained recording time. (F) Channel availability under alternative pulsatility thresholds; thin lines link the same recording and thick lines indicate group means. Group inference used participant-level summaries rather than treating repeated recordings as independent observations. None of the displayed quality-control group contrasts survived FDR correction. HC, healthy controls; MDD, major depressive disorder.

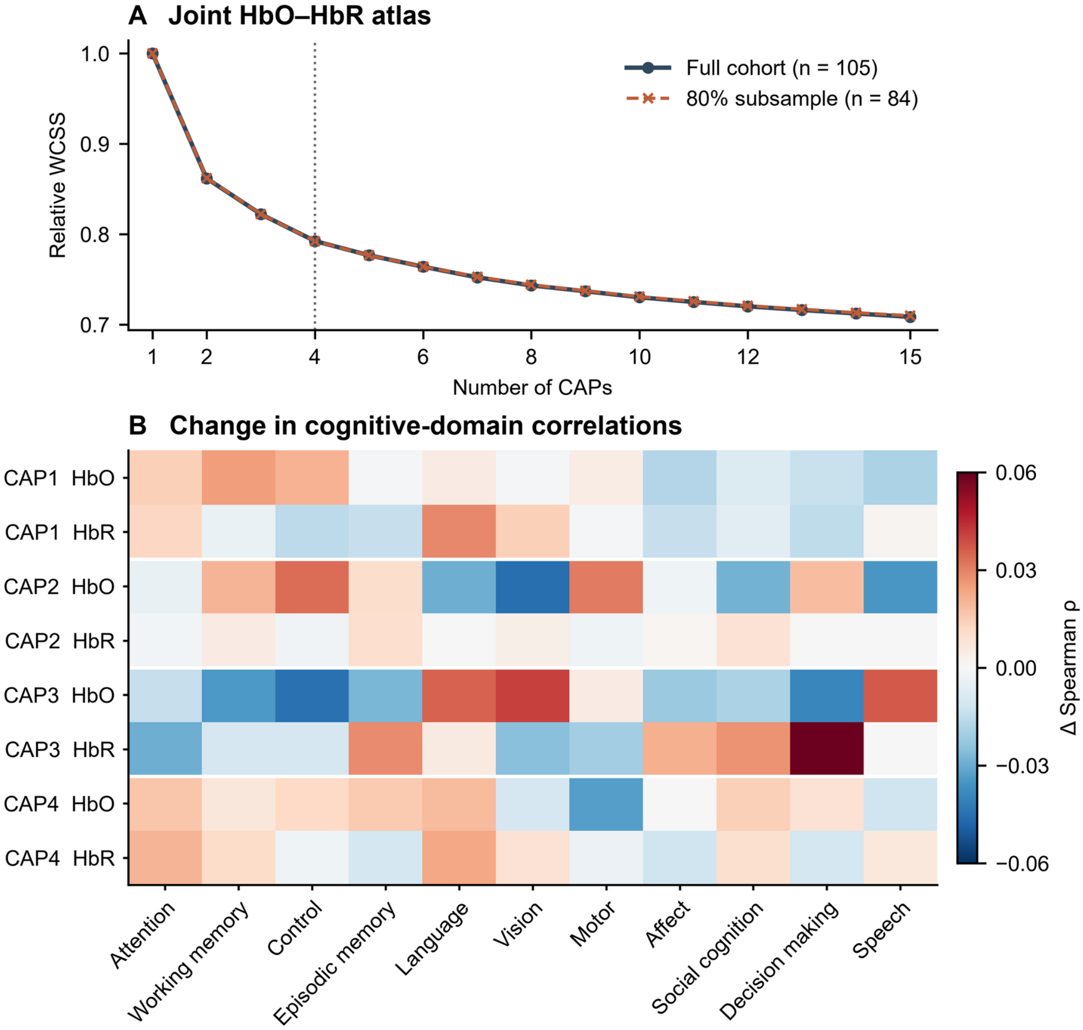


**Figure S3c. Reproducibility of the joint CAP atlas in a random 80% subsample.** (A) Within-cluster sum of squares (WCSS), normalized to its value at $K = 1$ for each fit. The vertical line marks the elbow selected in both samples ($K = 4$). (B) Change in the spatial Spearman correlation between absolute CAP amplitude and each cognitive-domain map across 70 measured parcels. Positive values indicate a higher correlation in the subsample. Each row represents one chromophore of a matched state.

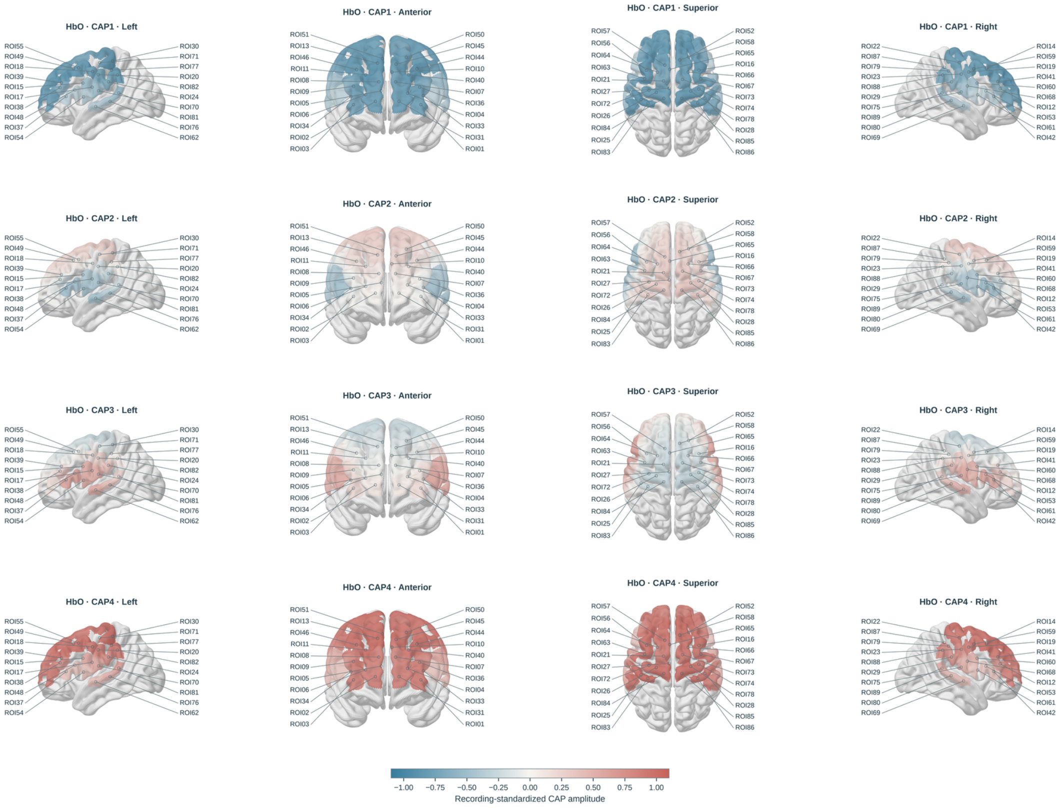


**Figure S4a. Complete channel labeling of separately fitted HbO CAP centroids.** CAP1–CAP4 are shown from left, anterior, superior and right cortical views. Colors represent recording-standardized oxygenated hemoglobin (HbO) centroid amplitudes on a common scale from −1.1 to +1.1. All 85 physical channels used in clustering are shown, with each ROI identifier labeled once across the four views of each CAP. Montage channels ROI32, ROI35, ROI43 and ROI47 did not contribute to clustering and are omitted. Values are displayed on the ICBM152 surface using a geodesic Gaussian kernel (standard deviation 7.5 mm; cutoff 15 mm). Interpolation is for display and does not imply measurements between channels. The maps are pooled fitted centroids, not group differences. CAP numbers refer to this separately fitted atlas and do not establish correspondence with states in other atlases. CAP, coactivation pattern; ROI, region-of-interest channel identifier.

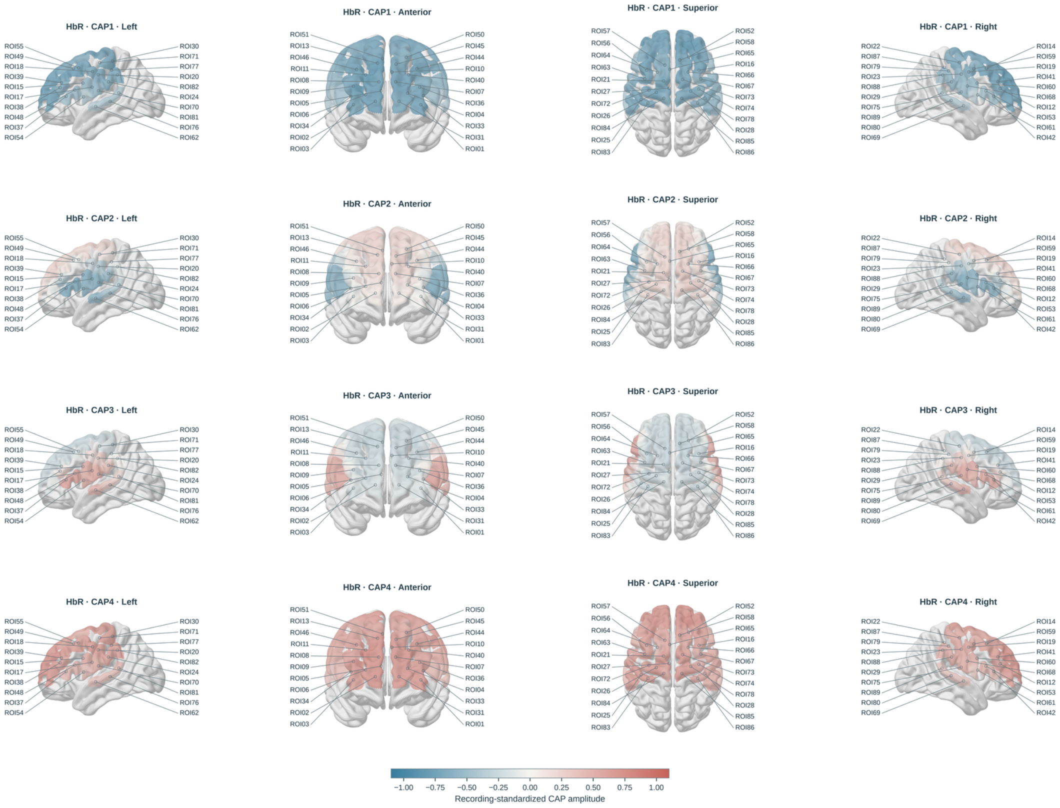


**Figure S4b. Complete channel labeling of separately fitted HbR CAP centroids.** CAP1–CAP4 are shown from left, anterior, superior and right cortical views. Colors represent recording-standardized deoxygenated hemoglobin (HbR) centroid amplitudes on a common scale from −1.1 to +1.1. All 85 physical channels used in clustering are shown, with each ROI identifier labeled once across the four views of each CAP. Montage channels ROI32, ROI35, ROI43 and ROI47 did not contribute to clustering and are omitted. Values are displayed on the ICBM152 surface using a geodesic Gaussian kernel (standard deviation 7.5 mm; cutoff 15 mm). Interpolation is for display and does not imply measurements between channels. The maps are pooled fitted centroids, not group differences. CAP numbers refer to this separately fitted atlas and do not establish correspondence with states in other atlases. CAP, coactivation pattern; ROI, region-of-interest channel identifier.

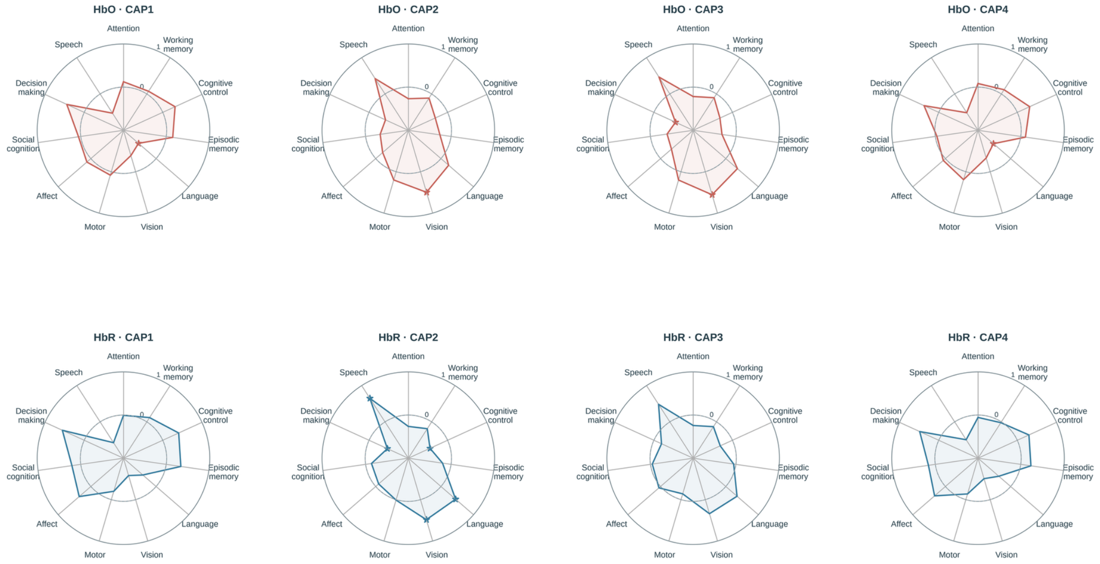


**Figure S4c. Cognitive-domain profiles of separately fitted HbO and HbR CAPs.** Radar plots show spatial Spearman correlations between absolute CAP amplitudes and 11 cognitive-domain maps within the 70 measured cortical parcels. Rows correspond to the independent HbO and HbR atlases and columns to CAP1–CAP4. Radial position is $\rho + 1$, with tick labels showing $\rho$ and the dashed ring indicating zero correlation. Star-shaped markers identify spatial-rotation tests surviving FDR correction across domains within each atlas, CAP and amplitude representation ($q < 0.05$). Matching CAP numbers across atlases do not imply matching spatial patterns. The profiles describe correspondence with meta-analytic maps. CAP, coactivation pattern; HbO/HbR, oxygenated/deoxygenated hemoglobin.

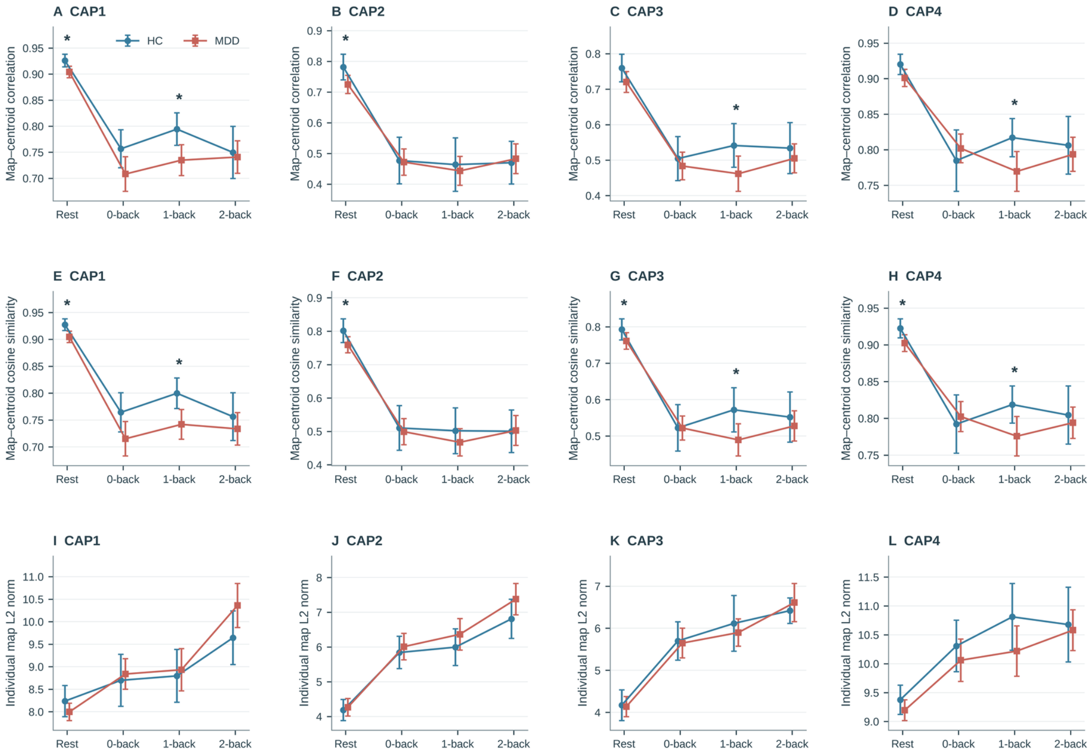


**Figure S5. Shape and amplitude of participant-specific joint HbO–HbR CAP maps.** (A–D) Map-to-centroid correlation, (E–H) map-to-centroid cosine similarity and (I–L) map L2 norm for CAP1–CAP4, respectively. Participant-specific maps were obtained by averaging each participant’s valid observations assigned to a CAP within a condition. Blue and coral denote healthy controls and major depressive disorder. Points and error bars show group means and 95% confidence intervals. Stars indicate age- and sex-adjusted HC3 between-group tests at each condition, corrected across CAPs within the corresponding metric/condition family. *$q < 0.05$, **$q < 0.01$ and ***$q < 0.001$ after Benjamini–Hochberg false discovery rate (FDR) correction. Similarity measures describe spatial shape, whereas the L2 norm describes amplitude magnitude. CAP, coactivation pattern.

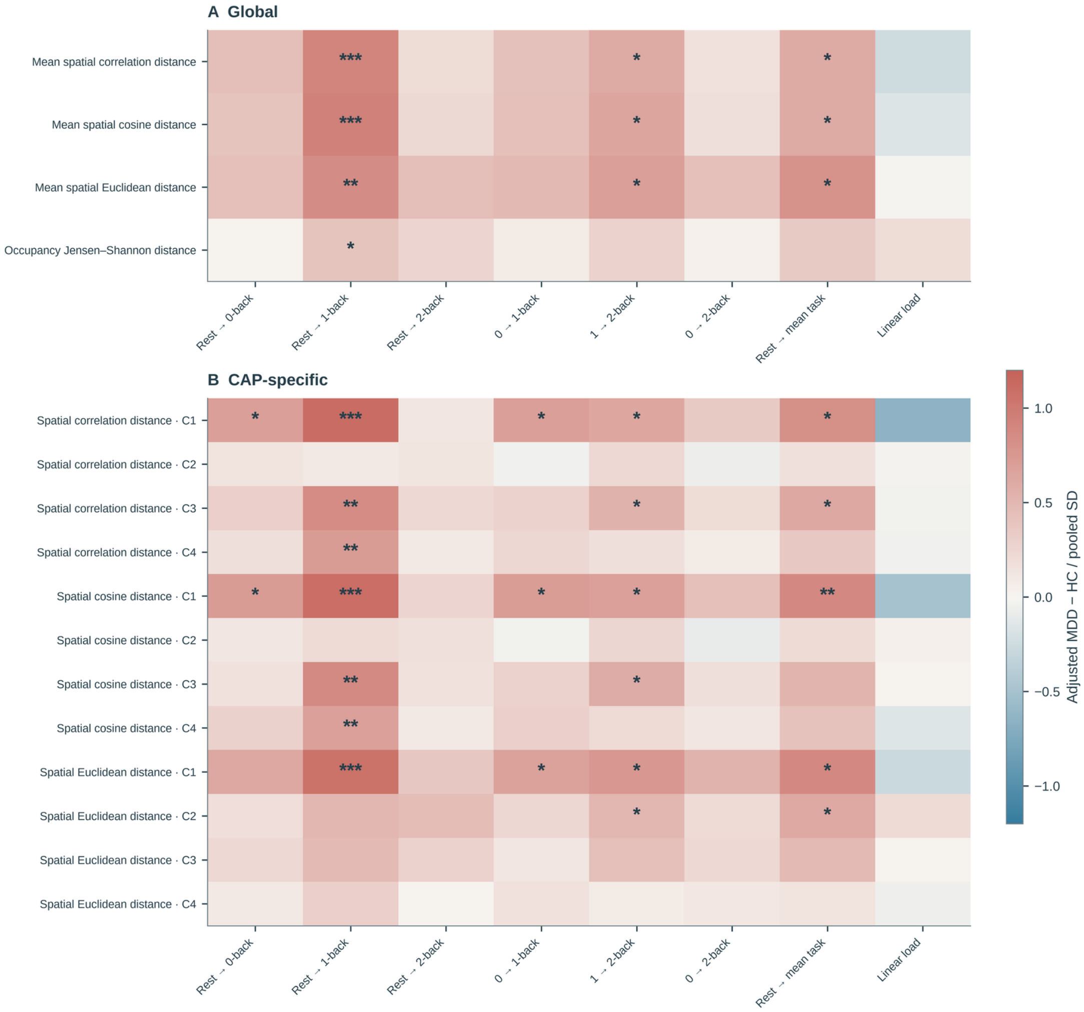


**Figure S6. Global and state-specific spatial reconfiguration of joint HbO–HbR CAPs.** (A, B) Heatmaps summarize global and CAP-specific changes, respectively, across the eight labeled condition and load contexts. Colors show age- and sex-adjusted MDD–HC coefficients divided by the pooled standard deviation. Global measures include mean spatial distances across states and changes in the occupancy distribution; CAP-specific measures quantify changes in individual state maps. Mean-task reconfiguration averages the three rest-to-load distances within participants, and linear load is half the difference between the rest-to-2-back and rest-to-0-back distances. Larger distances indicate greater reconfiguration. Stars retain FDR correction within the full metric/context families. *$q < 0.05$, **$q < 0.01$ and ***$q < 0.001$ after Benjamini–Hochberg false discovery rate (FDR) correction. HC, healthy controls; MDD, major depressive disorder; CAP, coactivation pattern.

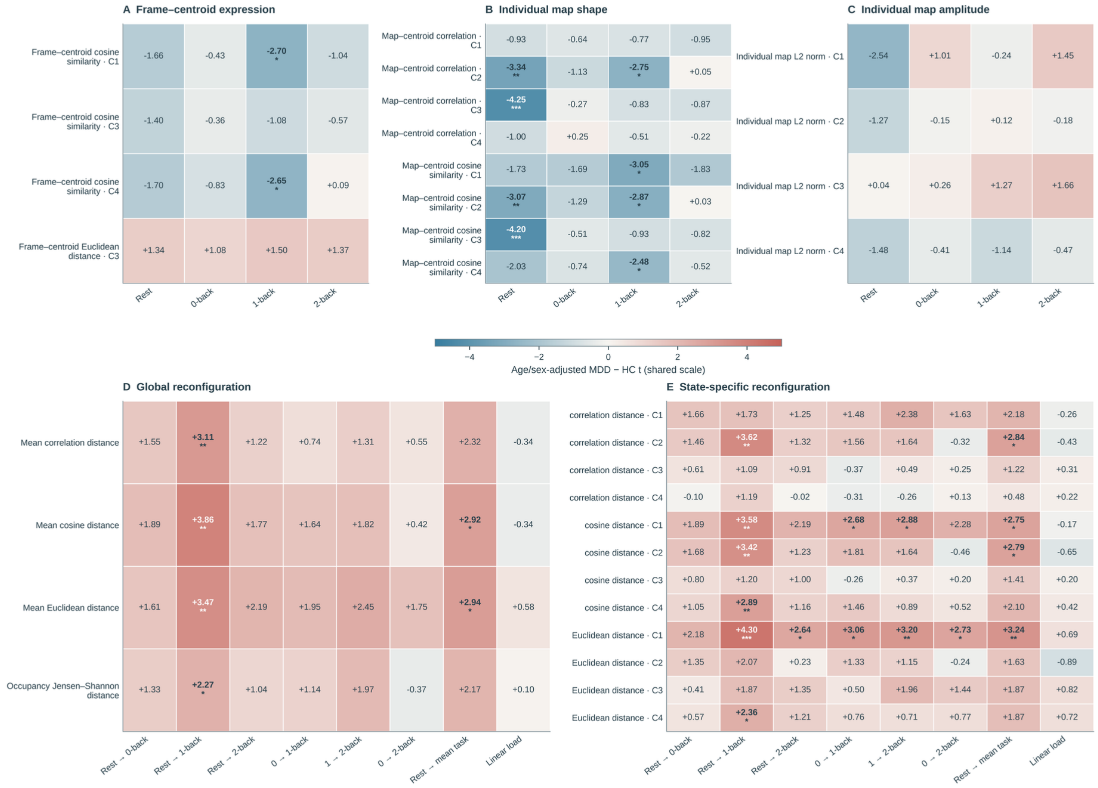


**Figure S7a. Spatial expression and reconfiguration of separately fitted HbO CAPs.** (A) Selected frame-to-centroid expression measures. (B, C) Correlation, cosine similarity and L2 norm of participant-specific CAP maps. (D) Global reconfiguration and (E) state-specific correlation, cosine and Euclidean distances across the labeled condition/load contexts. Colors and values show age- and sex-adjusted MDD–HC HC3 t statistics. Positive t indicates a larger metric in MDD; for distances, this denotes greater spatial reconfiguration. Grey cells indicate unavailable tests. Stars retain FDR correction across the complete metric/context families. *q $< 0.05$, **q $< 0.01$ and ***q $< 0.001$ after Benjamini–Hochberg false discovery rate (FDR) correction. CAPs were fitted independently using oxygenated hemoglobin (HbO); their numerical labels do not imply equivalence to joint-atlas CAPs. HC, healthy controls; MDD, major depressive disorder; CAP, coactivation pattern.

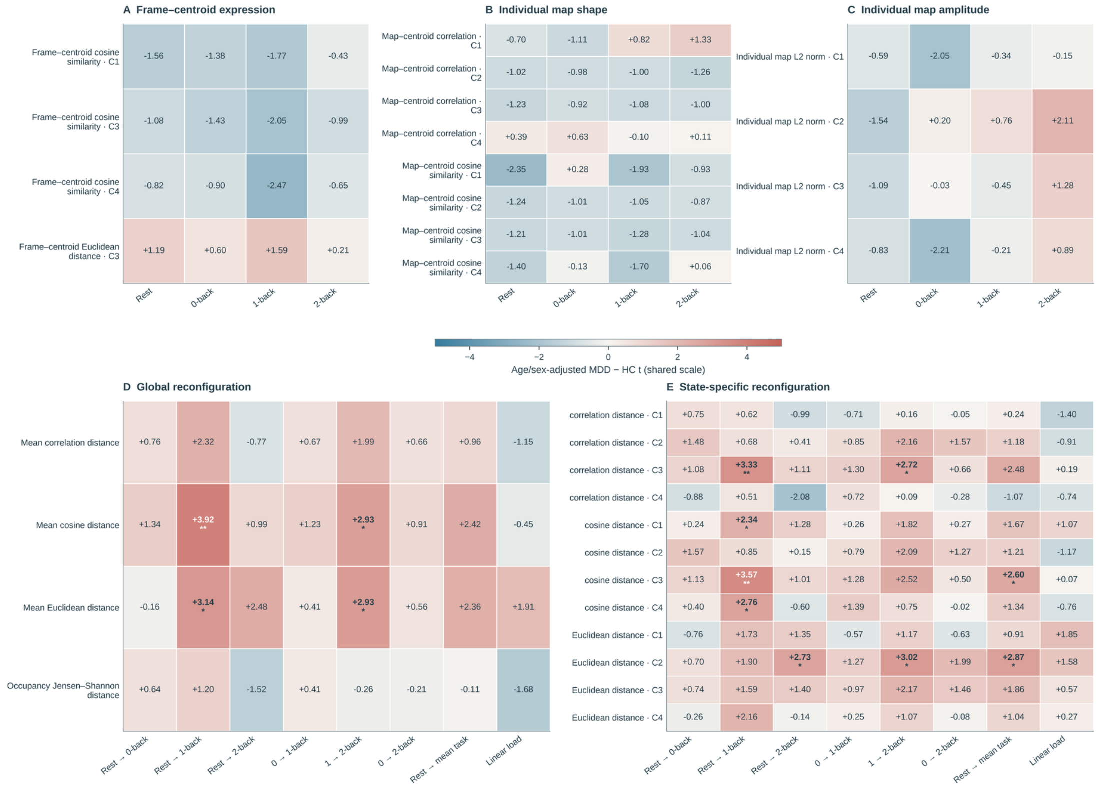


**Figure S7b. Spatial expression and reconfiguration of separately fitted HbR CAPs.** (A) Selected frame-to-centroid expression measures. (B, C) Correlation, cosine similarity and L2 norm of participant-specific CAP maps. (D) Global reconfiguration and (E) state-specific correlation, cosine and Euclidean distances across the labeled condition/load contexts. Colors and values show age- and sex-adjusted MDD–HC HC3 t statistics. Positive t indicates a larger metric in MDD; for distances, this denotes greater spatial reconfiguration. Grey cells indicate unavailable tests. Stars retain FDR correction across the complete metric/context families. *$q < 0.05$, **$q < 0.01$ and ***$q < 0.001$ after Benjamini–Hochberg false discovery rate (FDR) correction. CAPs were fitted independently using deoxygenated hemoglobin (HbR); their numerical labels do not imply equivalence to joint-atlas CAPs. HC, healthy controls; MDD, major depressive disorder; CAP, coactivation pattern.

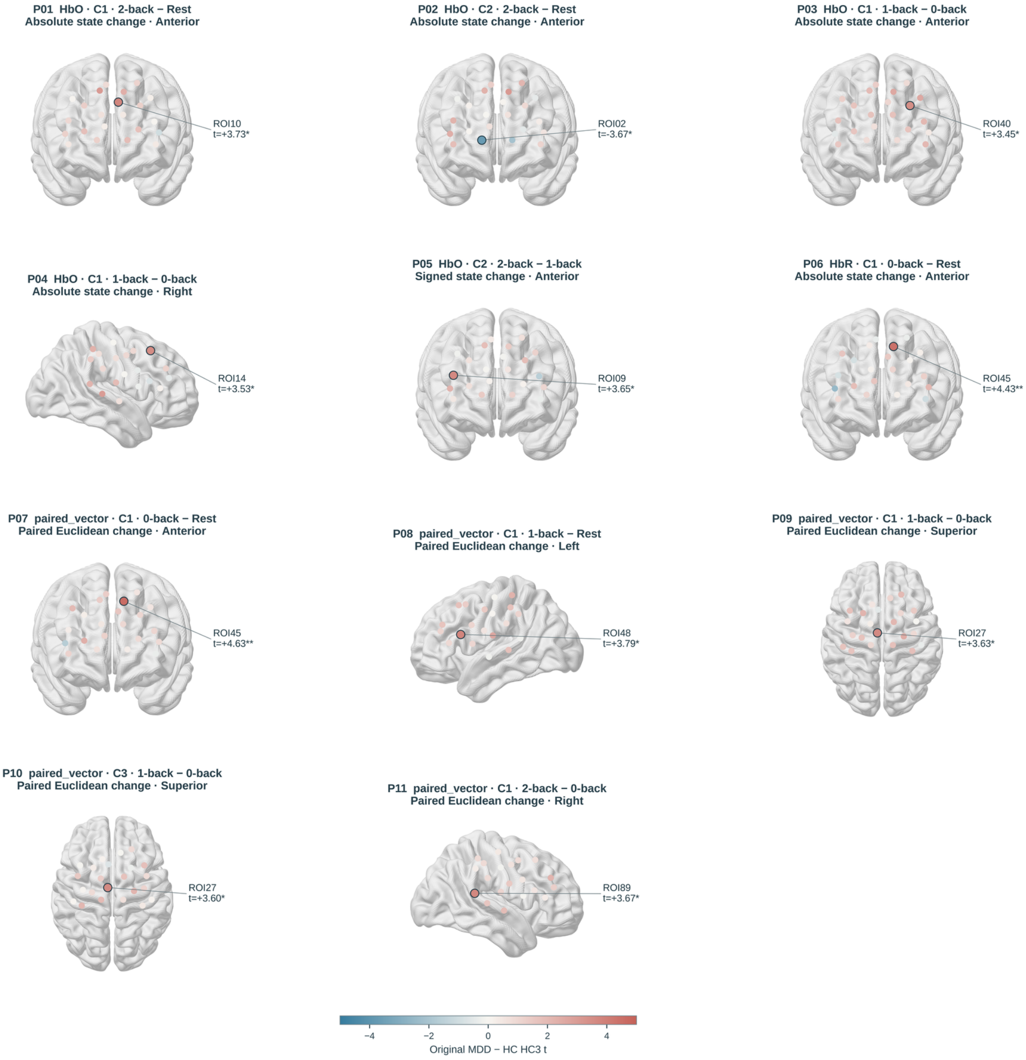


**Figure S8a. Channel-level group differences in CAP changes between conditions.** Panels P01–P11 show absolute or signed HbO/HbR changes and paired HbO–HbR Euclidean changes in participant-specific state maps between the labeled conditions. Channel markers are colored by age- and sex-adjusted MDD–HC HC3 t statistics on a common −5 to +5 scale. All estimable channels are colored; only channels surviving FDR correction within the full channel-level family are outlined and labeled with ROI identifier, t and significance. Grey markers indicate unavailable tests. Views are selected to display significant channels on the ICBM152 surface, and multiple views of the same contrast represent the same tests. Significance is confined to measured channels. *$q < 0.05$, **$q < 0.01$ and ***$q < 0.001$ after Benjamini–Hochberg false discovery rate (FDR) correction. HC, healthy controls; MDD, major depressive disorder; CAP, coactivation pattern; HbO/HbR, oxygenated/deoxygenated hemoglobin.

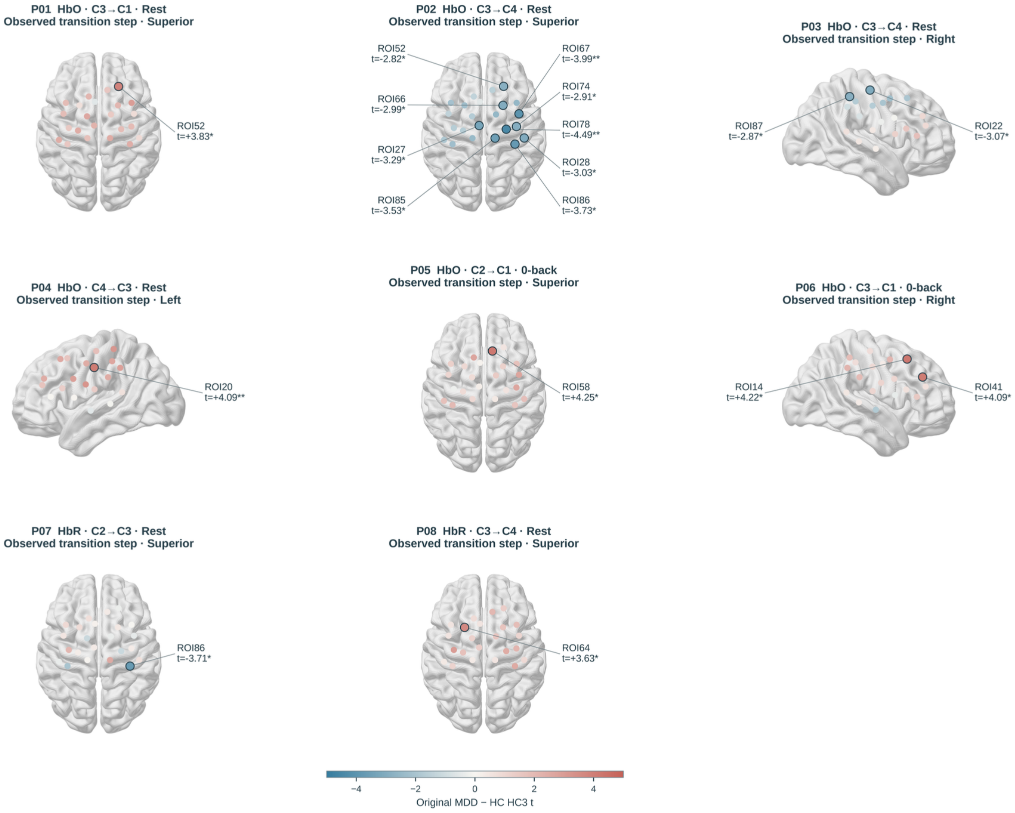


**Figure S8b. Channel-level group differences in observed CAP transition steps.** Panels P01–P08 show HbO or HbR signal changes between adjacent observed frames assigned to the indicated source and target CAPs. These transition-step amplitudes are distinct from transition probabilities. Channel markers are colored by age- and sex-adjusted MDD–HC HC3 t statistics on a common −5 to +5 scale. All estimable channels are colored; only channels surviving FDR correction within the full channel-level family are outlined and labeled with ROI identifier, t and significance. Grey markers indicate unavailable tests. Views are selected to display significant channels on the ICBM152 surface, and multiple views of the same contrast represent the same tests. Significance is confined to measured channels. *$q < 0.05$, **$q < 0.01$ and ***$q < 0.001$ after Benjamini–Hochberg false discovery rate (FDR) correction. HC, healthy controls; MDD, major depressive disorder; CAP, coactivation pattern; HbO/HbR, oxygenated/deoxygenated hemoglobin.

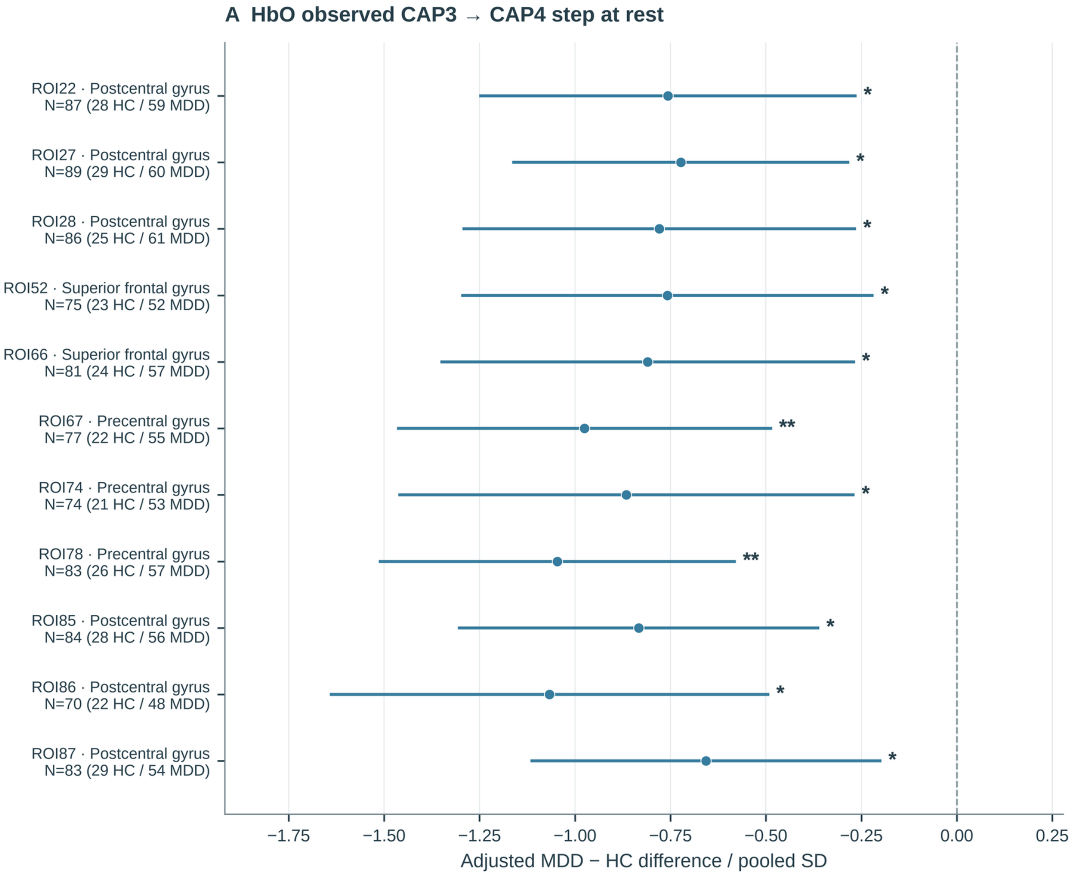


**Figure S9. Channel-level effects for the resting HbO transition step from CAP3 to CAP4.** Points and horizontal intervals show age- and sex-adjusted MDD–HC coefficients and HC3 95% confidence intervals, divided by the pooled raw standard deviation. The 11 channels shown survived FDR correction across the eligible channels in this transition/context family. Labels identify the anatomical region, channel and available sample size. Positive coefficients indicate a larger observed HbO signal step in MDD. The endpoint is the mean signal difference between adjacent frames assigned to CAP3 and CAP4, rather than a transition probability or a between-condition map distance. Corresponding cortical locations are shown in Figure S8b. HC, healthy controls; MDD, major depressive disorder; CAP, coactivation pattern; HbO, oxygenated hemoglobin.

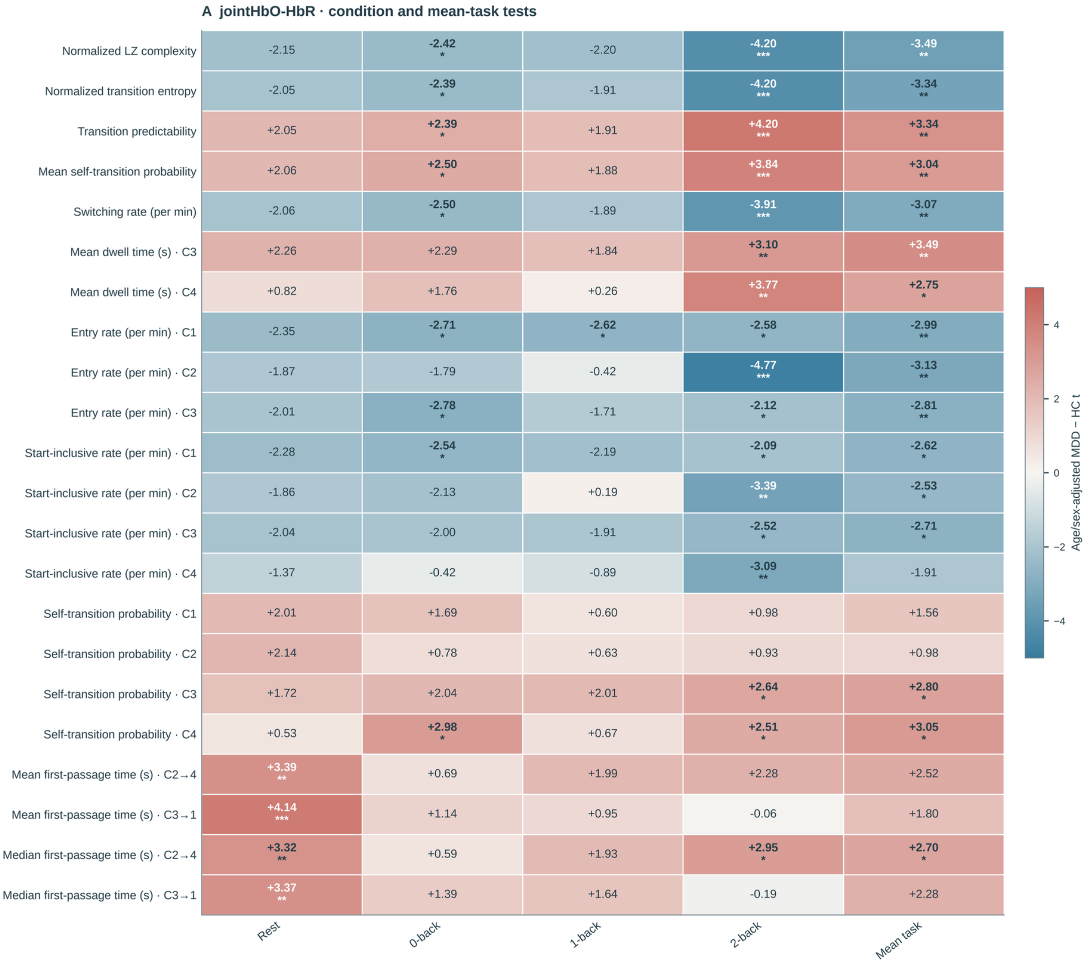


**Figure S10a. Temporal dynamics of joint HbO–HbR CAPs across conditions.** Rows identify the selected temporal metrics, CAPs or directed paths from the joint HbO–HbR atlas. Columns show resting state, 0-back, 1-back, 2-back and the within-participant equal-weight mean across the three task loads. Cell colors and numbers represent age- and sex-adjusted MDD–HC HC3 t statistics. Positive values indicate larger metrics or contrasts in MDD; grey cells denote unavailable or degenerate tests. Significant and nonsignificant tests are retained. Stars use the original complete endpoint families, including target-state families for directed measures. *$q < 0.05$, **$q < 0.01$ and ***$q < 0.001$ after Benjamini–Hochberg false discovery rate (FDR) correction. HC, healthy controls; MDD, major depressive disorder; CAP, coactivation pattern.

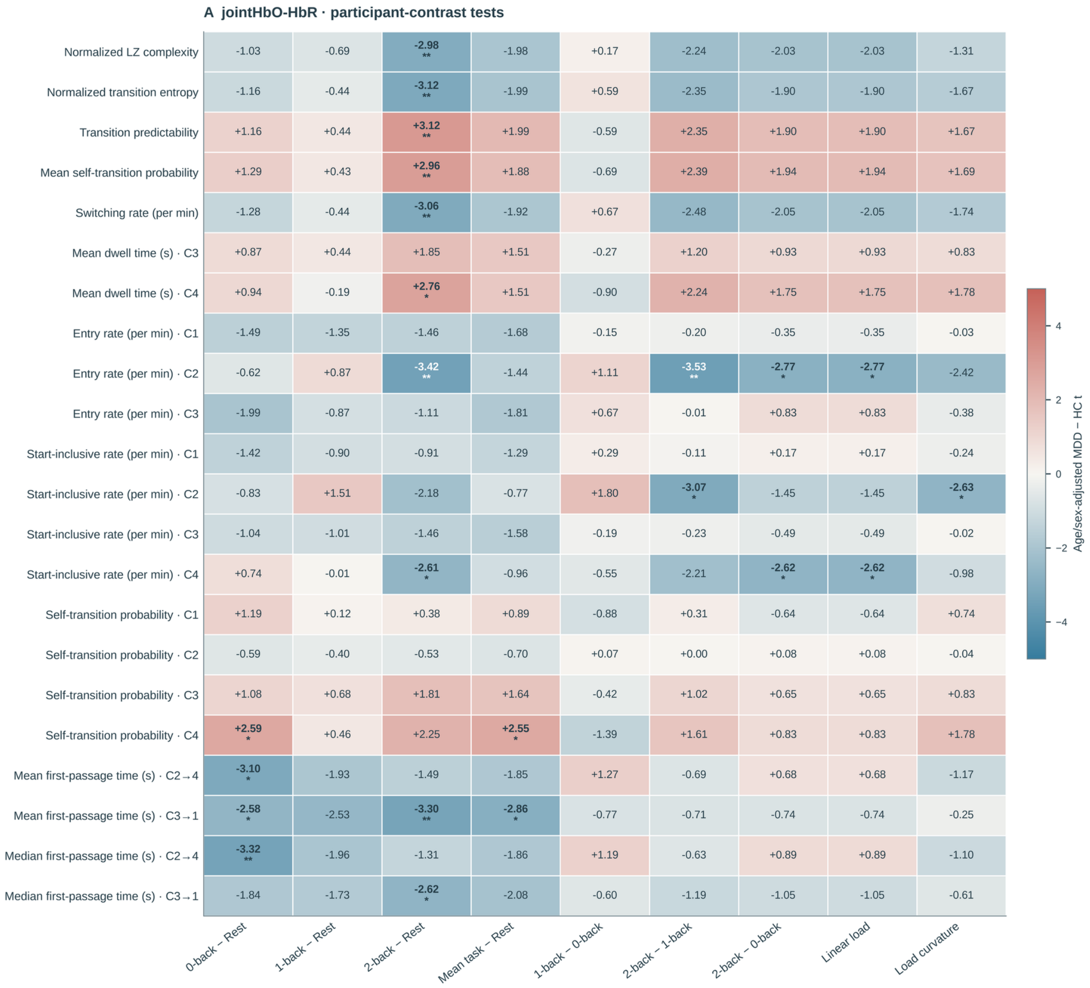


**Figure S10b. Group differences in temporal CAP responses to task conditions and load.** Rows identify the selected temporal metrics, CAPs or directed paths from the joint HbO–HbR atlas. Columns show group differences in participant-level task–rest, pairwise load, linear-load and load-curvature contrasts. Mean task is the equal-weight mean across all three loads; linear load is (2-back − 0-back)/2 and load curvature is 2-back − 2 × 1-back + 0-back. Cell colors and numbers represent age- and sex-adjusted MDD–HC HC3 t statistics. Positive values indicate larger metrics or contrasts in MDD; grey cells denote unavailable or degenerate tests. Significant and nonsignificant tests are retained. Stars use the original complete endpoint families, including target-state families for directed measures. *$q < 0.05$, **$q < 0.01$ and ***$q < 0.001$ after Benjamini–Hochberg false discovery rate (FDR) correction. HC, healthy controls; MDD, major depressive disorder; CAP, coactivation pattern.

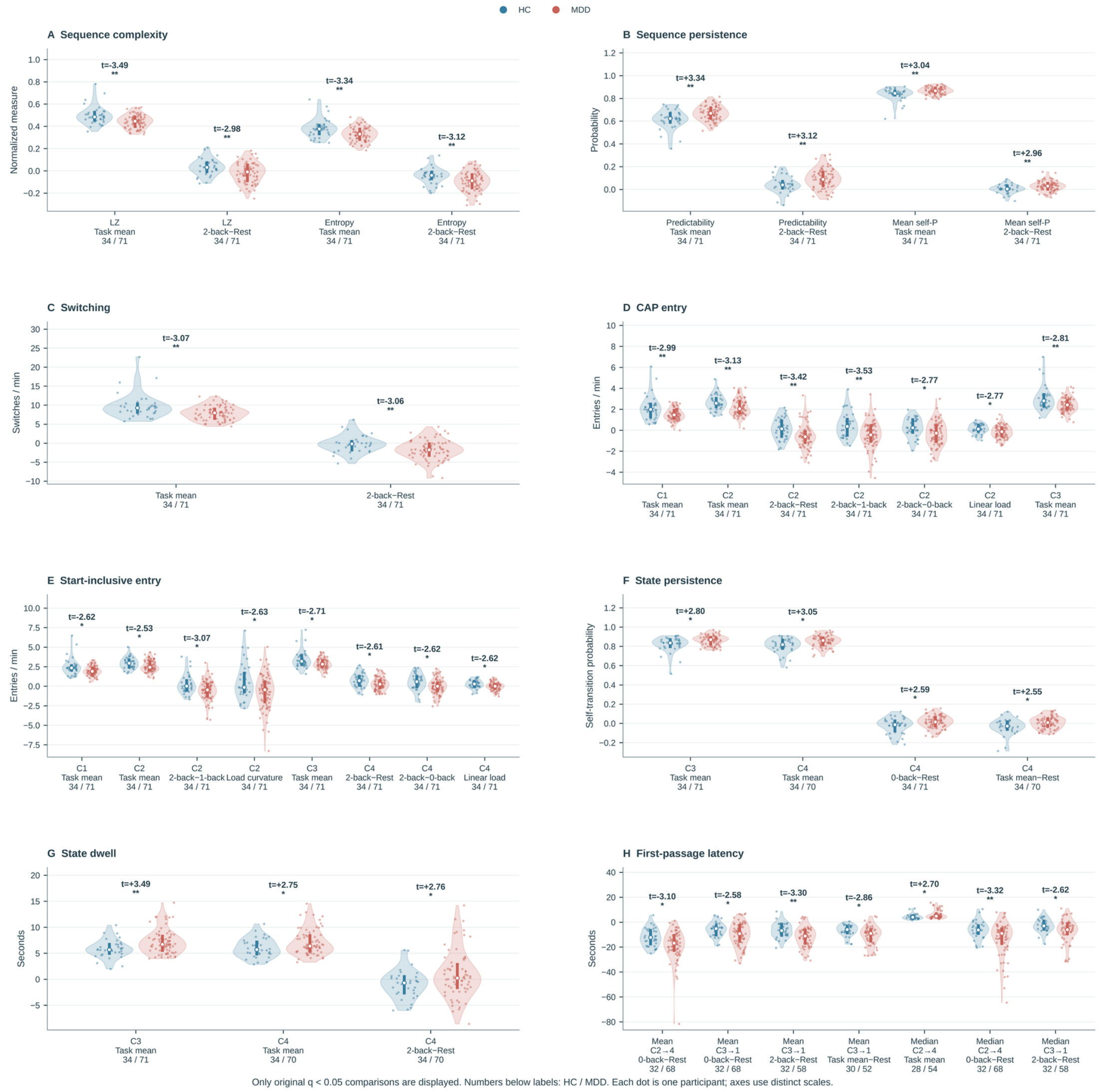


**Figure S11. Temporal group differences in mean-task values and within-participant contrasts.** (A–H) Sequence complexity, sequence persistence, switching, CAP entry, start-inclusive entry, state persistence, dwell time and first-passage latency, respectively. Each plotted observation is a participant’s equal-weight task mean or the condition contrast indicated below the axis. Blue denotes healthy controls (HC) and coral denotes major depressive disorder (MDD). Violin outlines show kernel-density estimates bounded by the observed range; dots represent participants, white markers indicate medians and thick segments indicate interquartile ranges. HC/MDD sample sizes are shown beneath each category. Printed t statistics are from age- and sex-adjusted HC3 group models. Only comparisons surviving their complete analysis-family FDR correction are displayed. *$q < 0.05$, **$q < 0.01$ and ***$q < 0.001$ after Benjamini–Hochberg false discovery rate (FDR) correction. Axes retain metric-specific units. CAP, coactivation pattern.

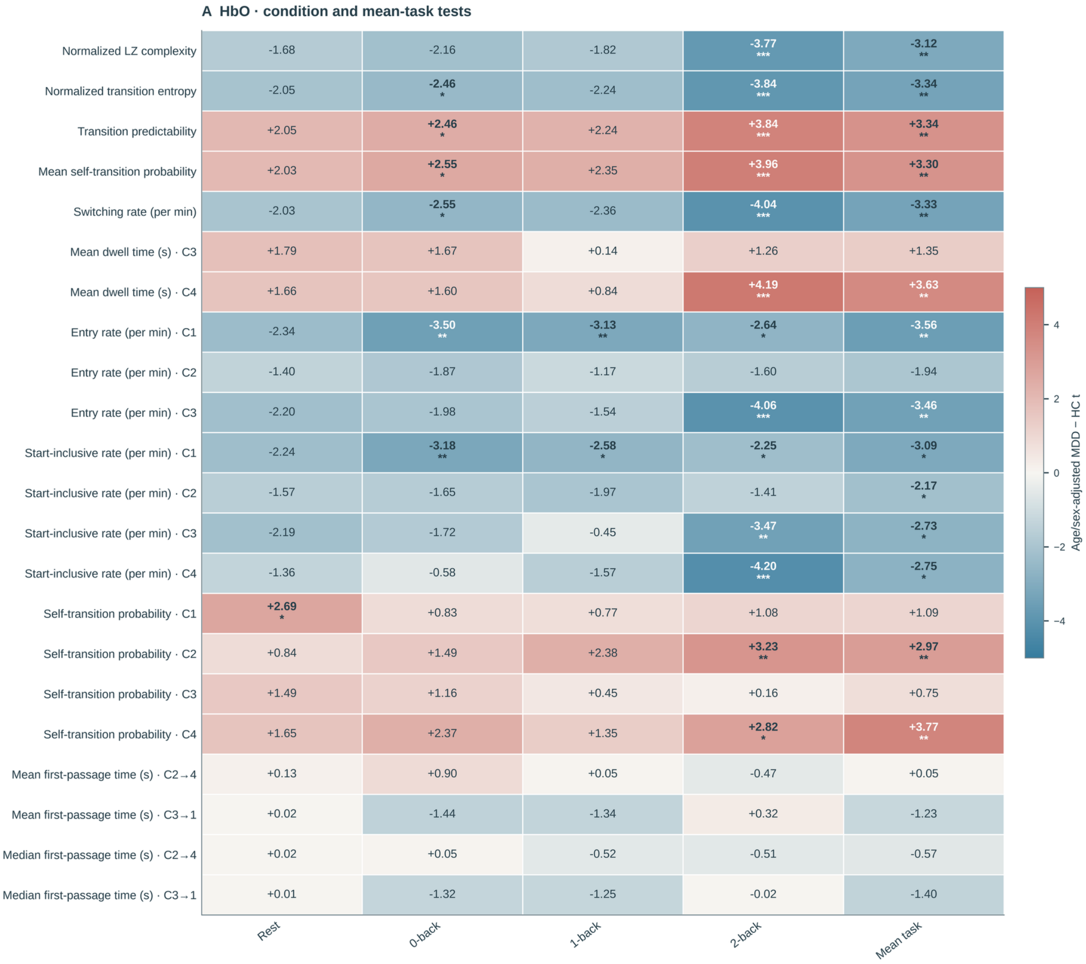


**Figure S12a (conditions). Temporal dynamics of separately fitted HbO CAPs across conditions.** Rows identify the selected temporal metrics, CAPs or directed paths from the HbO atlas. Columns show resting state, 0-back, 1-back, 2-back and the within-participant equal-weight mean across the three task loads. Cell colors and numbers represent age- and sex-adjusted MDD–HC HC3 t statistics. Positive values indicate larger metrics or contrasts in MDD; grey cells denote unavailable or degenerate tests. Significant and nonsignificant tests are retained. Stars use the original complete endpoint families, including target-state families for directed measures. *$q < 0.05$, **$q < 0.01$ and ***$q < 0.001$ after Benjamini–Hochberg false discovery rate (FDR) correction. CAP numbering is specific to the independently fitted HbO atlas. HC, healthy controls; MDD, major depressive disorder; CAP, coactivation pattern.

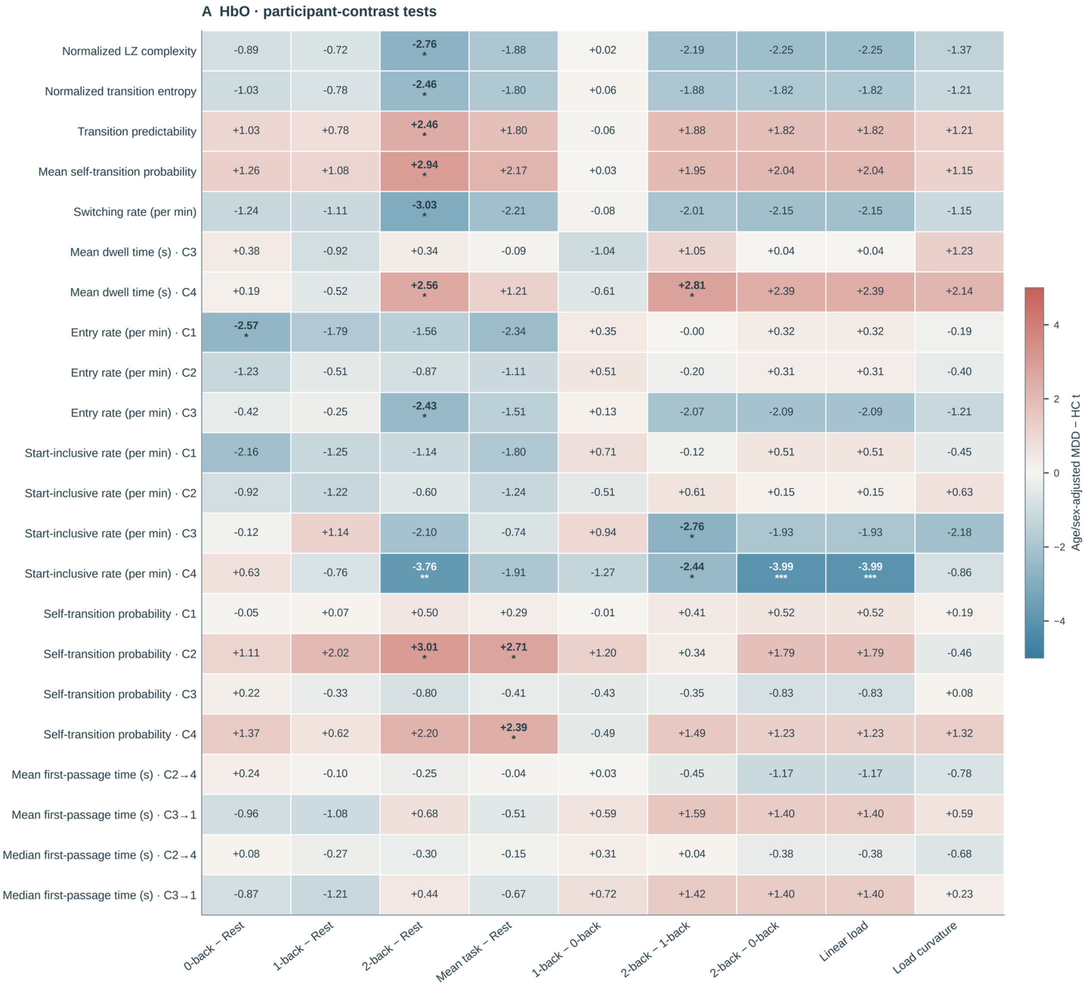


**Figure S12b (contrasts). Task and load contrasts of separately fitted HbO CAP dynamics.** Rows identify the selected temporal metrics, CAPs or directed paths from the HbO atlas. Columns show group differences in participant-level task–rest, pairwise load, linear-load and load-curvature contrasts. Mean task is the equal-weight mean across all three loads; linear load is (2-back − 0-back)/2 and load curvature is 2-back − 2 × 1-back + 0-back. Cell colors and numbers represent age- and sex-adjusted MDD–HC HC3 t statistics. Positive values indicate larger metrics or contrasts in MDD; grey cells denote unavailable or degenerate tests. Significant and nonsignificant tests are retained. Stars use the original complete endpoint families, including target-state families for directed measures. *$q < 0.05$, **$q < 0.01$ and ***$q < 0.001$ after Benjamini–Hochberg false discovery rate (FDR) correction. CAP numbering is specific to the independently fitted HbO atlas. HC, healthy controls; MDD, major depressive disorder; CAP, coactivation pattern.

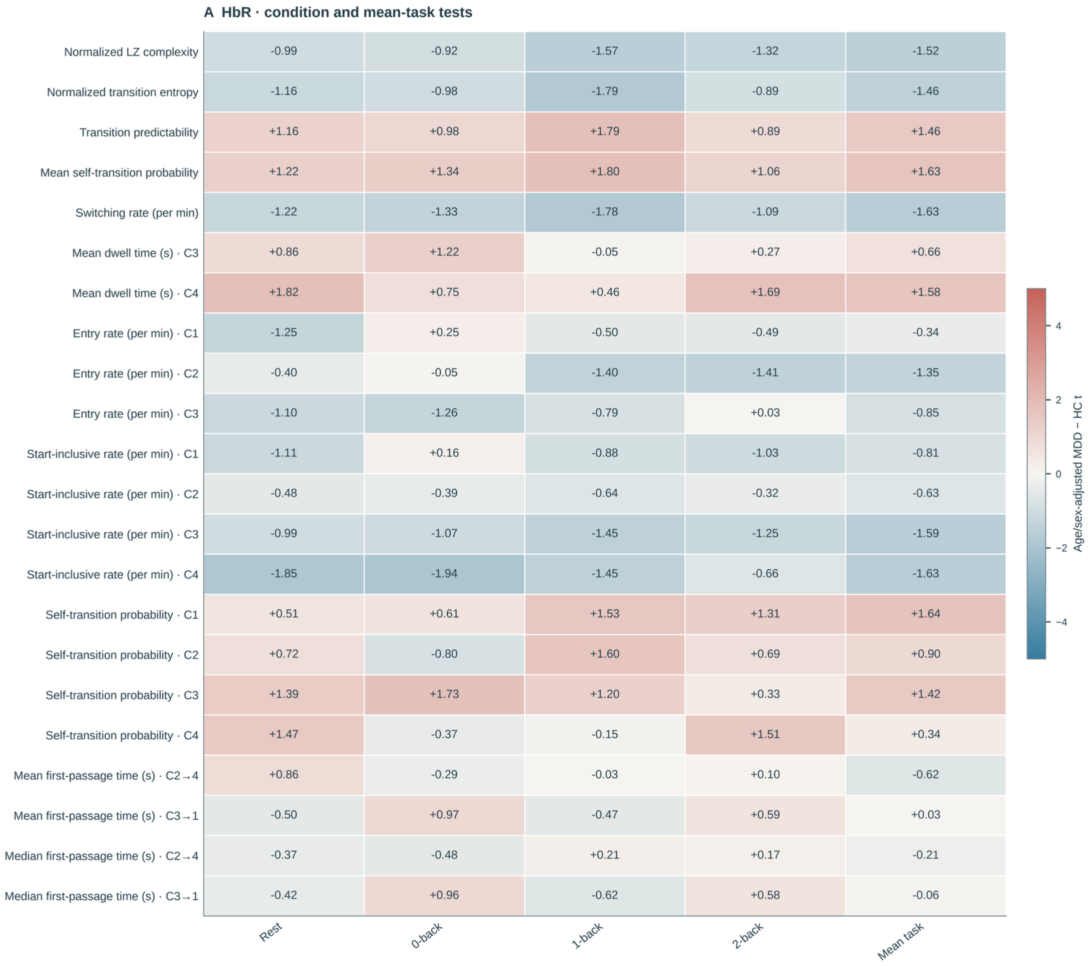



**Figure S12c (conditions). Temporal dynamics of separately fitted HbR CAPs across conditions.** Rows identify the selected temporal metrics, CAPs or directed paths from the HbR atlas. Columns show resting state, 0-back, 1-back, 2-back and the within-participant equal-weight mean across the three task loads. Cell colors and numbers represent age- and sex-adjusted MDD–HC HC3 t statistics. Positive values indicate larger metrics or contrasts in MDD; grey cells denote unavailable or degenerate tests. Significant and nonsignificant tests are retained. Stars use the original complete endpoint families, including target-state families for directed measures. *$q < 0.05$, **$q < 0.01$ and ***$q < 0.001$ after Benjamini–Hochberg false discovery rate (FDR) correction. CAP numbering is specific to the independently fitted HbR atlas. HC, healthy controls; MDD, major depressive disorder; CAP, coactivation pattern.

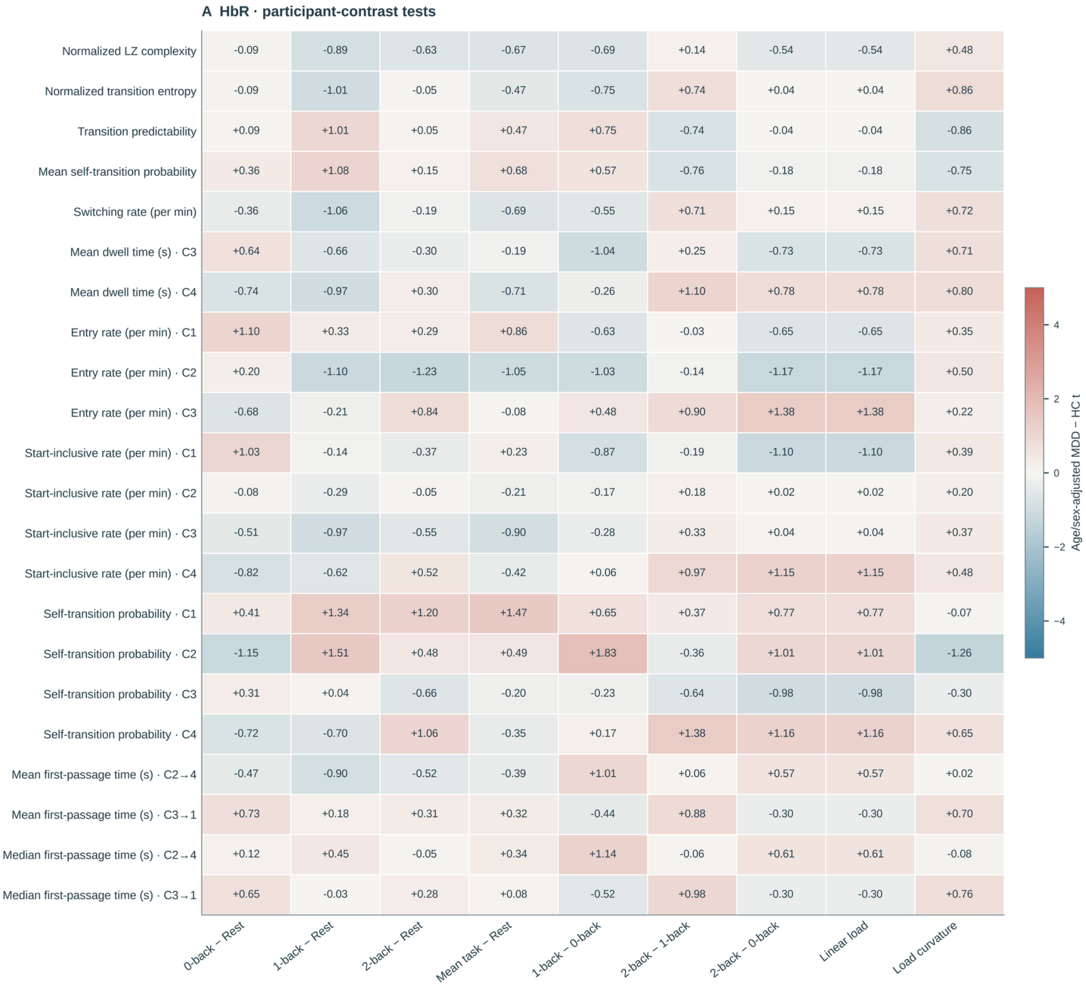


**Figure S12d (contrasts). Task and load contrasts of separately fitted HbR CAP dynamics.** Rows identify the selected temporal metrics, CAPs or directed paths from the HbR atlas. Columns show group differences in participant-level task–rest, pairwise load, linear-load and load-curvature contrasts. Mean task is the equal-weight mean across all three loads; linear load is (2-back − 0-back)/2 and load curvature is 2-back − 2 × 1-back + 0-back. Cell colors and numbers represent age- and sex-adjusted MDD–HC HC3 t statistics. Positive values indicate larger metrics or contrasts in MDD; grey cells denote unavailable or degenerate tests. Significant and nonsignificant tests are retained. Stars use the original complete endpoint families, including target-state families for directed measures. *$q < 0.05$, **$q < 0.01$ and ***$q < 0.001$ after Benjamini–Hochberg false discovery rate (FDR) correction. CAP numbering is specific to the independently fitted HbR atlas. HC, healthy controls; MDD, major depressive disorder; CAP, coactivation pattern.

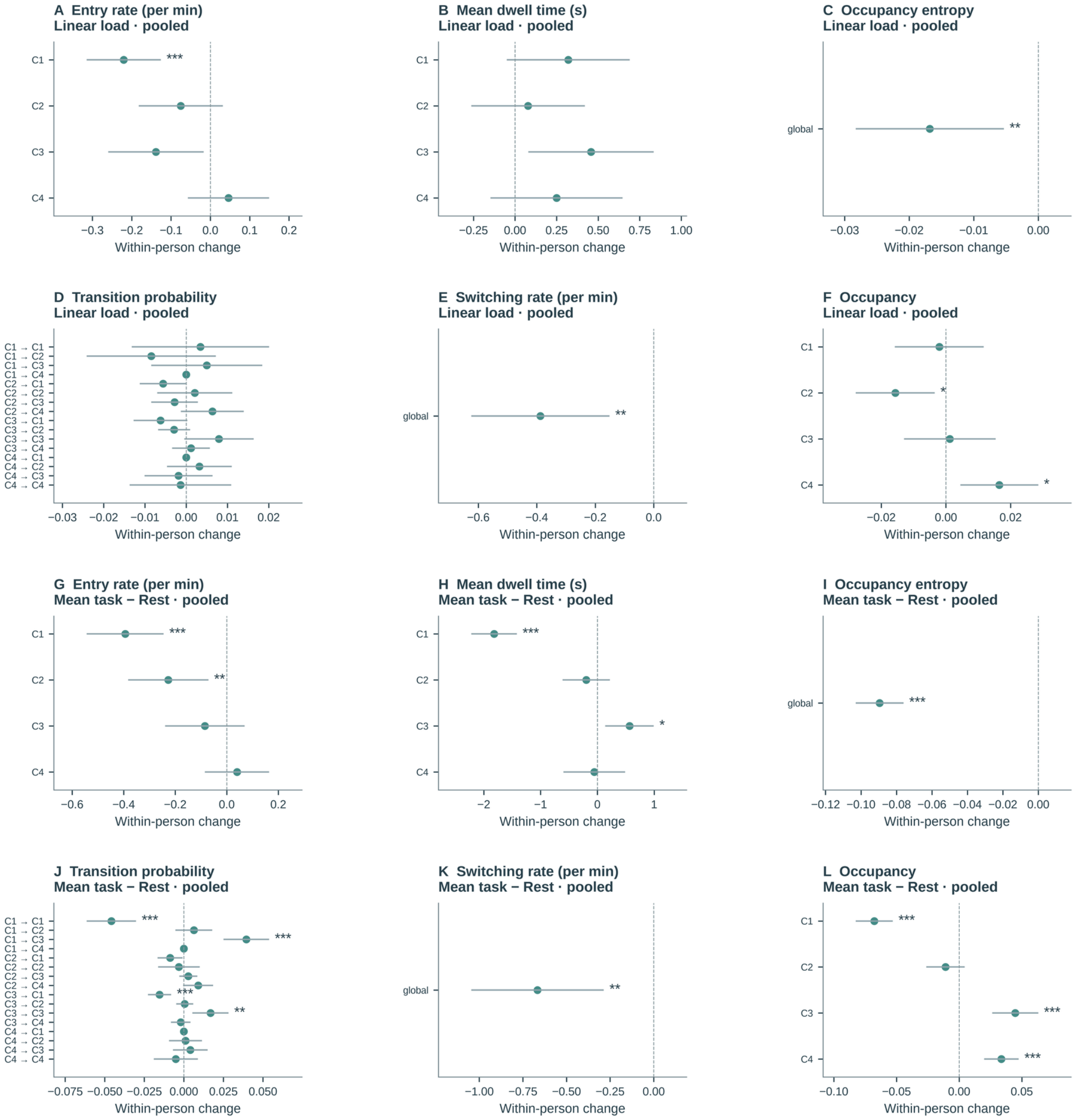


**Figure S13. Within-participant changes in CAP dynamics with task load and task engagement.** (A–F) Linear load effects and (G–L) mean-task-minus-rest effects in the pooled sample of healthy controls and participants with major depressive disorder. Within each set, panels show entry rate, mean dwell time, occupancy entropy, transition probability, switching rate and occupancy. Linear load equals (2-back − 0-back)/2; mean task is the equal-weight mean of all three task loads within a participant. Points and intervals show mean paired changes and 95% confidence intervals. Tests assess whether the paired change differs from zero and do not compare diagnostic groups. Stars retain correction within the corresponding complete paired-test families. *$q < 0.05$, **$q < 0.01$ and ***$q < 0.001$ after Benjamini–Hochberg false discovery rate (FDR) correction. CAP, coactivation pattern.

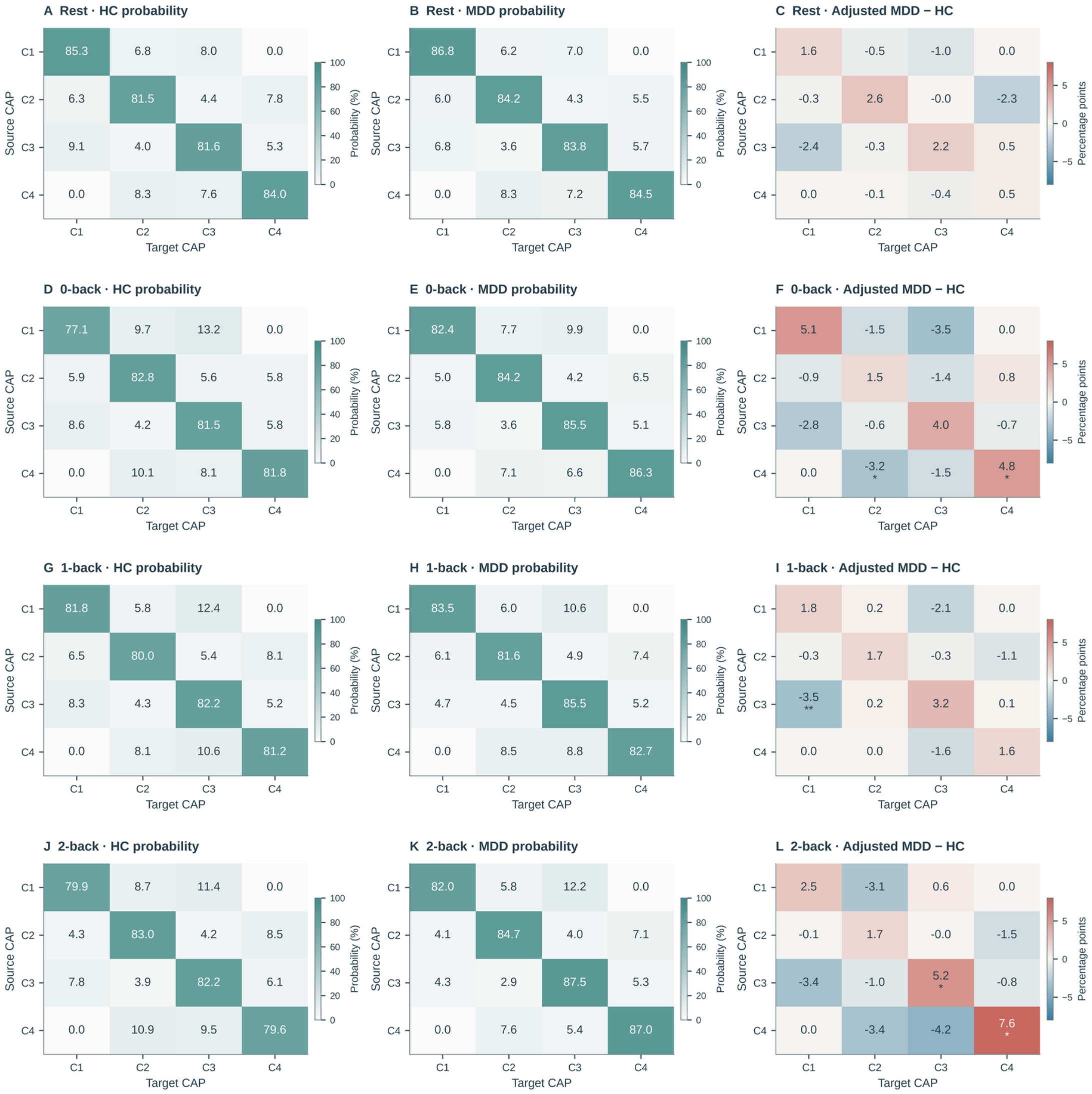


**Figure S14. Transition-probability matrices of joint HbO–HbR CAPs.** Rows of panels correspond to rest (A–C), 0-back (D–F), 1-back (G–I) and 2-back (J–L). The first two columns show raw mean transition probabilities in healthy controls (HC) and major depressive disorder (MDD), expressed as percentages. The third column shows age- and sex-adjusted MDD–HC differences in percentage points. Matrix rows and columns identify source and target CAPs; all directed paths and self-transitions are retained. Stars apply only to adjusted group differences and use FDR correction across eligible target states within each source-state/condition family. *$q < 0.05$, **$q < 0.01$ and ***$q < 0.001$ after Benjamini–Hochberg false discovery rate (FDR) correction. CAP, coactivation pattern.

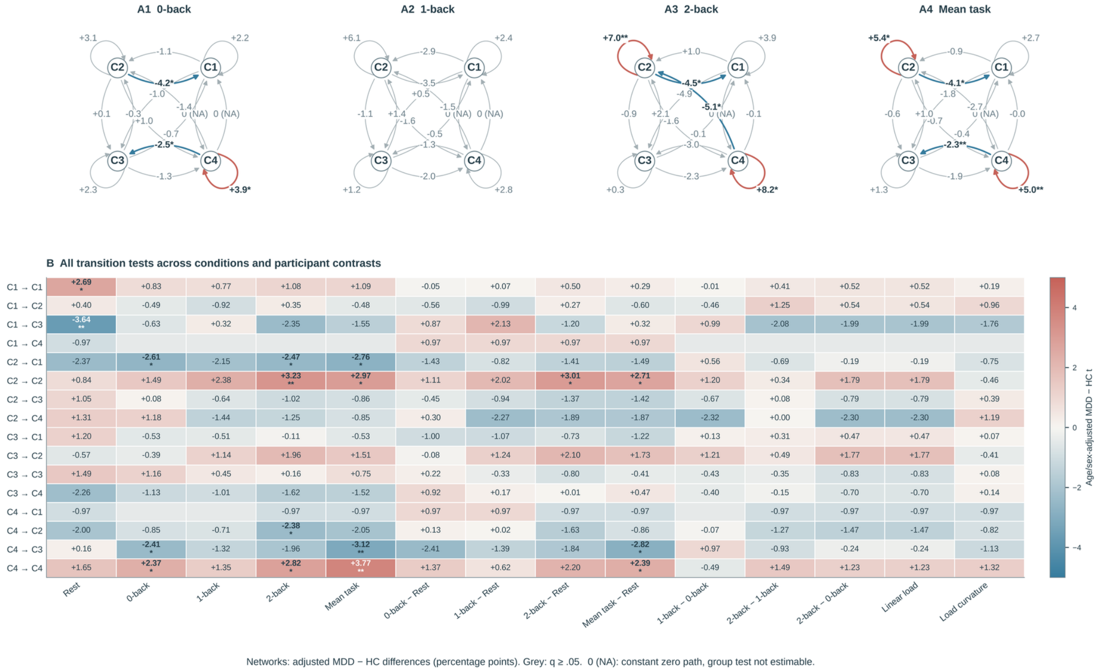


**Figure S15a. Directed transitions between separately fitted HbO CAPs.** (A1–A4) Directed transition networks for 0-back, 1-back, 2-back and mean task, respectively. Edge labels show age- and sex-adjusted MDD–HC differences in percentage points; coral and blue indicate significant increases and decreases, and grey indicates nonsignificant paths. Self-transitions are included. The label 0 (NA), where present, denotes an unavailable test for a constant-zero path. (B) HC3 t statistics for all source–target pairs across condition-specific tests and participant-level contrasts. Grey cells indicate unavailable tests. Mean task averages all three loads within participants. FDR correction was applied across eligible target states within each source-CAP/metric/context family. *$q < 0.05$, **$q < 0.01$ and ***$q < 0.001$ after Benjamini–Hochberg false discovery rate (FDR) correction. State labels belong to the independently fitted HbO atlas. HC, healthy controls; MDD, major depressive disorder; CAP, coactivation pattern.

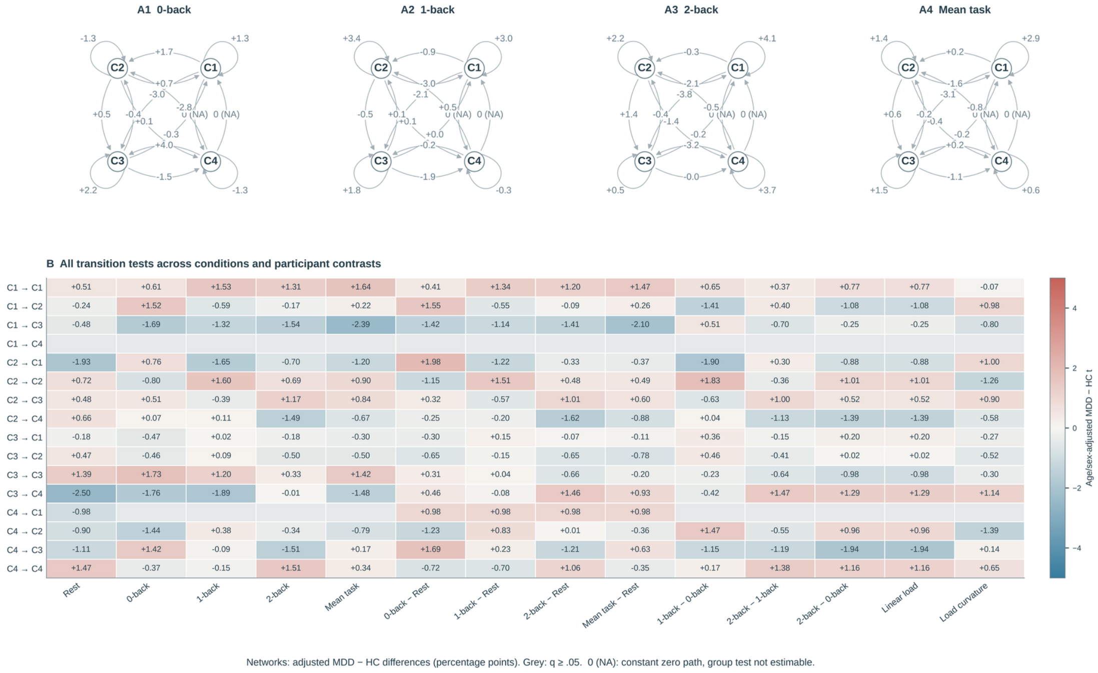


**B All transition tests across conditions and participant contrasts**

| | Rest | 0-back | 1-back | 2-back | Mean task | 0-back − Rest | 1-back − Rest | 2-back − Rest | Mean task − Rest | 1-back − 0-back | 2-back − 1-back | 2-back − 0-back | Linear load | Load curvature |
|---|---|---|---|---|---|---|---|---|---|---|---|---|---|---|
| C1 → C1 | +0.51 | +0.61 | +1.53 | +1.31 | +1.64 | +0.41 | +1.34 | +1.20 | +1.47 | +0.65 | +0.37 | +0.77 | +0.77 | -0.07 |
| C1 → C2 | -0.24 | +1.52 | -0.59 | -0.17 | +0.22 | +1.55 | -0.55 | -0.09 | +0.26 | -1.41 | +0.40 | -1.08 | -1.08 | +0.98 |
| C1 → C3 | -0.48 | -1.69 | -1.32 | -1.54 | -2.39 | -1.42 | -1.14 | -1.41 | -2.10 | +0.51 | -0.70 | -0.25 | -0.25 | -0.80 |
| C1 → C4 | | | | | | | | | | | | | | |
| C2 → C1 | -1.93 | +0.76 | -1.65 | -0.70 | -1.20 | +1.98 | -1.22 | -0.33 | -0.37 | -1.90 | +0.30 | -0.88 | -0.88 | +1.00 |
| C2 → C2 | +0.72 | -0.80 | +1.60 | +0.69 | +0.90 | -1.15 | +1.51 | +0.48 | +0.49 | +1.83 | -0.36 | +1.01 | +1.01 | -1.26 |
| C2 → C3 | +0.48 | +0.51 | -0.39 | +1.17 | +0.84 | +0.32 | -0.57 | +1.01 | +0.60 | -0.63 | +1.00 | +0.52 | +0.52 | +0.90 |
| C2 → C4 | +0.66 | +0.07 | +0.11 | -1.49 | -0.67 | -0.25 | -0.20 | -1.62 | -0.88 | +0.04 | -1.13 | -1.39 | -1.39 | -0.58 |
| C3 → C1 | -0.18 | -0.47 | +0.02 | -0.18 | -0.30 | -0.30 | +0.15 | -0.07 | -0.11 | +0.36 | -0.15 | +0.20 | +0.20 | -0.27 |
| C3 → C2 | +0.47 | -0.46 | +0.09 | -0.50 | -0.50 | -0.65 | -0.15 | -0.65 | -0.78 | +0.46 | -0.41 | +0.02 | +0.02 | -0.52 |
| C3 → C3 | +1.39 | +1.73 | +1.20 | +0.33 | +1.42 | +0.31 | +0.04 | -0.66 | -0.20 | -0.23 | -0.64 | -0.98 | -0.98 | -0.30 |
| C3 → C4 | -2.50 | -1.76 | -1.89 | -0.01 | -1.48 | +0.46 | -0.08 | +1.46 | +0.93 | -0.42 | +1.47 | +1.29 | +1.29 | +1.14 |
| C4 → C1 | -0.98 | | | | | +0.98 | +0.98 | +0.98 | +0.98 | | | | | |
| C4 → C2 | -0.90 | -1.44 | +0.38 | -0.34 | -0.79 | -1.23 | +0.83 | +0.01 | -0.36 | +1.47 | -0.55 | +0.96 | +0.96 | -1.39 |
| C4 → C3 | -1.11 | +1.42 | -0.09 | -1.51 | +0.17 | +1.69 | +0.23 | -1.21 | +0.63 | -1.15 | -1.19 | -1.94 | -1.94 | +0.14 |
| C4 → C4 | +1.47 | -0.37 | -0.15 | +1.51 | +0.34 | -0.72 | -0.70 | +1.06 | -0.35 | +0.17 | +1.38 | +1.16 | +1.16 | +0.65 |

Networks: adjusted MDD − HC differences (percentage points). Grey: $q \geq .05$. 0 (NA): constant zero path, group test not estimable.

**Figure S15b. Directed transitions between separately fitted HbR CAPs.** (A1–A4) Directed transition networks for 0-back, 1-back, 2-back and mean task, respectively. Edge labels show age- and sex-adjusted MDD–HC differences in percentage points; coral and blue indicate significant increases and decreases, and grey indicates nonsignificant paths. Self-transitions are included. The label 0 (NA), where present, denotes an unavailable test for a constant-zero path. (B) HC3 t statistics for all source–target pairs across condition-specific tests and participant-level contrasts. Grey cells indicate unavailable tests. Mean task averages all three loads within participants. FDR correction was applied across eligible target states within each source-CAP/metric/context family. *$q < 0.05$, **$q < 0.01$ and ***$q < 0.001$ after Benjamini–Hochberg false discovery rate (FDR) correction. State labels belong to the independently fitted HbR atlas. HC, healthy controls; MDD, major depressive disorder; CAP, coactivation pattern.

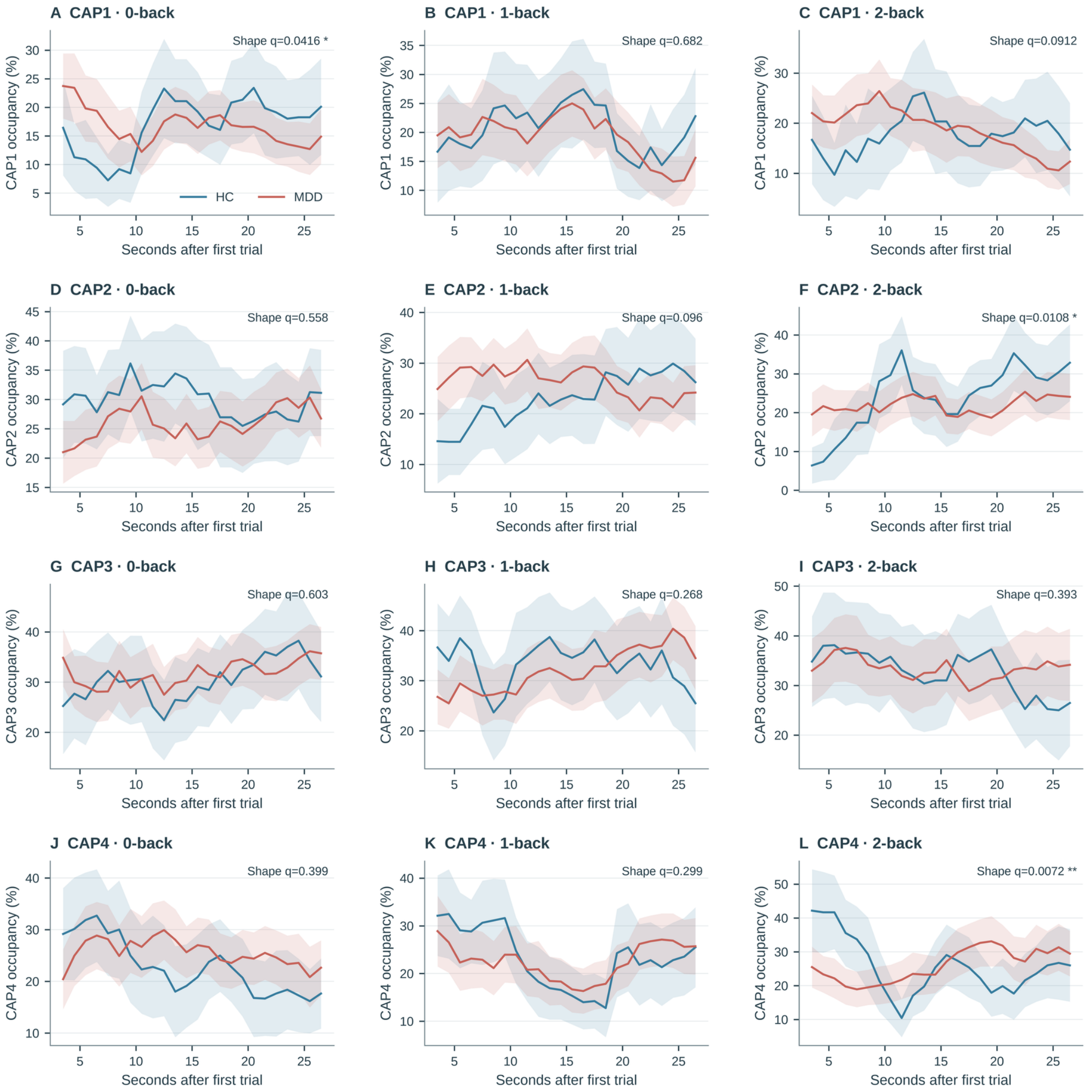


**Figure S16a. Joint CAP recruitment aligned to the first recorded trial.** Rows show CAP1–CAP4 and columns show 0-back, 1-back and 2-back. Blue and coral curves indicate participant means for healthy controls and major depressive disorder, with pointwise 95% confidence bands. The FirstTrial24 alignment covers 3–27 s after the first recorded trial in 24 one-second bins. Eligible blocks had a first trial 1–5 s and a last trial 28–36 s after the block trigger, with at least 27 s between them. Samples are plotted at bin centers. Panel q values assess the complete participant-demeaned trajectory using age- and sex-adjusted residual-curve permutations, with FDR correction across four CAPs within the fixed window and load. They do not denote significance at individual time bins. The two alignments summarize the same task recordings. CAP, coactivation pattern.

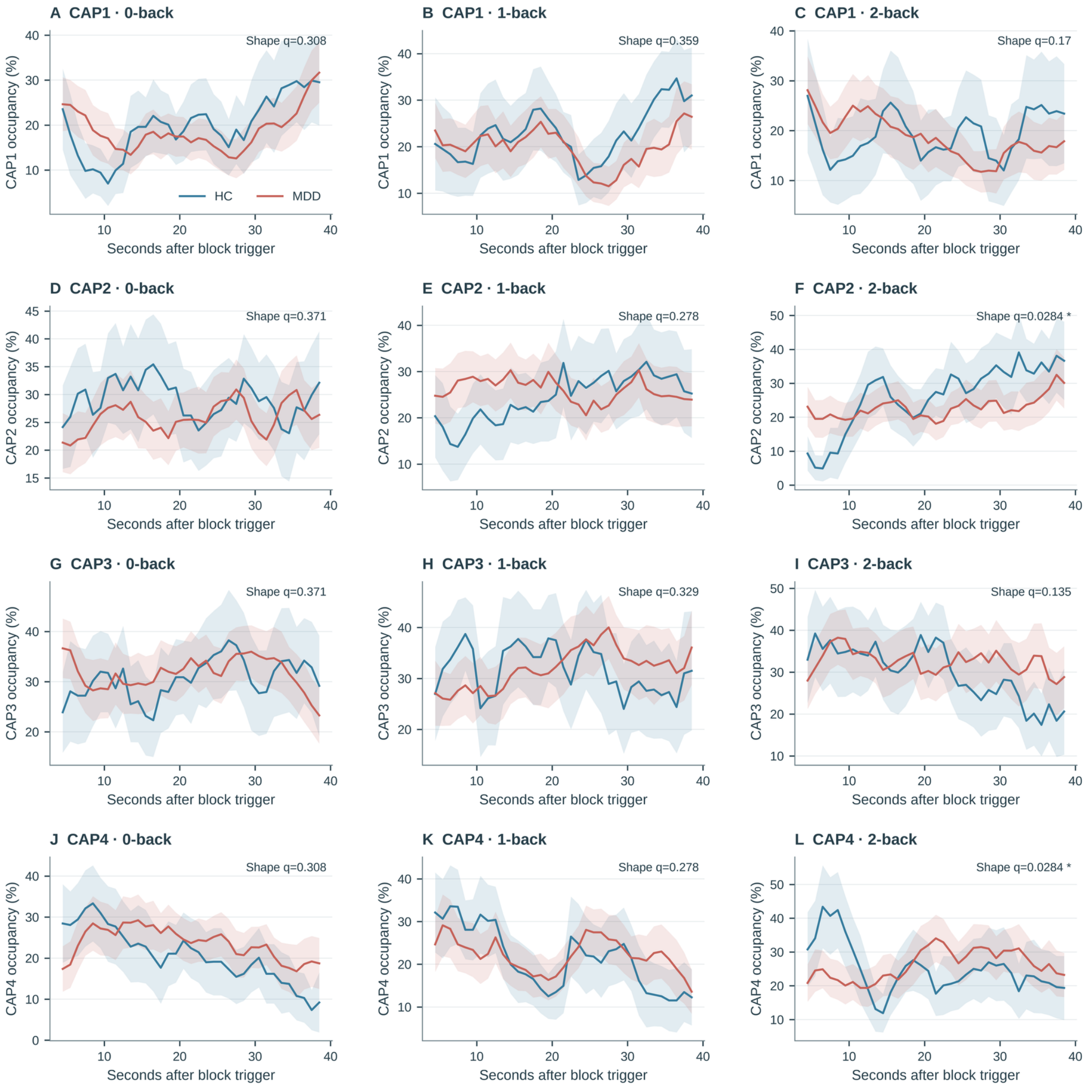


**Figure S16b. Joint CAP recruitment aligned to the block trigger.** Rows show CAP1–CAP4 and columns show 0-back, 1-back and 2-back. Blue and coral curves indicate participant means for healthy controls and major depressive disorder, with pointwise 95% confidence bands. The Trigger35 alignment covers 4–39 s after the block trigger in 35 one-second bins. Samples are plotted at bin centers. Panel q values assess the complete participant-demeaned trajectory using age- and sex-adjusted residual-curve permutations, with FDR correction across four CAPs within the fixed window and load. They do not denote significance at individual time bins. The two alignments summarize the same task recordings. CAP, coactivation pattern.

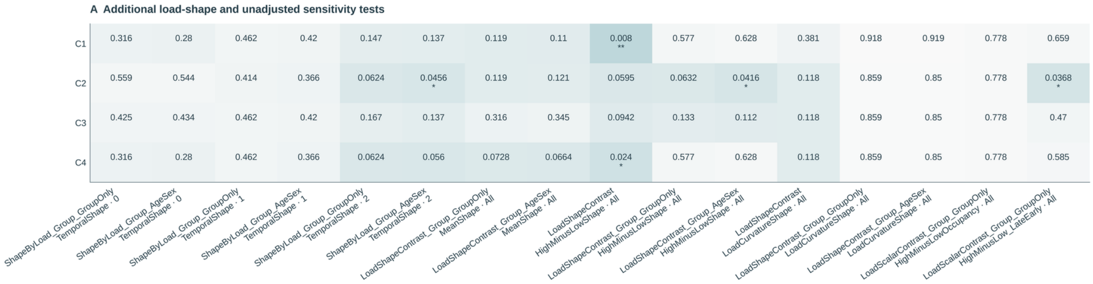


**Figure S16c. Load-related trajectory-shape tests and unadjusted task sensitivity analyses.** Cells display FDR q values and colors encode $-\log10(q)$. Rows identify joint CAPs, and columns distinguish within-participant high-minus-low-load trajectory-shape tests, age- and sex-adjusted group tests of load-dependent shape, and unadjusted group sensitivity tests of scalar load/phase contrasts. Trajectory-shape statistics quantify the magnitude of temporal differences without assigning a single direction of change. They are distinct from signed occupancy or phase changes in percentage points. Correction was applied across CAPs within the corresponding atlas/window/contrast/model family. *$q < 0.05$, **$q < 0.01$ and ***$q < 0.001$ after Benjamini–Hochberg false discovery rate (FDR) correction. CAP, coactivation pattern.

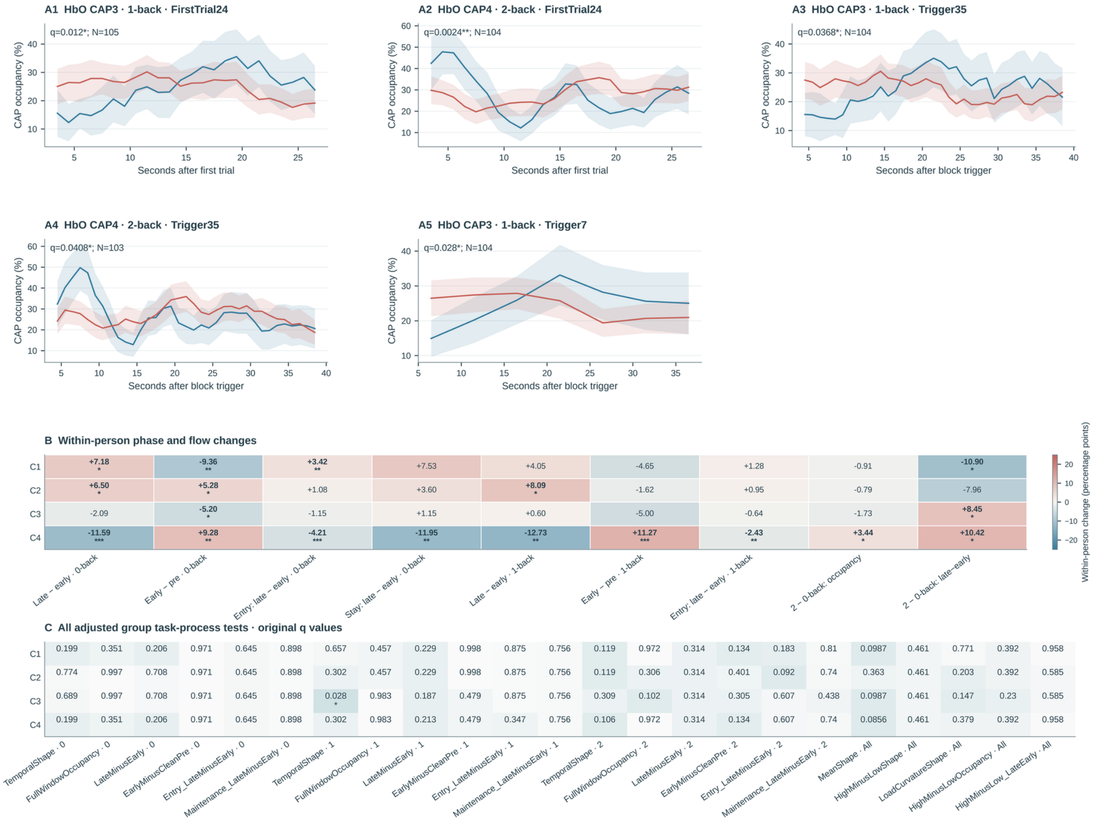


**B Within-person phase and flow changes**

| | Late − early · 0-back | Early − pre · 0-back | Entry: late − early · 0-back | Stay: late − early · 0-back | Late − early · 1-back | Early − pre · 1-back | Entry: late − early · 1-back | 2 − 0-back: occupancy | 2 − 0-back: late−early |
|---|---|---|---|---|---|---|---|---|---|
| C1 | +7.18 * | -9.36 ** | +3.42 ** | +7.53 | +4.05 | -4.65 | +1.28 | -0.91 | -10.90 * |
| C2 | +6.50 * | +5.28 * | +1.08 | +3.60 | +8.09 * | -1.62 | +0.95 | -0.79 | -7.96 |
| C3 | -2.09 | -5.20 * | -1.15 | +1.15 | +0.60 | -5.00 | -0.64 | -1.73 | +8.45 * |
| C4 | -11.59 *** | +9.28 ** | -4.21 *** | -11.95 ** | -12.73 ** | +11.27 *** | -2.43 ** | +3.44 * | +10.42 * |

**C All adjusted group task-process tests · original q values**

| | TemporalShape · 0 | FullWindowOccupancy · 0 | LateMinusEarly · 0 | EarlyMinusCleanPre · 0 | Entry_LateMinusEarly · 0 | Maintenance_LateMinusEarly · 0 | TemporalShape · 1 | FullWindowOccupancy · 1 | LateMinusEarly · 1 | EarlyMinusCleanPre · 1 | Entry_LateMinusEarly · 1 | Maintenance_LateMinusEarly · 1 |
|---|---|---|---|---|---|---|---|---|---|---|---|---|
| C1 | 0.199 | 0.351 | 0.206 | 0.971 | 0.645 | 0.898 | 0.657 | 0.457 | 0.229 | 0.998 | 0.875 | 0.756 |
| C2 | 0.774 | 0.997 | 0.708 | 0.971 | 0.645 | 0.898 | 0.302 | 0.457 | 0.229 | 0.998 | 0.875 | 0.756 |
| C3 | 0.689 | 0.997 | 0.708 | 0.971 | 0.645 | 0.898 | 0.028 * | 0.983 | 0.187 | 0.479 | 0.875 | 0.756 |
| C4 | 0.199 | 0.351 | 0.206 | 0.971 | 0.645 | 0.898 | 0.302 | 0.983 | 0.213 | 0.479 | 0.347 | 0.756 |

| | TemporalShape · 2 | FullWindowOccupancy · 2 | LateMinusEarly · 2 | EarlyMinusCleanPre · 2 | Entry_LateMinusEarly · 2 | Maintenance_LateMinusEarly · 2 | MeanShape · All | HighMinusLowShape · All | LoadCurvatureShape · All | HighMinusLowOccupancy · All | HighMinusLow_LateEarly · All |
|---|---|---|---|---|---|---|---|---|---|---|---|
| C1 | 0.119 | 0.972 | 0.314 | 0.134 | 0.183 | 0.81 | 0.0987 | 0.461 | 0.771 | 0.392 | 0.958 |
| C2 | 0.119 | 0.306 | 0.314 | 0.401 | 0.092 | 0.74 | 0.363 | 0.461 | 0.203 | 0.392 | 0.585 |
| C3 | 0.309 | 0.102 | 0.314 | 0.305 | 0.607 | 0.438 | 0.0987 | 0.461 | 0.147 | 0.23 | 0.585 |
| C4 | 0.106 | 0.972 | 0.314 | 0.134 | 0.607 | 0.74 | 0.0856 | 0.461 | 0.379 | 0.392 | 0.958 |

**Figure S17a. Task-locked recruitment and phase effects of separately fitted HbO CAPs.** (A) Significant trajectory-shape comparisons for the separately fitted HbO atlas. Blue and coral lines show raw healthy-control and major-depressive-disorder participant means with pointwise 95% confidence bands. FirstTrial24 covers 3–27 s after the first trial; Trigger35 covers 4–39 s after the block trigger; Trigger7 uses seven 5-s bins over the latter window. Group-shape q values are based on age- and sex-adjusted participant-demeaned trajectory tests. (B) Pooled within-participant phase and flow contrasts with at least one significant CAP, retaining all four states. Pre, early and late intervals are −5–0, 4–14 and 29–39 s relative to the trigger. (C) FDR q values for adjusted group task-process tests; color represents $-\log10(q)$, not effect direction. Stars retain the corresponding complete CAP families. *$q < 0.05$, **$q < 0.01$ and ***$q < 0.001$ after Benjamini–Hochberg false discovery rate (FDR) correction. CAP numbering is atlas-specific. CAP, coactivation pattern.

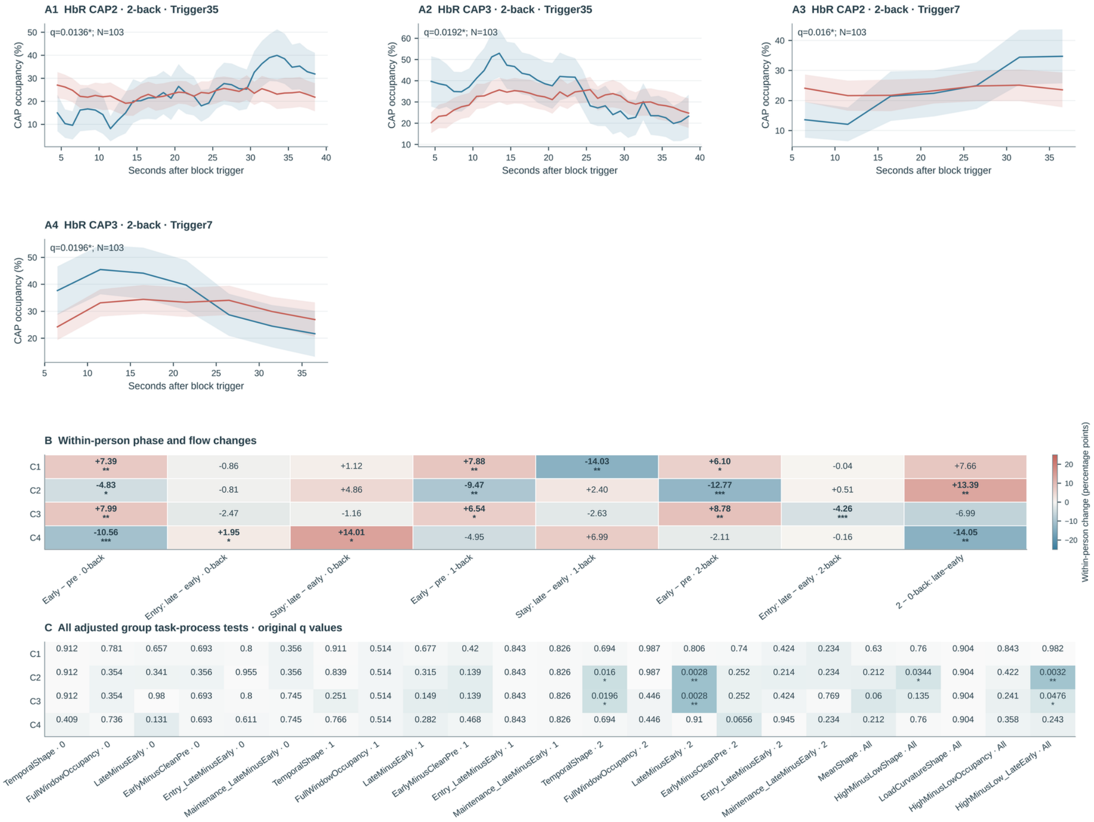


**Figure S17b. Task-locked recruitment and phase effects of separately fitted HbR CAPs.** (A) Significant trajectory-shape comparisons for the separately fitted HbR atlas. Blue and coral lines show raw healthy-control and major-depressive-disorder participant means with pointwise 95% confidence bands. FirstTrial24 covers 3–27 s after the first trial; Trigger35 covers 4–39 s after the block trigger; Trigger7 uses seven 5-s bins over the latter window. Group-shape q values are based on age- and sex-adjusted participant-demeaned trajectory tests. (B) Pooled within-participant phase and flow contrasts with at least one significant CAP, retaining all four states. Pre, early and late intervals are −5–0, 4–14 and 29–39 s relative to the trigger. (C) FDR q values for adjusted group task-process tests; color represents $-\log10(q)$, not effect direction. Stars retain the corresponding complete CAP families. *$q < 0.05$, **$q < 0.01$ and ***$q < 0.001$ after Benjamini–Hochberg false discovery rate (FDR) correction. CAP numbering is atlas-specific. CAP, coactivation pattern.

**A** **Associations of each composite with clinical scores**

Models adjust for age, sex, BMI, MetS and smoking

| | Temporal rigidity | | | | CAP2 recruitment | | | | Spatial reorganization | | | |
|---|---|---|---|---|---|---|---|---|---|---|---|---|
| **Clinical score** | **n** | **$\beta$** | **$\Delta R^2$ (%)** | **q** | **n** | **$\beta$** | **$\Delta R^2$ (%)** | **q** | **n** | **$\beta$** | **$\Delta R^2$ (%)** | **q** |
| Overall depression | 95 | **0.36*** | 12.3 | **<0.001** | 96 | **−0.39*** | 13.6 | **<0.001** | 57 | **0.40*** | 11.9 | **0.011** |
| Physiosomatic symptoms | 95 | **0.39*** | 13.8 | **<0.001** | 96 | **−0.39*** | 13.6 | **<0.001** | 57 | **0.35*** | 9.0 | **0.026** |
| Affective symptoms | 96 | **0.31*** | 8.8 | **0.002** | 97 | **−0.36*** | 11.5 | **0.003** | 58 | **0.48*** | 16.8 | **0.003** |
| Pure FibroFatigue | 99 | **0.39*** | 13.8 | **0.002** | 99 | **−0.38*** | 12.9 | **<0.001** | 60 | 0.25 | 4.4 | 0.094 |
| Cognitive-affective symptoms | 96 | 0.21 | 4.0 | 0.051 | 97 | **−0.28*** | 7.0 | **0.015** | 58 | **0.42*** | 12.7 | **0.023** |
| Illness recurrence | 96 | **0.19*** | 3.3 | **0.034** | 97 | **−0.35*** | 10.7 | **<0.001** | 58 | **0.39*** | 11.0 | **0.025** |
| Current suicidal ideation | 96 | **0.23*** | 4.9 | **0.042** | 97 | **−0.23*** | 4.8 | **0.042** | 58 | **0.35*** | 8.9 | **0.042** |
| Total suicidal behavior | 96 | **0.18*** | 3.1 | **0.042** | 97 | **−0.26*** | 5.9 | **0.042** | 58 | **0.33*** | 7.8 | **0.0495** |
| Neuroticism | 96 | **0.33*** | 10.0 | **0.001** | 96 | **−0.27*** | 6.4 | **0.008** | 58 | **0.37*** | 9.8 | **0.008** |
| Childhood sexual abuse | 99 | 0.22 | 4.4 | 0.077 | 99 | −0.19 | 3.3 | 0.111 | 60 | −0.04 | 0.1 | 0.753 |
| Four other adversities | 99 | 0.19 | 3.3 | 0.089 | 99 | −0.25 | 5.4 | 0.074 | 60 | 0.20 | 2.9 | 0.313 |
| Total childhood adversity | 99 | 0.20 | 3.8 | 0.077 | 99 | −0.24 | 5.1 | 0.074 | 60 | 0.20 | 2.9 | 0.313 |

**B** **Joint models of temporal and spatial organization**

* Within-family q < 0.05

| | Two temporal composites | | | | | Three composites on the spatial subset | | | | | |
|---|---|---|---|---|---|---|---|---|---|---|---|
| **Clinical score** | **n** | **Rigidity** | **CAP2** | **Joint $\Delta R^2$ (%)** | **Joint q** | **n** | **Rigidity** | **CAP2** | **Spatial** | **Joint $\Delta R^2$ (%)** | **Joint q** |
| Overall depression | 95 | **0.26*** | **−0.29*** | 18.9 | **<0.001** | 56 | 0.22 | −0.35 | 0.22 | 29.7 | **<0.001** |
| Physiosomatic symptoms | 95 | **0.28*** | −0.28 | 19.9 | **<0.001** | 56 | 0.29 | −0.29 | 0.16 | 28.2 | **<0.001** |
| Affective symptoms | 96 | 0.20 | −0.29 | 15.3 | **0.001** | 57 | 0.11 | −0.34 | 0.33 | 28.8 | **0.001** |
| Pure FibroFatigue | 98 | 0.28 | **−0.28*** | 19.6 | **<0.001** | 58 | 0.28 | −0.28 | 0.06 | 22.0 | **0.005** |
| Cognitive-affective symptoms | 96 | 0.12 | −0.25 | 8.8 | **0.028** | 57 | 0.03 | −0.24 | 0.33 | 17.9 | **0.043** |
| Illness recurrence | 96 | 0.07 | **−0.33*** | 11.6 | **0.002** | 57 | 0.08 | −0.34 | 0.24 | 21.9 | **0.009** |
| Current suicidal ideation | 96 | 0.16 | −0.19 | 7.6 | **0.027** | 57 | 0.19 | −0.27 | 0.21 | 21.1 | **0.021** |
| Total suicidal behavior | 96 | 0.10 | −0.23 | 7.1 | **0.021** | 57 | 0.14 | −0.30 | 0.18 | 18.9 | **0.021** |
| Neuroticism | 95 | **0.27*** | −0.17 | 12.2 | **0.002** | 56 | 0.21 | −0.10 | 0.29 | 16.9 | **0.011** |
| Childhood sexual abuse | 98 | 0.18 | −0.13 | 5.9 | 0.061 | 58 | 0.32 | −0.36 | −0.24 | 25.2 | **0.019** |
| Four other adversities | 98 | 0.12 | −0.21 | 7.0 | **0.021** | 58 | 0.12 | −0.37 | 0.08 | 18.9 | **0.008** |
| Total childhood adversity | 98 | 0.14 | −0.20 | 7.0 | **0.021** | 58 | 0.16 | −0.34 | 0.08 | 19.3 | **0.008** |

Cells show standardized $\beta$. Stars mark coefficient tests. Bold q values refer to the corresponding model test.

Sample sizes differ between models in B.

**C** **Cross-validated model performance in matched participants**

20 repeats of fivefold cross-validation

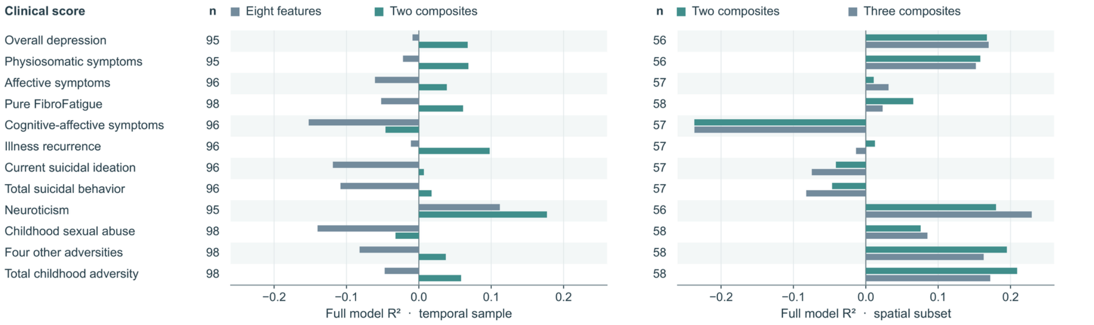



**Figure S18. Individual and joint associations of CAP composites with clinical scores.** (A) Separate models of temporal rigidity, CAP2 recruitment and spatial reorganization. Cells show standardized coefficients ($\beta$), and bars indicate additional variance explained beyond age, sex, BMI, MetS and smoking. (B) Two- and three-composite models. Cells show conditional $\beta$ values, and bars and q values refer to the joint tests. The models use different samples. The matched spatial increment is reported in Table S**13**. (C) Mean held-out $R^2$ over 20 repeats of fivefold cross-validation using identical participants and partitions within each comparison. Asterisks denote coefficient tests and bold q values denote model tests passing within-family FDR correction at 0.05.

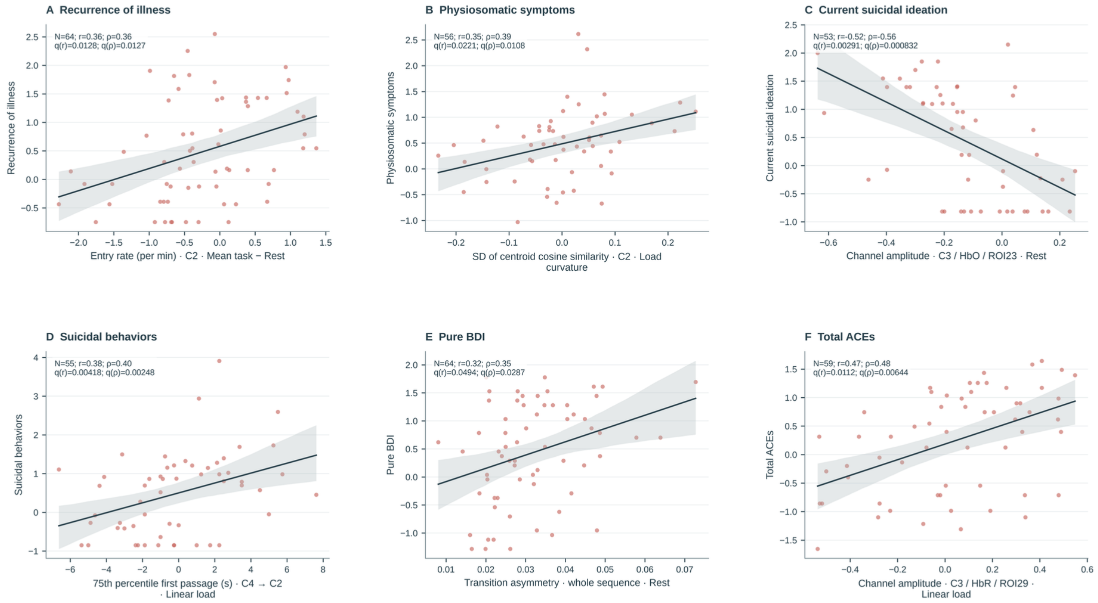


**Figure S19. Within-MDD correlations of joint CAP features with clinical scores.** (A) Recurrence and the mean-task-minus-rest change in CAP2 entry rate. (B) Physiosomatic symptoms and load curvature of within-state variability in CAP2 frame-to-centroid cosine similarity. (C) Current suicidal ideation and resting CAP3 HbO amplitude in the right postcentral gyrus (ROI23). (D) Suicidal behavior and the linear load contrast in the 75th percentile of CAP4-to-CAP2 first-passage latency. (E) Cognitive-affective symptoms and resting transition asymmetry. (F) Childhood adversity and the linear load contrast in CAP3 HbR amplitude at a second right postcentral channel (ROI29). Lines are descriptive fits with pointwise 95% intervals from 1,500 bootstrap samples. Annotations give unadjusted Pearson $r$ and Spearman $\rho$ with permutation-based within-family $q$ values. No displayed pair passed correction across the full correlation screen (Table S**14**).

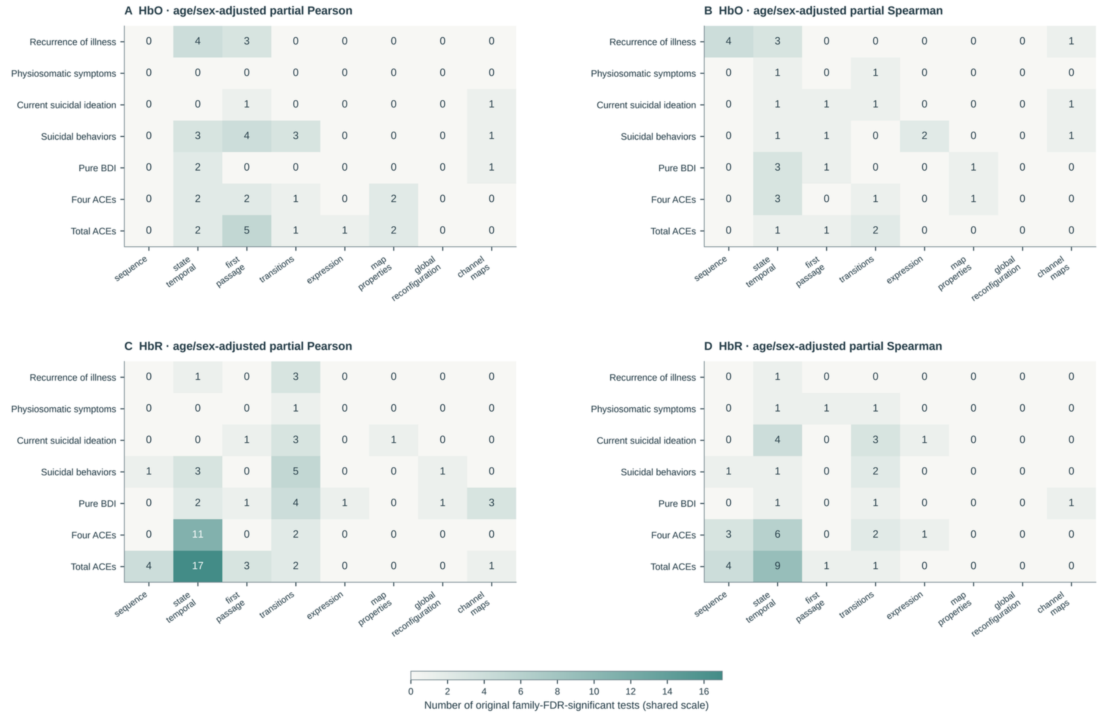


**Figure S20. Clinical partial correlations of separately fitted HbO and HbR CAP features.** (A, B) HbO and (C, D) HbR results using partial Pearson and partial Spearman correlations, respectively. Cells count associations passing within-family FDR correction ($q < 0.05$) for each displayed clinical measure and feature family, on a common color scale. Analyses were restricted to major depressive disorder and adjusted for age and sex; Spearman analyses used ranked variables and covariates before residualization. The panels summarize 192 significant test rows from 26,636 eligible tests across the two atlases. Related features, conditions and correlation methods can contribute multiple rows, so counts do not represent independent findings. These adjusted separate-atlas associations differ from the unadjusted joint-atlas associations in Figure S19. CAP, coactivation pattern; HbO/HbR, oxygenated/deoxygenated hemoglobin; ACEs, adverse childhood experiences; BDI, Beck Depression Inventory; ROI in a clinical label, recurrence of illness.

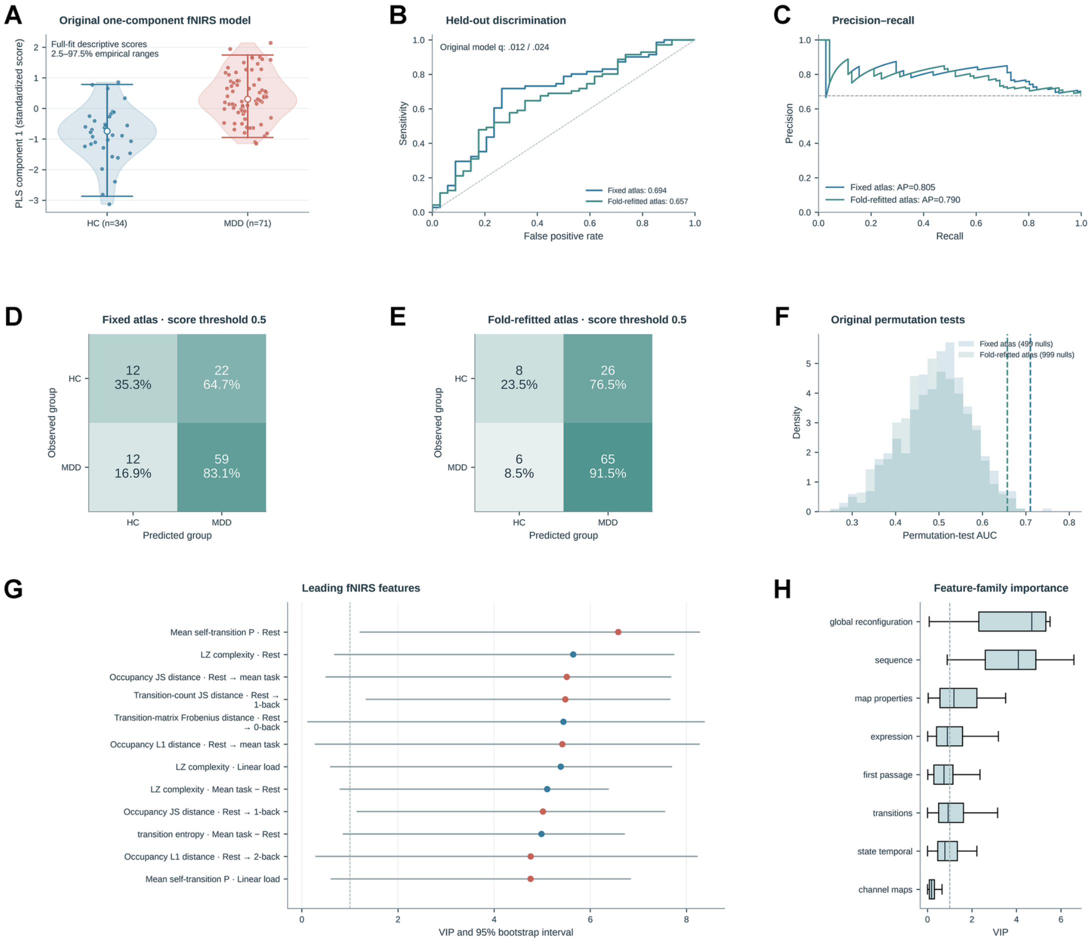


**Figure S21. Discrimination of major depressive disorder using joint HbO–HbR CAP features.** (A) Full-sample scores for the one-component PLS-DA model (71 MDD, 34 HC). Points show participants, with medians and empirical 2.5th–97.5th percentiles. (B, C) Receiver operating characteristic and precision–recall curves for the fixed atlas (mean out-of-fold scores across five repeats) and training-fold atlases (one fivefold partition). The horizontal line in C marks MDD prevalence. (D, E) Confusion matrices at a threshold of 0.5. (F) Null AUC distributions from 499 fixed-atlas and 999 training-fold permutations. Dashed lines mark observed AUCs, using the first repetition for the fixed atlas. Model-level q values cover four imaging representations. (G) Top 12 VIP scores with conditional 95% intervals from 300 stratified bootstrap refits. Coral and blue denote positive and negative coefficients. (H) VIP distributions by feature family (medians, interquartile ranges and 1.5-IQR whiskers). PLS-DA, partial least squares discriminant analysis. AUC, area under the receiver operating characteristic curve. AP, average precision. VIP, variable importance in projection.

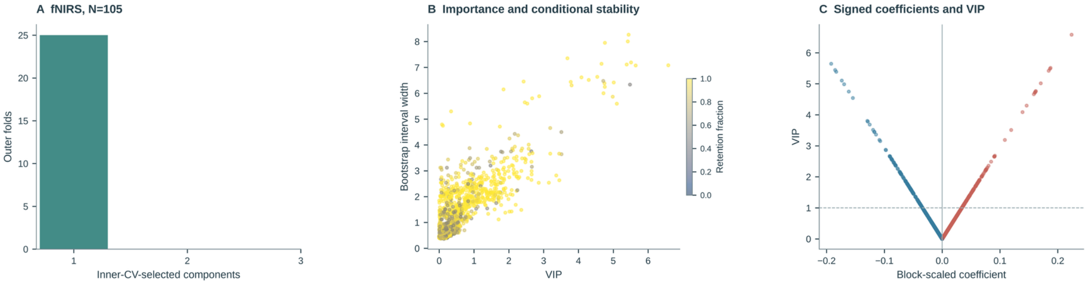



**Figure S22. PLS component selection and feature-importance stability.** (A) Numbers of PLS components selected in 25 outer training folds for the joint HbO–HbR imaging-only model (71 participants with MDD and 34 healthy controls). One component was selected in every outer fold and in the full-sample fit. (B) VIP scores against the width of their conditional 95% bootstrap intervals. Color indicates the fraction of 300 stratified refits retaining each feature. (C) Fitted coefficients and VIP scores. PLS, partial least squares. VIP, variable importance in projection.

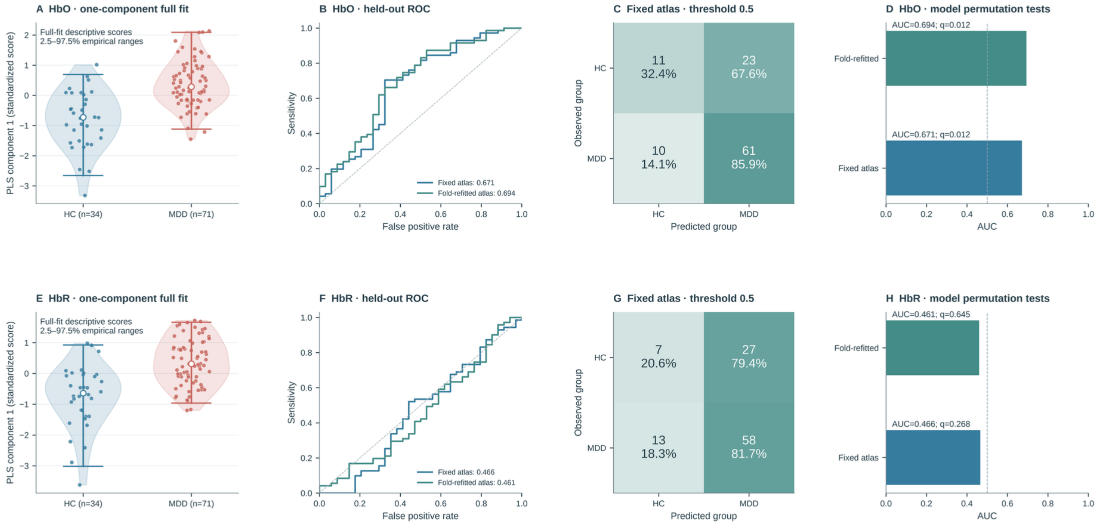



**Figure S23. PLS-DA using separately fitted HbO and HbR CAP features.** (A–D) HbO and (E–H) HbR imaging-only models, evaluated in 34 healthy controls and 71 participants with major depressive disorder. (A, E) Full-sample score distributions for the selected one-component models, with individual observations, medians and empirical 2.5th–97.5th percentile ranges. (B, F) Receiver operating characteristic curves for fixed-atlas and training-fold-atlas validation. (C, G) Fixed-atlas confusion matrices based on mean out-of-fold scores and a threshold of 0.5. (D, H) AUC estimates with model-level permutation/FDR significance; nonsignificant HbR results are retained. Fixed-atlas scores were averaged over five repeated nested cross-validation runs; the sensitivity analysis reconstructed CAPs in training folds. Full-fit score separation is descriptive. PLS-DA, partial least squares discriminant analysis; AUC, area under the receiver operating characteristic curve; CAP, coactivation pattern; HbO/HbR, oxygenated/deoxygenated hemoglobin.

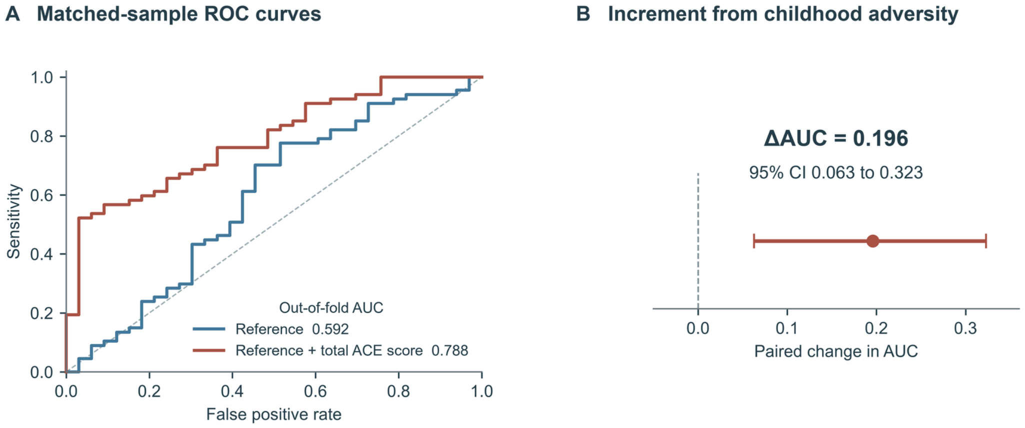


**Figure S24. Incremental discrimination from total childhood adversity in the joint fNIRS model.** (A) Receiver operating characteristic curves based on mean out-of-fold predictions for the same 67 participants with MDD and 33 healthy controls. The reference model included joint fNIRS CAP features, sex, body mass index and metabolic syndrome. The extended model added the total score for adverse childhood experiences. (B) Paired difference in area under the curve (AUC). The point shows the AUC increment and the horizontal line its 95% percentile interval from 1,000 diagnosis-stratified participant bootstrap samples of the fixed out-of-fold scores.

### Supplementary Tables

#### Table S1. Cohort accounting, signal quality and stability of the four-state CAP solutions

Related to Figure 1 and Figures S3a and S3b. The paired analysis included 105 units (71 MDD and 34 HC). All 12 clinical measures were available for 97 units (63 MDD and 34 HC). Group effects below are age- and sex-adjusted MDD−HC differences. Alternative pulse-quality thresholds are compared with the primary 3-dB mask.

##### A. Signal-quality comparisons

| Recording/measure | n MDD/HC | MDD mean | HC mean | Difference [95% CI] | p | q |
| --- | --- | --- | --- | --- | --- | --- |
| 0-back / Valid CAP samples at 1 Hz (%) | 71/34 | 94.222 | 95.210 | −1.188 [−4.001, 1.625] | 0.3922 | 0.7844 |
| 1-back / Valid CAP samples at 1 Hz (%) | 71/34 | 93.672 | 95.749 | −2.218 [−4.988, 0.551] | 0.1584 | 0.6336 |
| 2-back / Valid CAP samples at 1 Hz (%) | 71/34 | 94.205 | 94.451 | −0.517 [−3.853, 2.818] | 0.7456 | 0.9926 |
| NBack / Usable long-separation channels (n) | 71/34 | 69.380 | 69.618 | 0.591 [−3.798, 4.980] | 0.7840 | 0.7840 |
| NBack / Retained recording samples (%) | 71/34 | 84.843 | 85.063 | −0.604 [−3.247, 2.040] | 0.6284 | 0.9516 |
| Rest / Valid CAP samples at 1 Hz (%) | 71/34 | 93.044 | 93.079 | −0.010 [−2.266, 2.246] | 0.9926 | 0.9926 |
| Rest / Usable long-separation channels (n) | 71/34 | 69.930 | 72.588 | −1.908 [−6.706, 2.890] | 0.3802 | 0.7604 |
| Rest / Retained recording samples (%) | 71/34 | 93.039 | 93.134 | −0.071 [−2.320, 2.177] | 0.9516 | 0.9516 |

##### B. Channel-quality sensitivity and held-out atlas stability

| Atlas | Threshold (dB) | Participants | Common frames | Agreement (%) | Adjusted Rand index |
| --- | --- | --- | --- | --- | --- |
| HbO | 0 | 105 | 100784 | 96.82 | 0.916 |
| HbR | 0 | 105 | 100784 | 95.84 | 0.891 |
| Joint HbO–HbR | 0 | 105 | 100784 | 96.77 | 0.914 |
| HbO | 6 | 103 | 92186 | 84.85 | 0.635 |
| HbR | 6 | 103 | 92186 | 81.67 | 0.569 |
| Joint HbO–HbR | 6 | 103 | 92186 | 85.36 | 0.645 |

| Atlas | Independent splits | Held-out ARI, mean ± SD | Matched spatial r, mean ± SD |
| --- | --- | --- | --- |
| HbO | 6 | 0.842 ± 0.065 | 0.977 ± 0.002 |
| HbR | 6 | 0.821 ± 0.064 | 0.914 ± 0.031 |
| Joint HbO–HbR | 6 | 0.844 ± 0.057 | 0.982 ± 0.005 |

#### Table S2. Cognitive-domain associations of absolute CAP amplitudes

Related to Figure 1E and Figures S2 and S4c. All 11 domains and all four CAPs are retained for the two joint-atlas readouts and the separate HbO and HbR atlases. Each cell reports Spearman $\rho$; two-sided spatial-rotation p; FDR q. * $q < 0.05$. Tests use the same 70 measured cortical parcels and 10,000 hemisphere-preserving rotations. CAP labels are specific to each atlas.

##### Joint atlas, HbO readout

| Domain<br>Joint atlas, HbO readout | CAP1<br>ρ; p; q | CAP2<br>ρ; p; q | CAP3<br>ρ; p; q | CAP4<br>ρ; p; q |
| --- | --- | --- | --- | --- |
| Affect and regulation | 0.213; 0.5389; 0.7176 | −0.243; 0.2422; 0.4440 | −0.027; 0.7887; 0.9631 | 0.124; 0.7749; 0.8524 |
| Attention | 0.099; 0.5843; 0.7176 | −0.247; 0.1624; 0.3969 | −0.305; 0.0794; 0.4118 | 0.096; 0.6159; 0.7528 |
| Cognitive control | 0.345; 0.1182; 0.2364 | −0.344; 0.0316; 0.1478 | −0.105; 0.5083; 0.7988 | 0.395; 0.0792; 0.1936 |
| Decision and reward | 0.497; 0.0094; 0.0554 | −0.420; 0.0182; 0.1335 | −0.144; 0.3946; 0.7234 | 0.451; 0.0178; 0.0653 |
| Learning and episodic memory | 0.216; 0.4072; 0.6398 | −0.261; 0.2168; 0.4440 | −0.071; 0.6355; 0.9136 | 0.179; 0.4986; 0.6744 |
| Language and semantics | −0.493; 0.0034; 0.0374 * | 0.254; 0.1286; 0.3536 | 0.030; 0.8755; 0.9631 | −0.523; 1.00e-03; 0.0176 * |
| Action and motor control | −0.070; 0.9447; 0.9447 | 0.185; 0.4450; 0.6301 | 0.200; 0.2582; 0.5183 | 0.057; 0.8149; 0.8537 |
| Social cognition | 0.131; 0.6197; 0.7176 | −0.319; 0.0604; 0.2018 | −0.220; 0.1384; 0.5074 | 0.016; 0.9747; 0.9747 |
| Audition and speech | −0.586; 0.0104; 0.0554 | 0.444; 0.0136; 0.1335 | 0.217; 0.2488; 0.5183 | −0.598; 0.0074; 0.0407 * |
| Visual recognition | −0.487; 0.0354; 0.1112 | 0.521; 0.0016; 0.0352 * | 0.242; 0.1806; 0.5183 | −0.432; 0.1084; 0.2385 |
| Working memory | 0.064; 0.7673; 0.8441 | −0.149; 0.5057; 0.6301 | −0.047; 0.8607; 0.9631 | 0.160; 0.5039; 0.6744 |

##### Joint atlas, HbR readout

| Domain<br>Joint atlas, HbR readout | CAP1<br>ρ; p; q | CAP2<br>ρ; p; q | CAP3<br>ρ; p; q | CAP4<br>ρ; p; q |
| --- | --- | --- | --- | --- |
| Affect and regulation | 0.440; 0.2862; 0.5246 | −0.344; 0.5155; 0.6301 | −0.340; 0.4454; 0.7537 | 0.427; 0.3148; 0.5327 |
| Attention | −0.023; 0.8435; 0.8837 | 0.058; 0.9485; 0.9485 | 0.037; 0.9271; 0.9713 | 0.031; 0.7365; 0.8524 |
| Cognitive control | 0.453; 0.0530; 0.1457 | −0.221; 0.4864; 0.6301 | −0.326; 0.2072; 0.5183 | 0.499; 0.0270; 0.0848 |
| Decision and reward | 0.641; 0.0126; 0.0554 | −0.509; 0.0642; 0.2018 | −0.556; 0.0154; 0.1804 | 0.665; 0.0072; 0.0407 * |
| Learning and episodic memory | 0.474; 0.0830; 0.2029 | −0.265; 0.4730; 0.6301 | −0.330; 0.2592; 0.5183 | 0.507; 0.0506; 0.1391 |
| Language and semantics | −0.352; 0.1072; 0.2358 | 0.493; 0.0336; 0.1478 | 0.493; 0.0164; 0.1804 | −0.330; 0.1416; 0.2832 |
| Action and motor control | −0.324; 0.6149; 0.7176 | −0.029; 0.8243; 0.8732 | 0.080; 0.9957; 0.9957 | −0.366; 0.5211; 0.6744 |
| Social cognition | 0.297; 0.3578; 0.6054 | −0.127; 0.7581; 0.8732 | −0.137; 0.7059; 0.9136 | 0.325; 0.2962; 0.5327 |
| Audition and speech | −0.596; 0.0210; 0.0770 | 0.406; 0.2346; 0.4440 | 0.518; 0.0936; 0.4118 | −0.614; 0.0142; 0.0625 |
| Visual recognition | −0.686; 0.0026; 0.0374 * | 0.421; 0.2896; 0.4900 | 0.568; 0.0382; 0.2801 | −0.696; 0.0016; 0.0176 * |
| Working memory | 0.122; 0.5805; 0.7176 | −0.016; 0.8335; 0.8732 | −0.079; 0.6967; 0.9136 | 0.207; 0.4006; 0.6295 |

#### HbO-only atlas

| Domain<br>HbO-only atlas | CAP1<br>ρ; p; q | CAP2<br>ρ; p; q | CAP3<br>ρ; p; q | CAP4<br>ρ; p; q |
|---|---|---|---|---|
| Affect and regulation | 0.122; 0.7067; 0.8041 | −0.214; 0.3146; 0.3845 | −0.334; 0.1668; 0.2293 | 0.065; 0.8439; 0.8733 |
| Attention | 0.125; 0.5591; 0.8041 | −0.268; 0.1434; 0.2629 | −0.218; 0.2920; 0.3569 | 0.083; 0.6849; 0.8733 |
| Cognitive control | 0.314; 0.2096; 0.4611 | −0.314; 0.0570; 0.1254 | −0.318; 0.0950; 0.1741 | 0.316; 0.2624; 0.7215 |
| Decision and reward | 0.444; 0.0176; 0.0968 | −0.418; 0.0208; 0.0763 | −0.550; 0.0040; 0.0220 * | 0.375; 0.0842; 0.3087 |
| Learning and episodic memory | 0.153; 0.5501; 0.8041 | −0.260; 0.2072; 0.2849 | −0.325; 0.1532; 0.2293 | 0.110; 0.7327; 0.8733 |
| Language and semantics | −0.539; 8.00e-04; 0.0088 * | 0.236; 0.1784; 0.2803 | 0.356; 0.0646; 0.1421 | −0.527; 0.0012; 0.0132 * |
| Action and motor control | 0.083; 0.7725; 0.8041 | 0.198; 0.3878; 0.4265 | 0.201; 0.5357; 0.5893 | 0.191; 0.5801; 0.8733 |
| Social cognition | 0.053; 0.8041; 0.8041 | −0.341; 0.0444; 0.1221 | −0.390; 0.0386; 0.1061 | −0.037; 0.8733; 0.8733 |
| Audition and speech | −0.529; 0.0358; 0.1313 | 0.423; 0.0204; 0.0763 | 0.467; 0.0344; 0.1061 | −0.517; 0.0532; 0.2926 |
| Visual recognition | −0.390; 0.1702; 0.4611 | 0.496; 0.0018; 0.0198 * | 0.555; 0.0016; 0.0176 * | −0.330; 0.3450; 0.7589 |
| Working memory | 0.075; 0.7639; 0.8041 | −0.114; 0.6295; 0.6295 | −0.103; 0.6939; 0.6939 | 0.117; 0.6667; 0.8733 |

#### HbR-only atlas

| Domain<br>HbR-only atlas | CAP1<br>ρ; p; q | CAP2<br>ρ; p; q | CAP3<br>ρ; p; q | CAP4<br>ρ; p; q |
|---|---|---|---|---|
| Affect and regulation | 0.357; 0.3982; 0.6257 | −0.090; 0.6971; 0.7668 | 0.050; 0.9277; 0.9277 | 0.331; 0.3322; 0.6090 |
| Attention | −0.007; 0.8269; 0.8269 | −0.264; 0.1390; 0.2548 | −0.242; 0.1132; 0.2490 | −0.056; 0.8981; 0.9513 |
| Cognitive control | 0.406; 0.0838; 0.1843 | −0.448; 0.0080; 0.0176 * | −0.311; 0.0528; 0.1452 | 0.297; 0.1912; 0.4206 |
| Decision and reward | 0.557; 0.0156; 0.0902 | −0.467; 0.0036; 0.0176 * | −0.194; 0.1924; 0.3527 | 0.486; 0.0316; 0.1305 |
| Learning and episodic memory | 0.343; 0.2312; 0.4238 | −0.199; 0.3158; 0.4962 | −0.052; 0.6885; 0.8062 | 0.238; 0.5049; 0.7935 |
| Language and semantics | −0.406; 0.0434; 0.1193 | 0.450; 0.0058; 0.0176 * | 0.345; 0.0168; 0.0924 | −0.362; 0.0326; 0.1305 |
| Action and motor control | −0.201; 0.8023; 0.8269 | 0.011; 0.9675; 0.9675 | −0.140; 0.5573; 0.7663 | −0.137; 0.9103; 0.9513 |
| Social cognition | 0.207; 0.5339; 0.7213 | −0.138; 0.4846; 0.5922 | −0.043; 0.7329; 0.8062 | 0.160; 0.5929; 0.8153 |
| Audition and speech | −0.573; 0.0240; 0.0902 | 0.650; 0.0020; 0.0176 * | 0.484; 0.0090; 0.0924 | −0.492; 0.0356; 0.1305 |
| Visual recognition | −0.581; 0.0246; 0.0902 | 0.484; 0.0064; 0.0176 * | 0.339; 0.0394; 0.1445 | −0.506; 0.0652; 0.1793 |
| Working memory | 0.118; 0.5901; 0.7213 | −0.188; 0.4152; 0.5708 | −0.133; 0.5363; 0.7663 | −0.022; 0.9513; 0.9513 |

#### Table S3. Spatial and cognitive-domain correspondence between the full cohort and the 80% subsample

Joint spatial r is the Pearson correlation between matched centroids. Profile $\rho$ compares the 11 domain coefficients for each readout; the highest-ranked domain was the same in both samples. Domain-level $\rho$ values are spatial Spearman correlations over 70 parcels. Two-sided p values from 10,000 spatial rotations were FDR-corrected across 11 domains and both readouts within each CAP. Related to Figure S3c.

##### A. Correspondence of matched states

| CAP | Joint spatial r | HbO profile $\rho$ | HbR profile $\rho$ | Top domain (HbO / HbR) |
|---|---|---|---|---|
| 1 | 0.9998 | 0.991 | 0.991 | Decision making / Decision making |
| 2 | 0.9984 | 0.982 | 1.000 | Vision / Language |
| 3 | 0.9992 | 1.000 | 0.973 | Vision / Vision |
| 4 | 0.9997 | 0.991 | 1.000 | Decision making / Decision making |

##### B. Cognitive-domain associations meeting $q < 0.05$ in either sample

| CAP | Readout | Cognitive domain | Full cohort $\rho$ | Subsample $\rho$ | Full cohort q | Subsample q |
|---|---|---|---|---|---|---|
| 1 | HbO | Language | −0.493 | −0.488 | 0.037 | 0.045 |
| 1 | HbO | Speech | −0.586 | −0.605 | 0.055 | 0.045 |
| 1 | HbR | Vision | −0.686 | −0.672 | 0.037 | 0.045 |
| 2 | HbO | Vision | 0.521 | 0.476 | 0.035 | 0.057 |
| 4 | HbO | Decision making | 0.451 | 0.460 | 0.065 | 0.044 |
| 4 | HbO | Language | −0.523 | −0.504 | 0.018 | 0.020 |
| 4 | HbO | Speech | −0.598 | −0.610 | 0.041 | 0.023 |
| 4 | HbR | Decision making | 0.665 | 0.654 | 0.041 | 0.037 |
| 4 | HbR | Speech | −0.614 | −0.607 | 0.062 | 0.044 |
| 4 | HbR | Vision | −0.696 | −0.688 | 0.018 | 0.020 |

### Table S4. Joint-CAP spatial expression, reconfiguration and channel-level localization

Related to Figure 2. Part A reports FDR-significant joint-atlas effects for the spatial endpoints represented in Figure 2A–D. Part B reports the seven local effects in Figure 2E. Whole-map geometry and channel amplitudes are distinct endpoints. Effects are age- and sex-adjusted MDD−HC coefficients with HC3 95% CIs. n gives MDD/HC counts. Positive coefficients indicate larger values in MDD. Original two-sided p values and FDR q values are retained. Mean task averages the three loads; linear load = (2-back − 0-back)/2; load curvature = 2-back − 2 × 1-back + 0-back. ROI locations, optical channel identities and network assignments are provided in Table S5.

#### A. Spatial expression and reconfiguration

| Measure | CAP / path | Condition / contrast | n MDD/HC | β [95% CI] | t | p | q |
| --- | --- | --- | --- | --- | --- | --- | --- |
| Mean frame–centroid Euclidean distance | CAP3 | Rest | 71/34 | 0.367 [0.116, 0.617] | 2.908 | 0.0045 | 0.0179 |
| Mean frame–centroid cosine similarity | CAP1 | 1-back | 69/34 | −0.043 [−0.075, −0.011] | −2.653 | 0.0093 | 0.0124 |
| Mean frame–centroid cosine similarity | CAP1 | 2-back − 1-back | 68/34 | 0.046 [0.007, 0.085] | 2.346 | 0.0210 | 0.0437 |
| Mean frame–centroid cosine similarity | CAP3 | 1-back | 71/34 | −0.057 [−0.097, −0.017] | −2.818 | 0.0058 | 0.0116 |
| Mean frame–centroid cosine similarity | CAP4 | 1-back | 71/34 | −0.045 [−0.070, −0.020] | −3.540 | 6.07e-04 | 0.0024 |
| Mean frame–centroid cosine similarity | CAP4 | 2-back − 1-back | 70/34 | 0.039 [0.006, 0.072] | 2.330 | 0.0218 | 0.0437 |
| Mean CAP-map correlation distance | Global | 1-back to 2-back | 61/27 | 0.073 [0.013, 0.132] | 2.429 | 0.0173 | 0.0460 |
| Mean CAP-map correlation distance | Global | Rest to 1-back | 39/24 | 0.093 [0.046, 0.140] | 3.979 | 1.92e-04 | 7.68e-04 |
| Mean CAP-map correlation distance | Global | Rest to mean task | 39/24 | 0.053 [0.011, 0.095] | 2.548 | 0.0135 | 0.0424 |
| Mean CAP-map cosine distance | Global | 1-back to 2-back | 61/27 | 0.078 [0.018, 0.139] | 2.562 | 0.0122 | 0.0460 |
| Mean CAP-map cosine distance | Global | Rest to 1-back | 39/24 | 0.093 [0.047, 0.139] | 4.070 | 1.42e-04 | 7.68e-04 |
| Mean CAP-map cosine distance | Global | Rest to mean task | 39/24 | 0.052 [0.010, 0.094] | 2.482 | 0.0159 | 0.0424 |
| Mean CAP-map Euclidean distance | Global | 1-back to 2-back | 61/27 | 0.894 [0.228, 1.559] | 2.670 | 0.0091 | 0.0460 |
| Mean CAP-map Euclidean distance | Global | Rest to 1-back | 39/24 | 0.832 [0.334, 1.330] | 3.344 | 0.0014 | 0.0038 |
| Mean CAP-map Euclidean distance | Global | Rest to mean task | 39/24 | 0.554 [0.179, 0.929] | 2.954 | 0.0045 | 0.0360 |
| Occupancy Jensen–Shannon divergence | Global | Rest to 1-back | 71/34 | 0.011 [0.001, 0.020] | 2.240 | 0.0273 | 0.0437 |
| CAP-map correlation distance | CAP1 | 0-back to 1-back | 59/25 | 0.110 [0.038, 0.181] | 3.055 | 0.0031 | 0.0122 |
| CAP-map correlation distance | CAP1 | 1-back to 2-back | 57/26 | 0.098 [0.019, 0.178] | 2.456 | 0.0163 | 0.0325 |
| CAP-map correlation distance | CAP1 | Rest to 0-back | 39/23 | 0.094 [0.025, 0.164] | 2.708 | 0.0089 | 0.0355 |
| CAP-map correlation distance | CAP1 | Rest to 1-back | 38/23 | 0.110 [0.059, 0.161] | 4.326 | 6.19e-05 | 2.47e-04 |
| CAP-map correlation distance | CAP1 | Rest to mean task | 36/22 | 0.075 [0.025, 0.126] | 3.005 | 0.0040 | 0.0161 |
| CAP-map correlation distance | CAP3 | 1-back to 2-back | 61/27 | 0.111 [0.022, 0.200] | 2.489 | 0.0148 | 0.0325 |
| CAP-map correlation distance | CAP3 | Rest to 1-back | 39/24 | 0.173 [0.075, 0.271] | 3.530 | 8.13e-04 | 0.0016 |

| Measure | CAP / path | Condition / contrast | n MDD/HC | β [95% CI] | t | p | q |
|:---|:---:|:---:|:---:|:---:|:---:|:---:|:---:|
| CAP-map correlation distance | CAP3 | Rest to mean task | 39/24 | 0.089 [0.017, 0.162] | 2.460 | 0.0168 | 0.0337 |
| CAP-map correlation distance | CAP4 | Rest to 1-back | 38/24 | 0.062 [0.020, 0.103] | 2.993 | 0.0041 | 0.0054 |
| CAP-map cosine distance | CAP1 | 0-back to 1-back | 59/25 | 0.106 [0.038, 0.174] | 3.096 | 0.0027 | 0.0108 |
| CAP-map cosine distance | CAP1 | 1-back to 2-back | 57/26 | 0.108 [0.030, 0.186] | 2.762 | 0.0071 | 0.0164 |
| CAP-map cosine distance | CAP1 | Rest to 0-back | 39/23 | 0.093 [0.024, 0.162] | 2.688 | 0.0094 | 0.0375 |
| CAP-map cosine distance | CAP1 | Rest to 1-back | 38/23 | 0.104 [0.057, 0.152] | 4.363 | 5.44e-05 | 2.18e-04 |
| CAP-map cosine distance | CAP1 | Rest to mean task | 36/22 | 0.079 [0.030, 0.128] | 3.234 | 0.0021 | 0.0083 |
| CAP-map cosine distance | CAP3 | 1-back to 2-back | 61/27 | 0.117 [0.031, 0.204] | 2.709 | 0.0082 | 0.0164 |
| CAP-map cosine distance | CAP3 | Rest to 1-back | 39/24 | 0.163 [0.073, 0.254] | 3.608 | 6.36e-04 | 0.0013 |
| CAP-map cosine distance | CAP4 | Rest to 1-back | 38/24 | 0.058 [0.017, 0.099] | 2.826 | 0.0064 | 0.0086 |
| CAP-map Euclidean distance | CAP1 | 0-back to 1-back | 59/25 | 1.317 [0.347, 2.287] | 2.702 | 0.0084 | 0.0337 |
| CAP-map Euclidean distance | CAP1 | 1-back to 2-back | 57/26 | 1.561 [0.538, 2.585] | 3.037 | 0.0032 | 0.0130 |
| CAP-map Euclidean distance | CAP1 | Rest to 1-back | 38/23 | 1.475 [0.782, 2.167] | 4.264 | 7.64e-05 | 3.06e-04 |
| CAP-map Euclidean distance | CAP1 | Rest to mean task | 36/22 | 0.985 [0.362, 1.608] | 3.168 | 0.0025 | 0.0101 |
| CAP-map Euclidean distance | CAP2 | 1-back to 2-back | 60/27 | 1.038 [0.177, 1.899] | 2.399 | 0.0187 | 0.0374 |
| CAP-map Euclidean distance | CAP2 | Rest to mean task | 39/24 | 0.594 [0.127, 1.062] | 2.543 | 0.0136 | 0.0272 |
| Map–centroid correlation | CAP1 | 1-back | 59/26 | −0.058 [−0.105, −0.012] | −2.481 | 0.0152 | 0.0303 |
| Map–centroid correlation | CAP1 | Rest | 61/29 | −0.022 [−0.039, −0.004] | −2.472 | 0.0154 | 0.0308 |
| Map–centroid correlation | CAP2 | Rest | 61/29 | −0.067 [−0.116, −0.017] | −2.681 | 0.0088 | 0.0308 |
| Map–centroid correlation | CAP3 | 1-back | 61/27 | −0.099 [−0.175, −0.022] | −2.560 | 0.0122 | 0.0303 |
| Map–centroid correlation | CAP4 | 1-back | 60/27 | −0.050 [−0.094, −0.006] | −2.281 | 0.0251 | 0.0335 |
| Map–centroid cosine similarity | CAP1 | 1-back | 59/26 | −0.057 [−0.100, −0.015] | −2.679 | 0.0089 | 0.0179 |
| Map–centroid cosine similarity | CAP1 | Mean task | 57/25 | −0.049 [−0.087, −0.012] | −2.600 | 0.0111 | 0.0446 |
| Map–centroid cosine similarity | CAP1 | Rest | 61/29 | −0.022 [−0.038, −0.006] | −2.770 | 0.0069 | 0.0275 |
| Map–centroid cosine similarity | CAP2 | Rest | 61/29 | −0.050 [−0.091, −0.008] | −2.366 | 0.0202 | 0.0405 |
| Map–centroid cosine similarity | CAP3 | 1-back | 61/27 | −0.102 [−0.173, −0.031] | −2.842 | 0.0056 | 0.0179 |
| Map–centroid cosine similarity | CAP3 | Rest | 61/29 | −0.038 [−0.075, -8.72e-04] | −2.035 | 0.0450 | 0.0450 |
| Map–centroid cosine similarity | CAP4 | 1-back | 60/27 | −0.047 [−0.089, −0.006] | −2.268 | 0.0259 | 0.0345 |
| Map–centroid cosine similarity | CAP4 | Rest | 61/29 | −0.019 [−0.038, −0.001] | −2.103 | 0.0384 | 0.0450 |

#### B. Channel-level effects corresponding to the main spatial panels

| CAP / ROI | Channel measure / readout | Contrast | n MDD/HC | $\beta$ [95% CI] | t | p | q |
| --- | --- | --- | --- | --- | --- | --- | --- |
| CAP1; ROI14 | Absolute channel-amplitude change; HbO | 1-back − 0-back | 52/25 | 0.187 [0.081, 0.292] | 3.531 | 7.20e-04 | 0.0439 |
| CAP1; ROI40 | Absolute channel-amplitude change; HbO | 1-back − 0-back | 44/21 | 0.274 [0.115, 0.433] | 3.447 | 0.0010 | 0.0439 |
| CAP2; ROI09 | Signed channel-amplitude change; HbO | 2-back − 1-back | 51/29 | 0.326 [0.148, 0.504] | 3.652 | 4.75e-04 | 0.0404 |
| CAP1; ROI45 | Absolute channel-amplitude change; HbR | 0-back − rest | 47/22 | 0.248 [0.136, 0.360] | 4.430 | 3.70e-05 | 0.0031 |
| CAP1; ROI45 | Joint channel-map Euclidean change; HbO–HbR | 0-back − rest | 47/22 | 0.297 [0.169, 0.425] | 4.633 | 1.78e-05 | 0.0015 |
| CAP1; ROI48 | Joint channel-map Euclidean change; HbO–HbR | 1-back − rest | 59/30 | 0.234 [0.111, 0.356] | 3.792 | 2.79e-04 | 0.0237 |
| CAP1; ROI27 | Joint channel-map Euclidean change; HbO–HbR | 1-back − 0-back | 46/25 | 0.309 [0.139, 0.479] | 3.629 | 5.51e-04 | 0.0469 |

#### Table S5. Complete ROI, optical-channel and cortical-location reference for the 89-channel montage

All 89 montage ROIs are listed in their original numbering. Channel denotes the original acquisition channel; S and D identify the light source and detector. MNI x, y, z are the registered channel coordinates in millimetres, before surface projection. Anatomical names follow the project-provided AAL-based montage grouping; hemisphere follows the sign of MNI x (x = 0 is midline). Network membership is inherited from the Schaefer-400 parcel assigned to the projected cortical location, using the same hemisphere-constrained nearest-labelled-voxel mapping and 10-mm criterion as the cognitive annotation. Parcel IDs identify the Schaefer 2018 400-parcel, seven-network atlas. CAP indicates inclusion in the primary analysis: 85 channels were included; ROI32, ROI35, ROI43 and ROI47 were not. The 85 included channels map to 70 unique parcels. Anatomical and network labels are atlas-based channel annotations.

| ROI | Channel | Source | Detector | MNI x, y, z (mm) | Anatomical region | Yeo-7 network | Schaefer parcel ID | CAP |
|---|---|---|---|---|---|---|---|---|
| ROI01 | CH01 | S01 | D01 | −36, 64, 4 | Left middle frontal gyrus | Frontoparietal control | 137 | Yes |
| ROI02 | CH03 | S02 | D02 | 14, 74, 9 | Right superior frontal gyrus | Default mode | 383 | Yes |
| ROI03 | CH04 | S03 | D02 | 36, 66, 5 | Right middle frontal gyrus | Frontoparietal control | 343 | Yes |
| ROI04 | CH07 | S04 | D01 | −25, 67, 18 | Left superior frontal gyrus | Default mode | 176 | Yes |
| ROI05 | CH08 | S02 | D05 | 1, 66, 20 | Right superior frontal gyrus | Default mode | 382 | Yes |
| ROI06 | CH09 | S05 | D02 | 26, 68, 18 | Right superior frontal gyrus | Default mode | 383 | Yes |
| ROI07 | CH13 | S04 | D05 | −12, 64, 31 | Left superior frontal gyrus | Default mode | 179 | Yes |
| ROI08 | CH14 | S05 | D05 | 14, 65, 32 | Right superior frontal gyrus | Default mode | 385 | Yes |
| ROI09 | CH15 | S05 | D06 | 35, 57, 28 | Right middle frontal gyrus | Salience / ventral attention | 310 | Yes |
| ROI10 | CH20 | S08 | D05 | 0, 56, 40 | Midline superior frontal gyrus | Default mode | 178 | Yes |
| ROI11 | CH21 | S05 | D09 | 24, 55, 40 | Right superior frontal gyrus | Frontoparietal control | 348 | Yes |
| ROI12 | CH23 | S10 | D06 | 51, 42, 24 | Right middle frontal gyrus | Frontoparietal control | 349 | Yes |
| ROI13 | CH28 | S08 | D09 | 13, 49, 51 | Right superior frontal gyrus | Default mode | 389 | Yes |
| ROI14 | CH36 | S09 | D13 | 45, 23, 53 | Right middle frontal gyrus | Frontoparietal control | 352 | Yes |
| ROI15 | CH39 | S12 | D10 | −61, 9, 30 | Left inferior frontal gyrus | Dorsal attention | 90 | Yes |
| ROI16 | CH44 | S14 | D13 | 35, 18, 61 | Right middle frontal gyrus | Frontoparietal control | 354 | Yes |
| ROI17 | CH49 | S17 | D10 | −65, −2, 25 | Left postcentral gyrus | Somatomotor | 44 | Yes |
| ROI18 | CH50 | S12 | D16 | −58, −5, 46 | Left postcentral gyrus | Somatomotor | 47 | Yes |
| ROI19 | CH56 | S15 | D19 | 61, −5, 46 | Right postcentral gyrus | Somatomotor | 248 | Yes |
| ROI20 | CH60 | S17 | D16 | −64, −15, 41 | Left postcentral gyrus | Somatomotor | 44 | Yes |
| ROI21 | CH63 | S19 | D17 | −13, 0, 74 | Left superior frontal gyrus | Salience / ventral attention | 113 | Yes |
| ROI22 | CH66 | S20 | D19 | 54, −15, 59 | Right postcentral gyrus | Somatomotor | 251 | Yes |
| ROI23 | CH67 | S21 | D19 | 66, −16, 41 | Right postcentral gyrus | Somatomotor | 249 | Yes |
| ROI24 | CH70 | S17 | D21 | −68, −26, 32 | Left postcentral gyrus | Salience / ventral attention | 94 | Yes |
| ROI25 | CH72 | S18 | D22 | −43, −26, 68 | Left postcentral gyrus | Somatomotor | 59 | Yes |
| ROI26 | CH73 | S24 | D17 | −23, −15, 76 | Left precentral gyrus | Somatomotor | 61 | Yes |
| ROI27 | CH74 | S19 | D23 | −1, −9, 73 | Left postcentral gyrus | Salience / ventral attention | 113 | Yes |

| ROI | Channel | Source | Detector | MNI x, y, z (mm) | Anatomical region | Yeo-7 network | Schaefer parcel ID | CAP |
|---|---|---|---|---|---|---|---|---|
| ROI28 | CH76 | S20 | D24 | 44, −24, 68 | Right postcentral gyrus | Somatomotor | 255 | Yes |
| ROI29 | CH78 | S21 | D25 | 70, −27, 31 | Right postcentral gyrus | Salience / ventral attention | 299 | Yes |
| ROI30 | CH82 | S23 | D22 | −50, −38, 60 | Left postcentral gyrus | Somatomotor | 52 | Yes |
| ROI31 | CH02 | S02 | D01 | −14, 73, 9 | Left superior frontal gyrus | Default mode | 176 | Yes |
| ROI32 | CH05 | S01 | D03 | −51, 46, 1 | Left inferior frontal gyrus | Frontoparietal control | 135 | No |
| ROI33 | CH06 | S01 | D04 | −44, 54, 14 | Left middle frontal gyrus | Frontoparietal control | 137 | Yes |
| ROI34 | CH10 | S03 | D06 | 46, 55, 14 | Right middle frontal gyrus | Frontoparietal control | 345 | Yes |
| ROI35 | CH11 | S03 | D07 | 52, 48, 1 | Right inferior frontal gyrus | Frontoparietal control | 342 | No |
| ROI36 | CH12 | S04 | D04 | −35, 56, 27 | Left middle frontal gyrus | Salience / ventral attention | 106 | Yes |
| ROI37 | CH16 | S06 | D03 | −56, 33, 12 | Left inferior frontal gyrus | Default mode | 175 | Yes |
| ROI38 | CH17 | S06 | D04 | −49, 40, 24 | Left middle frontal gyrus | Frontoparietal control | 139 | Yes |
| ROI39 | CH18 | S07 | D04 | −43, 41, 33 | Left middle frontal gyrus | Frontoparietal control | 139 | Yes |
| ROI40 | CH19 | S04 | D08 | −23, 54, 39 | Left superior frontal gyrus | Default mode | 180 | Yes |
| ROI41 | CH22 | S09 | D06 | 44, 41, 35 | Right middle frontal gyrus | Frontoparietal control | 351 | Yes |
| ROI42 | CH24 | S10 | D07 | 58, 35, 13 | Right inferior frontal gyrus | Frontoparietal control | 346 | Yes |
| ROI43 | CH25 | S11 | D03 | −57, 24, 2 | Left inferior frontal gyrus | Default mode | 172 | No |
| ROI44 | CH26 | S07 | D08 | −33, 39, 45 | Left middle frontal gyrus | Frontoparietal control | 142 | Yes |
| ROI45 | CH27 | S08 | D08 | −12, 49, 50 | Left superior frontal gyrus | Default mode | 183 | Yes |
| ROI46 | CH29 | S09 | D09 | 34, 40, 46 | Right middle frontal gyrus | Frontoparietal control | 351 | Yes |
| ROI47 | CH30 | S16 | D07 | 59, 26, 2 | Right inferior frontal gyrus | Default mode | 378 | No |
| ROI48 | CH31 | S06 | D10 | −59, 20, 22 | Left inferior frontal gyrus | Default mode | 175 | Yes |
| ROI49 | CH32 | S07 | D11 | −43, 21, 52 | Left middle frontal gyrus | Default mode | 182 | Yes |
| ROI50 | CH33 | S13 | D08 | −23, 35, 56 | Left superior frontal gyrus | Default mode | 184 | Yes |
| ROI51 | CH34 | S08 | D12 | 1, 39, 55 | Right superior frontal gyrus | Default mode | 389 | Yes |
| ROI52 | CH35 | S14 | D09 | 24, 35, 57 | Right superior frontal gyrus | Default mode | 390 | Yes |
| ROI53 | CH37 | S10 | D14 | 61, 22, 22 | Right inferior frontal gyrus | Default mode | 378 | Yes |
| ROI54 | CH38 | S11 | D10 | −63, 8, 11 | Left inferior frontal gyrus | Somatomotor | 40 | Yes |
| ROI55 | CH40 | S12 | D11 | −49, 11, 51 | Left middle frontal gyrus | Default mode | 182 | Yes |
| ROI56 | CH41 | S13 | D11 | −34, 17, 61 | Left middle frontal gyrus | Default mode | 182 | Yes |
| ROI57 | CH42 | S13 | D12 | −13, 26, 65 | Left superior frontal gyrus | Default mode | 188 | Yes |
| ROI58 | CH43 | S14 | D12 | 14, 28, 64 | Right superior frontal gyrus | Default mode | 391 | Yes |
| ROI59 | CH45 | S15 | D13 | 51, 11, 51 | Right middle frontal gyrus | Frontoparietal control | 353 | Yes |
| ROI60 | CH46 | S15 | D14 | 64, 9, 31 | Right inferior frontal gyrus | Somatomotor | 245 | Yes |

| ROI | Channel | Source | Detector | MNI x, y, z (mm) | Anatomical region | Yeo-7 network | Schaefer parcel ID | CAP |
| --- | --- | --- | --- | --- | --- | --- | --- | --- |
| ROI61 | CH47 | S16 | D14 | 65, 10, 12 | Right inferior frontal gyrus | Somatomotor | 242 | Yes |
| ROI62 | CH48 | S11 | D15 | −67, −8, −3 | Left temporal cortex | Default mode | 156 | Yes |
| ROI63 | CH51 | S18 | D11 | −42, 0, 62 | Left precentral gyrus | Dorsal attention | 86 | Yes |
| ROI64 | CH52 | S13 | D17 | −23, 12, 69 | Left superior frontal gyrus | Dorsal attention | 89 | Yes |
| ROI65 | CH53 | S19 | D12 | 0, 15, 67 | Midline superior frontal gyrus | Default mode | 189 | Yes |
| ROI66 | CH54 | S14 | D18 | 25, 13, 69 | Right superior frontal gyrus | Frontoparietal control | 355 | Yes |
| ROI67 | CH55 | S20 | D13 | 44, 1, 62 | Right precentral gyrus | Frontoparietal control | 354 | Yes |
| ROI68 | CH57 | S21 | D14 | 68, −2, 26 | Right postcentral gyrus | Somatomotor | 246 | Yes |
| ROI69 | CH58 | S16 | D20 | 70, −8, −1 | Right temporal cortex | Somatomotor | 232 | Yes |
| ROI70 | CH59 | S17 | D15 | −69, −15, 19 | Left postcentral gyrus | Somatomotor | 44 | Yes |
| ROI71 | CH61 | S18 | D16 | −51, −16, 58 | Left postcentral gyrus | Somatomotor | 51 | Yes |
| ROI72 | CH62 | S18 | D17 | −33, −9, 70 | Left precentral gyrus | Somatomotor | 57 | Yes |
| ROI73 | CH64 | S19 | D18 | 14, 1, 75 | Right superior frontal gyrus | Salience / ventral attention | 317 | Yes |
| ROI74 | CH65 | S20 | D18 | 34, −8, 69 | Right precentral gyrus | Somatomotor | 261 | Yes |
| ROI75 | CH68 | S21 | D20 | 70, −14, 17 | Right postcentral gyrus | Somatomotor | 244 | Yes |
| ROI76 | CH69 | S22 | D15 | −71, −30, 3 | Left temporal cortex | Default mode | 157 | Yes |
| ROI77 | CH71 | S23 | D16 | −60, −28, 51 | Left postcentral gyrus | Dorsal attention | 74 | Yes |
| ROI78 | CH75 | S25 | D18 | 25, −14, 75 | Right precentral gyrus | Somatomotor | 269 | Yes |
| ROI79 | CH77 | S26 | D19 | 64, −30, 51 | Right postcentral gyrus | Salience / ventral attention | 300 | Yes |
| ROI80 | CH79 | S27 | D20 | 73, −29, 3 | Right temporal cortex | Somatomotor | 237 | Yes |
| ROI81 | CH80 | S22 | D21 | −69, −41, 17 | Left temporal cortex | Somatomotor | 37 | Yes |
| ROI82 | CH81 | S23 | D21 | −65, −40, 42 | Left postcentral gyrus | Salience / ventral attention | 95 | Yes |
| ROI83 | CH83 | S24 | D22 | −34, −32, 73 | Left postcentral gyrus | Somatomotor | 59 | Yes |
| ROI84 | CH84 | S24 | D23 | −13, −25, 79 | Left postcentral gyrus | Somatomotor | 68 | Yes |
| ROI85 | CH85 | S25 | D23 | 14, −26, 80 | Right postcentral gyrus | Somatomotor | 268 | Yes |
| ROI86 | CH86 | S25 | D24 | 35, −31, 73 | Right postcentral gyrus | Somatomotor | 259 | Yes |
| ROI87 | CH87 | S26 | D24 | 53, −38, 59 | Right postcentral gyrus | Frontoparietal control | 333 | Yes |
| ROI88 | CH88 | S26 | D25 | 67, −39, 42 | Right postcentral gyrus | Salience / ventral attention | 300 | Yes |
| ROI89 | CH89 | S27 | D25 | 71, −40, 16 | Right temporal cortex | Somatomotor | 238 | Yes |

MNI, Montreal Neurological Institute; ROI, region-of-interest channel identifier; CAP, coactivation pattern. Near-midline channels retain their coordinate-defined hemisphere. For example, ROI27 has MNI x = −1 mm and lies close to the midline. Schaefer parcel membership is a functional parcellation and is distinct from the montage anatomical grouping.

### Table S6. Joint-CAP temporal organization and directed transitions

Related to Figures 3 and 4. FDR-significant joint-atlas effects are reported for the temporal endpoints displayed in the main figures and all directed transition probabilities. Transition predictability equals 1 − normalized transition entropy; start-inclusive entry rates are displayed in Figure 3E. Effects are age- and sex-adjusted MDD−HC coefficients with HC3 95% CIs. n gives MDD/HC counts. Positive coefficients indicate larger values in MDD. Original two-sided p values and FDR q values are retained. Mean task averages the three loads; linear load = (2-back − 0-back)/2; load curvature = 2-back − 2 × 1-back + 0-back.

#### A. Temporal organization

| Measure | CAP / path | Condition / contrast | n MDD/HC | β [95% CI] | t | p | q |
| --- | --- | --- | --- | --- | --- | --- | --- |
| Entry rate ($min^{-1}$) | CAP1 | 0-back | 71/34 | −0.601 [−1.042, −0.161] | −2.709 | 0.0079 | 0.0159 |
| Entry rate ($min^{-1}$) | CAP1 | 1-back | 71/34 | −0.631 [−1.108, −0.154] | −2.625 | 0.0100 | 0.0401 |
| Entry rate ($min^{-1}$) | CAP1 | 2-back | 71/34 | −0.671 [−1.186, −0.155] | −2.580 | 0.0113 | 0.0226 |
| Entry rate ($min^{-1}$) | CAP1 | Mean task | 71/34 | −0.634 [−1.055, −0.214] | −2.994 | 0.0035 | 0.0069 |
| Entry rate ($min^{-1}$) | CAP2 | 2-back | 71/34 | −0.998 [−1.413, −0.583] | −4.773 | 6.15e-06 | 2.46e-05 |
| Entry rate ($min^{-1}$) | CAP2 | 2-back − 0-back | 71/34 | −0.584 [−1.001, −0.166] | −2.774 | 0.0066 | 0.0264 |
| Entry rate ($min^{-1}$) | CAP2 | 2-back − 1-back | 71/34 | −0.908 [−1.419, −0.397] | −3.526 | 6.35e-04 | 0.0025 |
| Entry rate ($min^{-1}$) | CAP2 | 2-back − rest | 71/34 | −0.730 [−1.153, −0.307] | −3.421 | 9.02e-04 | 0.0036 |
| Entry rate ($min^{-1}$) | CAP2 | Linear load | 71/34 | −0.292 [−0.501, −0.083] | −2.774 | 0.0066 | 0.0264 |
| Entry rate ($min^{-1}$) | CAP2 | Mean task | 71/34 | −0.501 [−0.819, −0.183] | −3.125 | 0.0023 | 0.0069 |
| Entry rate ($min^{-1}$) | CAP3 | 0-back | 71/34 | −0.751 [−1.287, −0.216] | −2.782 | 0.0064 | 0.0159 |
| Entry rate ($min^{-1}$) | CAP3 | 2-back | 71/34 | −0.535 [−1.035, −0.035] | −2.121 | 0.0364 | 0.0485 |
| Entry rate ($min^{-1}$) | CAP3 | Mean task | 71/34 | −0.606 [−1.033, −0.178] | −2.807 | 0.0060 | 0.0080 |
| Mean dwell time (s) | CAP3 | 2-back | 71/34 | 1.931 [0.694, 3.168] | 3.096 | 0.0025 | 0.0051 |
| Mean dwell time (s) | CAP3 | Mean task | 71/34 | 1.420 [0.613, 2.227] | 3.491 | 7.15e-04 | 0.0029 |
| Mean dwell time (s) | CAP4 | 2-back | 70/34 | 2.340 [1.110, 3.570] | 3.774 | 2.73e-04 | 0.0011 |
| Mean dwell time (s) | CAP4 | 2-back − rest | 70/34 | 1.976 [0.553, 3.399] | 2.756 | 0.0070 | 0.0279 |
| Mean dwell time (s) | CAP4 | Mean task | 70/34 | 1.178 [0.329, 2.027] | 2.753 | 0.0070 | 0.0140 |
| Mean first-passage latency (s) | CAP2→CAP4 | 0-back − rest | 68/32 | −6.404 [−10.506, −2.301] | −3.098 | 0.0026 | 0.0102 |
| Mean first-passage latency (s) | CAP2→CAP4 | Rest | 71/34 | 6.353 [2.639, 10.068] | 3.393 | 9.87e-04 | 0.0039 |
| Mean first-passage latency (s) | CAP3→CAP1 | 0-back − rest | 68/32 | −4.080 [−7.214, −0.947] | −2.585 | 0.0112 | 0.0450 |
| Mean first-passage latency (s) | CAP3→CAP1 | 2-back − rest | 58/32 | −5.243 [−8.401, −2.084] | −3.299 | 0.0014 | 0.0056 |
| Mean first-passage latency (s) | CAP3→CAP1 | Mean task − rest | 52/30 | −4.129 [−7.004, −1.255] | −2.860 | 0.0054 | 0.0217 |

| Measure | CAP / path | Condition / contrast | n MDD/HC | β [95% CI] | t | p | q |
|---|---|---|---|---|---|---|---|
| Mean first-passage latency (s) | CAP3→CAP1 | Rest | 71/34 | 5.370 [2.794, 7.947] | 4.135 | 7.34e-05 | 2.94e-04 |
| Mean self-transition probability | Global | 0-back | 71/34 | 0.028 [0.006, 0.050] | 2.503 | 0.0139 | 0.0301 |
| Mean self-transition probability | Global | 2-back | 71/34 | 0.043 [0.021, 0.065] | 3.843 | 2.13e-04 | 4.25e-04 |
| Mean self-transition probability | Global | 2-back − rest | 71/34 | 0.025 [0.008, 0.042] | 2.965 | 0.0038 | 0.0076 |
| Mean self-transition probability | Global | Mean task | 71/34 | 0.031 [0.011, 0.051] | 3.039 | 0.0030 | 0.0060 |
| Median first-passage latency (s) | CAP2→CAP4 | 0-back − rest | 68/32 | −7.453 [−11.905, −3.001] | −3.323 | 0.0013 | 0.0038 |
| Median first-passage latency (s) | CAP2→CAP4 | 2-back | 60/30 | 1.686 [0.550, 2.823] | 2.950 | 0.0041 | 0.0123 |
| Median first-passage latency (s) | CAP2→CAP4 | Mean task | 54/28 | 1.860 [0.487, 3.232] | 2.698 | 0.0085 | 0.0342 |
| Median first-passage latency (s) | CAP2→CAP4 | Rest | 71/34 | 7.034 [2.830, 11.238] | 3.319 | 0.0013 | 0.0038 |
| Median first-passage latency (s) | CAP3→CAP1 | 2-back − rest | 58/32 | −4.394 [−7.727, −1.061] | −2.621 | 0.0104 | 0.0311 |
| Median first-passage latency (s) | CAP3→CAP1 | Rest | 71/34 | 4.625 [1.904, 7.345] | 3.372 | 0.0011 | 0.0032 |
| Normalized Lempel–Ziv complexity | Global | 0-back | 71/34 | −0.046 [−0.083, −0.008] | −2.421 | 0.0173 | 0.0301 |
| Normalized Lempel–Ziv complexity | Global | 2-back | 71/34 | −0.081 [−0.119, −0.043] | −4.203 | 5.70e-05 | 1.93e-04 |
| Normalized Lempel–Ziv complexity | Global | 2-back − rest | 71/34 | −0.051 [−0.084, −0.017] | −2.977 | 0.0036 | 0.0076 |
| Normalized Lempel–Ziv complexity | Global | Mean task | 71/34 | −0.056 [−0.088, −0.024] | −3.489 | 7.20e-04 | 0.0039 |
| Self-transition probability | CAP3 | 2-back | 71/34 | 0.052 [0.013, 0.092] | 2.643 | 0.0095 | 0.0274 |
| Self-transition probability | CAP3 | Mean task | 71/34 | 0.041 [0.012, 0.071] | 2.799 | 0.0061 | 0.0123 |
| Self-transition probability | CAP4 | 0-back | 71/34 | 0.048 [0.016, 0.079] | 2.982 | 0.0036 | 0.0144 |
| Self-transition probability | CAP4 | 0-back − rest | 71/34 | 0.043 [0.010, 0.075] | 2.592 | 0.0110 | 0.0439 |
| Self-transition probability | CAP4 | 2-back | 70/34 | 0.076 [0.016, 0.136] | 2.509 | 0.0137 | 0.0274 |
| Self-transition probability | CAP4 | Mean task | 70/34 | 0.046 [0.016, 0.077] | 3.050 | 0.0029 | 0.0117 |
| Self-transition probability | CAP4 | Mean task − rest | 70/34 | 0.041 [0.009, 0.074] | 2.551 | 0.0122 | 0.0490 |
| Switching rate ($min^{-1}$) | Global | 0-back | 71/34 | −1.674 [−3.002, −0.345] | −2.499 | 0.0141 | 0.0301 |
| Switching rate ($min^{-1}$) | Global | 2-back | 71/34 | −2.628 [−3.962, −1.293] | −3.906 | 1.70e-04 | 4.24e-04 |
| Switching rate ($min^{-1}$) | Global | 2-back − rest | 71/34 | −1.562 [−2.575, −0.549] | −3.060 | 0.0028 | 0.0076 |
| Switching rate ($min^{-1}$) | Global | Mean task | 71/34 | −1.869 [−3.078, −0.661] | −3.069 | 0.0028 | 0.0060 |
| Normalized transition entropy | Global | 0-back | 71/34 | −0.047 [−0.087, −0.008] | −2.387 | 0.0188 | 0.0301 |
| Normalized transition entropy | Global | 2-back | 71/34 | −0.080 [−0.118, −0.042] | −4.198 | 5.80e-05 | 1.93e-04 |
| Normalized transition entropy | Global | 2-back − rest | 71/34 | −0.051 [−0.083, −0.019] | −3.118 | 0.0024 | 0.0076 |

| Measure | CAP / path | Condition / contrast | n MDD/HC | β [95% CI] | t | p | q |
|---|---|---|---|---|---|---|---|
| Normalized transition entropy | Global | Mean task | 71/34 | −0.055 [−0.087, −0.022] | −3.337 | 0.0012 | 0.0039 |

#### B. Directed transition probabilities

| Measure | CAP / path | Condition / contrast | n MDD/HC | β [95% CI] | t | p | q |
|---|---|---|---|---|---|---|---|
| Transition probability | CAP2→CAP4 | 0-back − rest | 71/34 | 0.031 [0.009, 0.053] | 2.780 | 0.0065 | 0.0259 |
| Transition probability | CAP3→CAP1 | 1-back | 71/34 | −0.035 [−0.055, −0.015] | −3.463 | 7.84e-04 | 0.0031 |
| Transition probability | CAP3→CAP1 | Mean task | 71/34 | −0.032 [−0.054, −0.010] | −2.933 | 0.0042 | 0.0123 |
| Transition probability | CAP3→CAP3 | 2-back | 71/34 | 0.052 [0.013, 0.092] | 2.643 | 0.0095 | 0.0381 |
| Transition probability | CAP3→CAP3 | Mean task | 71/34 | 0.041 [0.012, 0.071] | 2.799 | 0.0061 | 0.0123 |
| Transition probability | CAP4→CAP2 | 0-back | 71/34 | −0.032 [−0.057, −0.008] | −2.618 | 0.0102 | 0.0153 |
| Transition probability | CAP4→CAP2 | 0-back − rest | 71/34 | −0.031 [−0.059, −0.004] | −2.282 | 0.0246 | 0.0369 |
| Transition probability | CAP4→CAP4 | 0-back | 71/34 | 0.048 [0.016, 0.079] | 2.982 | 0.0036 | 0.0108 |
| Transition probability | CAP4→CAP4 | 0-back − rest | 71/34 | 0.043 [0.010, 0.075] | 2.592 | 0.0110 | 0.0329 |
| Transition probability | CAP4→CAP4 | 2-back | 70/34 | 0.076 [0.016, 0.136] | 2.509 | 0.0137 | 0.0411 |
| Transition probability | CAP4→CAP4 | Mean task | 70/34 | 0.046 [0.016, 0.077] | 3.050 | 0.0029 | 0.0088 |
| Transition probability | CAP4→CAP4 | Mean task − rest | 70/34 | 0.041 [0.009, 0.074] | 2.551 | 0.0122 | 0.0367 |

Transition probabilities and their coefficients are on the 0–1 scale; multiply by 100 to obtain percentage points. Transition-probability tests retain their original source-state-specific correction.

### Table S7. Task-locked recruitment and load-dependent phase changes in the joint CAP atlas

Related to Figure 5. All four CAPs are retained within each displayed analysis, including nonsignificant results. FirstTrial24 covers 3–27 s after the first trial; Trigger35 covers 4–39 s after the trigger at 1-s resolution; Trigger7 uses seven 5-s bins over the same interval. Original permutation p values and FDR q values are retained. * q < 0.05.

#### A. Age- and sex-adjusted group differences in trajectory shape

| Alignment/load | CAP1<br>n; Ftrace; p; q | CAP2<br>n; Ftrace; p; q | CAP3<br>n; Ftrace; p; q | CAP4<br>n; Ftrace; p; q |
| --- | --- | --- | --- | --- |
| FirstTrial24; 0-back | 105; 2.846; 0.0104; 0.0416 * | 105; 0.962; 0.4182; 0.5576 | 105; 0.752; 0.6034; 0.6034 | 105; 1.380; 0.1996; 0.3992 |
| FirstTrial24; 1-back | 105; 0.673; 0.6822; 0.6822 | 105; 2.491; 0.0240; 0.0960 | 105; 1.580; 0.1340; 0.2680 | 105; 1.328; 0.2246; 0.2995 |
| FirstTrial24; 2-back | 104; 1.931; 0.0684; 0.0912 | 104; 3.443; 0.0054; 0.0108 * | 104; 0.974; 0.3932; 0.3932 | 104; 4.717; 0.0018; 0.0072 * |
| Trigger35; 0-back | 105; 1.841; 0.0796; 0.3080 | 105; 1.050; 0.3710; 0.3710 | 105; 1.073; 0.3462; 0.3710 | 105; 1.531; 0.1540; 0.3080 |
| Trigger35; 1-back | 104; 1.046; 0.3590; 0.3590 | 104; 1.563; 0.1244; 0.2784 | 104; 1.249; 0.2466; 0.3288 | 104; 1.504; 0.1392; 0.2784 |
| Trigger35; 2-back | 103; 1.471; 0.1696; 0.1696 | 103; 3.136; 0.0118; 0.0284 * | 103; 1.743; 0.1014; 0.1352 | 103; 3.143; 0.0142; 0.0284 * |
| Trigger7; 0-back | 105; 1.919; 0.1070; 0.2800 | 105; 0.763; 0.5438; 0.5438 | 105; 1.136; 0.3254; 0.4339 | 105; 1.785; 0.1400; 0.2800 |
| Trigger7; 1-back | 104; 0.962; 0.4196; 0.4196 | 104; 1.791; 0.1142; 0.3656 | 104; 0.983; 0.3998; 0.4196 | 104; 1.489; 0.1828; 0.3656 |
| Trigger7; 2-back | 103; 1.802; 0.1286; 0.1374 | 103; 3.826; 0.0114; 0.0456 * | 103; 1.824; 0.1374; 0.1374 | 103; 3.193; 0.0280; 0.0560 |

Ftrace is the multivariate statistic for the complete demeaned trajectory; it does not test individual time bins.

#### B. Within-participant phase and flow changes, pooled across groups

| Phase contrast/load | CAP1<br>n; Δ [95% CI], pp; p; q | CAP2<br>n; Δ [95% CI], pp; p; q | CAP3<br>n; Δ [95% CI], pp; p; q | CAP4<br>n; Δ [95% CI], pp; p; q |
| --- | --- | --- | --- | --- |
| Late − early occupancy; 0-back | 105; 6.39 [0.65, 12.13]; 0.0326; 0.0652 | 105; −1.02 [−6.46, 4.42]; 0.7242; 0.7242 | 105; 3.06 [−2.87, 8.99]; 0.3132; 0.4176 | 105; −8.43 [−14.70, −2.17]; 0.0108; 0.0432 * |
| Early − pretrigger occupancy; 0-back | 105; −11.13 [−16.05, −6.21]; 4.00e-04; 8.00e-04 * | 105; −3.72 [−8.31, 0.87]; 0.1096; 0.1096 | 105; 4.02 [−0.89, 8.93]; 0.1082; 0.1096 | 105; 10.83 [6.32, 15.34]; 2.00e-04; 8.00e-04 * |
| Late − early entry probability; 0-back | 105; 3.06 [0.70, 5.41]; 0.0024; 0.0048 * | 105; −0.78 [−2.49, 0.93]; 0.3722; 0.4256 | 105; −0.79 [−2.73, 1.15]; 0.4256; 0.4256 | 105; −3.02 [−4.54, −1.50]; 2.00e-04; 8.00e-04 * |
| Late − early maintenance probability; 0-back | 71; 11.23 [4.12, 18.35]; 0.0030; 0.0120 * | 87; 0.45 [−4.62, 5.51]; 0.8616; 0.8616 | 100; 3.74 [−1.75, 9.22]; 0.1836; 0.2448 | 68; −9.55 [−17.23, −1.86]; 0.0118; 0.0236 * |
| Late − early occupancy; 1-back | 102; 4.05 [−2.25, 10.35]; 0.2042; 0.2859 | 102; 3.80 [−2.13, 9.73]; 0.2144; 0.2859 | 102; 2.73 [−3.24, 8.71]; 0.3662; 0.3662 | 102; −10.59 [−17.14, −4.03]; 0.0022; 0.0088 * |
| Early − pretrigger occupancy; 1-back | 105; −5.79 [−11.34, −0.24]; 0.0420; 0.0560 | 105; −6.95 [−11.83, −2.07]; 0.0054; 0.0108 * | 105; 1.89 [−3.17, 6.95]; 0.4620; 0.4620 | 105; 10.85 [6.33, 15.37]; 2.00e-04; 8.00e-04 * |
| Late − early entry probability; 1-back | 105; 0.66 [−1.97, 3.29]; 0.6640; 0.8310 | 104; 0.18 [−1.51, 1.87]; 0.8310; 0.8310 | 105; 1.80 [−0.83, 4.43]; 0.1856; 0.3712 | 105; −2.43 [−3.95, −0.92]; 6.00e-04; 0.0024 * |

| **Phase contrast/load** | **CAP1**<br>**n; Δ [95% CI], pp; p; q** | **CAP2**<br>**n; Δ [95% CI], pp; p; q** | **CAP3**<br>**n; Δ [95% CI], pp; p; q** | **CAP4**<br>**n; Δ [95% CI], pp; p; q** |
| --- | --- | --- | --- | --- |
| Late − early maintenance probability; 1-back | 67; 6.42 [−1.00, 13.84]; 0.0924; 0.1232 | 85; 1.39 [−4.46, 7.23]; 0.6394; 0.6394 | 92; 5.75 [0.64, 10.85]; 0.0292; 0.0584 | 71; −11.48 [−18.19, −4.77]; 0.0010; 0.0040 * |
| Late − early occupancy; 2-back | 104; −4.80 [−11.65, 2.04]; 0.1700; 0.2267 | 104; 8.16 [1.41, 14.91]; 0.0176; 0.0704 | 104; −6.37 [−13.95, 1.22]; 0.0980; 0.1960 | 104; 3.01 [−4.40, 10.42]; 0.4110; 0.4110 |
| Early − pretrigger occupancy; 2-back | 103; −8.46 [−14.15, −2.77]; 0.0048; 0.0096 * | 103; −5.15 [−10.27, −0.03]; 0.0524; 0.0699 | 103; 10.39 [4.92, 15.86]; 6.00e-04; 0.0024 * | 103; 3.22 [−2.26, 8.70]; 0.2452; 0.2452 |
| Late − early entry probability; 2-back | 105; −0.30 [−3.29, 2.68]; 0.8282; 0.8282 | 104; 1.12 [−1.05, 3.30]; 0.3084; 0.6168 | 103; −3.76 [−6.72, −0.79]; 0.0116; 0.0464 * | 105; −0.30 [−2.12, 1.52]; 0.7374; 0.8282 |
| Late − early maintenance probability; 2-back | 48; 6.30 [−4.37, 16.97]; 0.2480; 0.4664 | 68; −3.75 [−12.48, 4.97]; 0.4066; 0.4664 | 76; −4.73 [−10.40, 0.93]; 0.1004; 0.4016 | 65; 3.31 [−5.72, 12.34]; 0.4664; 0.4664 |

Pretrigger, early and late intervals are −5–0, 4–14 and 29–39 s relative to the block trigger. Δ and its CI are percentage points. Entry and maintenance use the respective eligible transition opportunities.

##### C. Group differences in load-related change in late-minus-early occupancy

| **CAP** | **n** | **β [95% CI], pp** | **p** | **q** |
| --- | --- | --- | --- | --- |
| 1 | 104 | 4.27 [−12.91, 21.44] | 0.6200 | 0.6200 |
| 2 | 104 | −23.79 [−40.61, −6.97] | 0.0046 | 0.0184 |
| 3 | 104 | 12.46 [−5.27, 30.19] | 0.1786 | 0.3572 |
| 4 | 104 | 7.07 [−12.69, 26.83] | 0.5000 | 0.6200 |

The participant-level contrast is (late − early occupancy at 2-back) − (late − early occupancy at 0-back); β is the age- and sex-adjusted MDD−HC difference.

##### D. Temporal-alignment sensitivity

| **Alignment/load** | **CAP1**<br>**p; q** | **CAP2**<br>**p; q** | **CAP3**<br>**p; q** | **CAP4**<br>**p; q** |
| --- | --- | --- | --- | --- |
| Trigger35; 0-back | 2.00e-04; 8.00e-04 * | 0.3664; 0.3664 | 0.1548; 0.2064 | 0.0024; 0.0048 * |
| Trigger35; 1-back | 0.0012; 0.0024 * | 0.5724; 0.5724 | 0.1216; 0.1621 | 2.00e-04; 8.00e-04 * |
| Trigger35; 2-back | 0.0372; 0.0744 | 2.00e-04; 8.00e-04 * | 0.1330; 0.1330 | 0.0774; 0.1032 |
| Trigger7; 0-back | 2.00e-04; 8.00e-04 * | 0.2426; 0.2426 | 0.1864; 0.2426 | 0.0034; 0.0068 * |
| Trigger7; 1-back | 0.0024; 0.0048 * | 0.4154; 0.4154 | 0.1038; 0.1384 | 0.0010; 0.0040 * |
| Trigger7; 2-back | 0.1250; 0.1667 | 0.0010; 0.0040 * | 0.1128; 0.1667 | 0.1796; 0.1796 |
| FirstTrial24; 0-back | 0.0822; 0.1664 | 0.3666; 0.3666 | 0.1248; 0.1664 | 0.1056; 0.1664 |
| FirstTrial24; 1-back | 0.0028; 0.0056 * | 0.8508; 0.8508 | 0.0538; 0.0717 | 8.00e-04; 0.0032 * |
| FirstTrial24; 2-back | 0.0474; 0.0632 | 0.0032; 0.0128 * | 0.5066; 0.5066 | 0.0206; 0.0412 * |

Alignment tests use circular shifts of each participant’s state profile relative to task timing.

#### Table S8. Covariate sensitivity of group differences in joint HbO–HbR CAP measures

Each row tests the joint MDD−HC difference in one set of outcomes. All models include age and sex. The q values use Benjamini–Hochberg correction across the 10 tests of expanded models in panel A and the 55 in panel B, separately. The age- and sex-only models were corrected separately across two multivariate and 11 individual-outcome tests, respectively.

##### A. Multivariate group tests

| Outcome set | Added covariate | MDD / HC | Pillai’s V | F | $df_1$, $df_2$ | p | q |
| --- | --- | --- | --- | --- | --- | --- | --- |
| Spatial (3 measures) | Age and sex only | 30 / 22 | 0.293 | 6.351 | 3, 46 | 0.0011 | 0.0011 |
| Spatial (3 measures) | Body mass index | 30 / 22 | 0.245 | 4.863 | 3, 45 | 0.0052 | 0.0064 |
| Spatial (3 measures) | Metabolic syndrome | 30 / 21 | 0.265 | 5.289 | 3, 44 | 0.0033 | 0.0048 |
| Spatial (3 measures) | Psychotropic medication use | 30 / 22 | 0.042 | 0.654 | 3, 45 | 0.5845 | 0.5845 |
| Spatial (3 measures) | Years of education | 30 / 22 | 0.294 | 6.241 | 3, 45 | 0.0012 | 0.0025 |
| Spatial (3 measures) | Smoking status | 30 / 22 | 0.266 | 5.431 | 3, 45 | 0.0028 | 0.0047 |
| Temporal and task (8 measures) | Age and sex only | 69 / 34 | 0.322 | 5.459 | 8, 92 | <0.0001 | <0.0001 |
| Temporal and task (8 measures) | Body mass index | 69 / 34 | 0.312 | 5.147 | 8, 91 | <0.0001 | <0.0001 |
| Temporal and task (8 measures) | Metabolic syndrome | 69 / 33 | 0.321 | 5.308 | 8, 90 | <0.0001 | <0.0001 |
| Temporal and task (8 measures) | Psychotropic medication use | 69 / 34 | 0.200 | 2.843 | 8, 91 | 0.0073 | 0.0081 |
| Temporal and task (8 measures) | Years of education | 69 / 34 | 0.330 | 5.596 | 8, 91 | <0.0001 | <0.0001 |
| Temporal and task (8 measures) | Smoking status | 69 / 34 | 0.300 | 4.867 | 8, 91 | <0.0001 | 0.0001 |

Pillai’s V is the multivariate group statistic. The F test uses the stated numerator and denominator degrees of freedom. BMI, body mass index. MetS, metabolic syndrome. Medication use indicates any recorded use of an antidepressant, benzodiazepine, mood stabilizer or antipsychotic (53 of 71 patients and 0 of 34 controls across the cohort).

#### B. Individual CAP group contrasts (Table S8, continued)

Cells give the MDD−HC coefficient, its 95% confidence interval in brackets and the FDR q value from the HC3 t test. Group sizes are shown for the age- and sex-only, BMI, medication, education and smoking models. Each MetS model included one fewer control. The first three outcomes form the spatial set in panel A and the remaining eight form the temporal and task set. pp, percentage points.

| CAP measure and sample (MDD/HC) | Age and sex only | + BMI | + MetS | + Medication | + Education | + Smoking |
|---|---|---|---|---|---|---|
| CAP3 frame-to-centroid cosine similarity, 1-back<br>71/34 | −0.057<br>[−0.097, −0.017]<br>q = 0.0073 | −0.052<br>[−0.091, −0.012]<br>q = 0.0147 | −0.045<br>[−0.083, −0.007]<br>q = 0.0246 | −0.045<br>[−0.110, 0.020]<br>q = 0.1717 | −0.055<br>[−0.097, −0.012]<br>q = 0.0154 | −0.051<br>[−0.091, −0.010]<br>q = 0.0185 |
| Mean CAP-map correlation distance, rest to 1-back<br>39/24 | 0.093<br>[0.046, 0.140]<br>q = 0.0005 | 0.092<br>[0.042, 0.141]<br>q = 0.0013 | 0.084<br>[0.039, 0.129]<br>q = 0.0013 | 0.072<br>[0.002, 0.142]<br>q = 0.0462 | 0.093<br>[0.046, 0.141]<br>q = 0.0012 | 0.088<br>[0.040, 0.137]<br>q = 0.0014 |
| CAP2 right middle frontal HbO change (ROI09), 2-back − 1-back, standardized amplitude<br>51/29 | 0.326<br>[0.148, 0.504]<br>q = 0.0009 | 0.330<br>[0.150, 0.510]<br>q = 0.0013 | 0.324<br>[0.147, 0.502]<br>q = 0.0013 | 0.324<br>[0.039, 0.610]<br>q = 0.0296 | 0.335<br>[0.149, 0.520]<br>q = 0.0014 | 0.337<br>[0.158, 0.516]<br>q = 0.0012 |
| Normalized Lempel–Ziv complexity, 2-back<br>71/34 | −0.081<br>[−0.119, −0.043]<br>q = 0.0003 | −0.080<br>[−0.120, −0.040]<br>q = 0.0010 | −0.079<br>[−0.119, −0.039]<br>q = 0.0012 | −0.073<br>[−0.116, −0.030]<br>q = 0.0023 | −0.081<br>[−0.121, −0.040]<br>q = 0.0010 | −0.076<br>[−0.114, −0.038]<br>q = 0.0010 |
| Switching rate, 2-back (switches/min)<br>71/34 | −2.63<br>[−3.96, −1.29]<br>q = 0.0005 | −2.65<br>[−4.04, −1.27]<br>q = 0.0012 | −2.60<br>[−3.99, −1.21]<br>q = 0.0012 | −2.39<br>[−3.83, −0.95]<br>q = 0.0028 | −2.60<br>[−4.03, −1.17]<br>q = 0.0013 | −2.48<br>[−3.81, −1.14]<br>q = 0.0013 |
| CAP2 entry rate, 2-back (entries/min)<br>71/34 | −0.998<br>[−1.413, −0.583]<br>q <0.0001 | −0.984<br>[−1.422, −0.547]<br>q = 0.0003 | −0.982<br>[−1.412, −0.551]<br>q = 0.0003 | −1.254<br>[−1.805, −0.703]<br>q = 0.0003 | −1.028<br>[−1.479, −0.577]<br>q = 0.0003 | −0.943<br>[−1.367, −0.520]<br>q = 0.0003 |
| CAP2 entry rate, 2-back − 0-back (entries/min)<br>71/34 | −0.584<br>[−1.001, −0.166]<br>q = 0.0073 | −0.594<br>[−1.014, −0.174]<br>q = 0.0096 | −0.562<br>[−0.996, −0.127]<br>q = 0.0154 | −0.855<br>[−1.454, −0.256]<br>q = 0.0096 | −0.573<br>[−1.012, −0.134]<br>q = 0.0153 | −0.616<br>[−1.049, −0.182]<br>q = 0.0096 |
| CAP3 mean dwell time, 2-back (s)<br>71/34 | 1.93<br>[0.69, 3.17]<br>q = 0.0040 | 1.88<br>[0.52, 3.23]<br>q = 0.0105 | 2.03<br>[0.60, 3.46]<br>q = 0.0096 | 1.96<br>[0.08, 3.85]<br>q = 0.0458 | 1.98<br>[0.68, 3.28]<br>q = 0.0063 | 1.57<br>[0.33, 2.80]<br>q = 0.0168 |
| CAP4 mean dwell time, 2-back (s)<br>70/34 | 2.34<br>[1.11, 3.57]<br>q = 0.0006 | 2.40<br>[1.14, 3.65]<br>q = 0.0012 | 2.26<br>[1.00, 3.52]<br>q = 0.0014 | 1.84<br>[−0.09, 3.77]<br>q = 0.0631 | 2.28<br>[0.94, 3.62]<br>q = 0.0023 | 2.44<br>[1.15, 3.73]<br>q = 0.0012 |
| CAP4-to-CAP2 transition probability, 0-back (pp)<br>71/34 | −3.22<br>[−5.67, −0.78]<br>q = 0.0102 | −3.03<br>[−5.48, −0.58]<br>q = 0.0188 | −3.38<br>[−6.03, −0.74]<br>q = 0.0163 | −3.14<br>[−6.32, 0.04]<br>q = 0.0557 | −3.64<br>[−6.09, −1.19]<br>q = 0.0075 | −2.75<br>[−5.16, −0.34]<br>q = 0.0293 |
| CAP2 late-minus-early occupancy, 2-back − 0-back (pp)<br>70/34 | −23.79<br>[−40.61, −6.97]<br>q = 0.0073 | −23.93<br>[−41.31, −6.54]<br>q = 0.0108 | −25.21<br>[−43.06, −7.36]<br>q = 0.0096 | −23.67<br>[−56.81, 9.47]<br>q = 0.1626 | −23.73<br>[−40.49, −6.97]<br>q = 0.0096 | −23.85<br>[−41.03, −6.66]<br>q = 0.0105 |

### Table S9. Joint associations of temporal and spatial CAP measures with clinical scores

Each model included age, sex, body mass index, metabolic syndrome and smoking. The full model added either eight temporal or three spatial measures. $\Delta R^2$ is the percentage of total score variance added by the CAP set. The HC3 robust F test assessed the set jointly. Benjamini–Hochberg correction covered both sets across outcomes within each clinical family. Wild bootstrap q values used 19,999 resamples. CV $R^2$ is the mean held-out $R^2$ of the full model over 20 repeats of fivefold cross-validation. The final two columns repeat the comparison with MDD status added to both models in the same participants.

| Clinical score | CAP set | n (MDD/HC) | Base $R^2$ | Full $R^2$ | $\Delta R^2$ (%) | HC3 F ($df_1$, $df_2$) | p | q | Wild bootstrap q | CV $R^2$ | $\Delta R^2$ (%) with MDD | q with MDD |
|---|---|---|---|---|---|---|---|---|---|---|---|---|
| Overall depression | Temporal | 95 (62/33) | 0.053 | 0.305 | 25.19 | 4.85 (8, 81) | <0.0001 | 0.0003 | 0.0084 | −0.009 | 0.56 | 0.9666 |
| Physiosomatic symptoms | Temporal | 95 (62/33) | 0.041 | 0.298 | 25.64 | 5.34 (8, 81) | <0.0001 | 0.0001 | 0.0020 | −0.022 | 0.80 | 0.9496 |
| Affective symptoms | Temporal | 96 (63/33) | 0.049 | 0.262 | 21.27 | 3.44 (8, 82) | 0.0019 | 0.0049 | 0.0241 | −0.061 | 0.68 | 0.9496 |
| Pure FibroFatigue | Temporal | 98 (65/33) | 0.028 | 0.267 | 23.90 | 5.11 (8, 84) | <0.0001 | 0.0001 | 0.0008 | −0.052 | 5.93 | 0.9496 |
| Cognitive-affective symptoms | Temporal | 96 (63/33) | 0.040 | 0.177 | 13.69 | 1.62 (8, 82) | 0.1317 | 0.2279 | 0.2096 | −0.152 | 1.88 | 0.9496 |
| Illness recurrence | Temporal | 96 (63/33) | 0.133 | 0.284 | 15.11 | 2.51 (8, 82) | 0.0174 | 0.0347 | 0.0632 | −0.011 | 2.28 | 0.9666 |
| Current suicidal ideation | Temporal | 96 (63/33) | 0.093 | 0.213 | 11.94 | 1.59 (8, 82) | 0.1393 | 0.3099 | 0.3399 | −0.119 | 4.34 | 0.7837 |
| Total suicidal behavior | Temporal | 96 (63/33) | 0.104 | 0.198 | 9.48 | 1.54 (8, 82) | 0.1550 | 0.3099 | 0.3399 | −0.108 | 3.52 | 0.7837 |
| Neuroticism | Temporal | 95 (62/33) | 0.207 | 0.374 | 16.72 | 3.11 (8, 81) | 0.0041 | 0.0081 | 0.0380 | 0.112 | 3.51 | 0.8809 |
| Childhood sexual abuse | Temporal | 98 (65/33) | 0.089 | 0.212 | 12.30 | 1.66 (8, 84) | 0.1216 | 0.2431 | 0.2450 | −0.140 | 7.44 | 0.9345 |
| Four other adversities | Temporal | 98 (65/33) | 0.144 | 0.242 | 9.85 | 1.74 (8, 84) | 0.1019 | 0.2431 | 0.2450 | −0.082 | 3.60 | 0.9345 |
| Total childhood adversity | Temporal | 98 (65/33) | 0.157 | 0.263 | 10.54 | 1.94 (8, 84) | 0.0641 | 0.2431 | 0.2450 | −0.047 | 3.94 | 0.9345 |
| Overall depression | Spatial | 49 (28/21) | 0.122 | 0.267 | 14.57 | 1.60 (3, 40) | 0.2052 | 0.2736 | 0.1941 | −0.150 | 0.14 | 0.9666 |
| Physiosomatic symptoms | Spatial | 49 (28/21) | 0.119 | 0.216 | 9.66 | 0.96 (3, 40) | 0.4197 | 0.4797 | 0.3648 | −0.199 | 0.48 | 0.9496 |
| Affective symptoms | Spatial | 49 (28/21) | 0.104 | 0.307 | 20.33 | 1.76 (3, 40) | 0.1709 | 0.2279 | 0.2096 | −0.150 | 1.28 | 0.9496 |
| Pure FibroFatigue | Spatial | 49 (28/21) | 0.086 | 0.119 | 3.28 | 0.48 (3, 40) | 0.7005 | 0.7005 | 0.6703 | −0.380 | 5.37 | 0.9496 |
| Cognitive-affective symptoms | Spatial | 49 (28/21) | 0.071 | 0.262 | 19.16 | 1.77 (3, 40) | 0.1689 | 0.2279 | 0.2096 | −0.205 | 4.16 | 0.9496 |
| Illness recurrence | Spatial | 49 (28/21) | 0.112 | 0.232 | 12.06 | 0.87 (3, 40) | 0.4635 | 0.4635 | 0.3568 | −0.315 | 0.73 | 0.9666 |
| Current suicidal ideation | Spatial | 49 (28/21) | 0.076 | 0.169 | 9.25 | 0.85 (3, 40) | 0.4760 | 0.6346 | 0.5228 | −0.296 | 0.71 | 0.9616 |
| Total suicidal behavior | Spatial | 49 (28/21) | 0.061 | 0.133 | 7.24 | 0.39 (3, 40) | 0.7625 | 0.7625 | 0.7412 | −0.447 | 1.76 | 0.9616 |
| Neuroticism | Spatial | 49 (28/21) | 0.313 | 0.445 | 13.26 | 1.84 (3, 40) | 0.1562 | 0.1562 | 0.1161 | 0.120 | 1.16 | 0.8867 |
| Childhood sexual abuse | Spatial | 49 (28/21) | 0.150 | 0.179 | 2.90 | 0.36 (3, 40) | 0.7839 | 0.7839 | 0.7173 | −0.238 | 3.29 | 0.9345 |
| Four other adversities | Spatial | 49 (28/21) | 0.254 | 0.321 | 6.70 | 1.17 (3, 40) | 0.3324 | 0.3989 | 0.2532 | −0.088 | 0.65 | 0.9345 |
| Total childhood adversity | Spatial | 49 (28/21) | 0.258 | 0.336 | 7.79 | 1.55 (3, 40) | 0.2163 | 0.3244 | 0.2450 | −0.057 | 0.62 | 0.9345 |

### Table S10. Associations of individual CAP measures with clinical scores

Each cell gives n / standardized $\beta$ on the first line and the within-family q value on the second. Separate models adjusted for age, sex, body mass index, metabolic syndrome and smoking. Benjamini–Hochberg correction covered all 11 measures within each clinical family. Dwell time, normalized Lempel–Ziv (LZ) complexity, switching and entry rates refer to 2-back. Δ CAP2 entry and CAP2 phase represent the 2-back minus 0-back differences in entry rate and late-minus-early occupancy, respectively. CAP4→2 is the 0-back transition probability. Spatial measures are CAP3 frame-to-centroid cosine similarity at 1-back, mean CAP map correlation distance from rest to 1-back and CAP2 right middle frontal HbO change (ROI09, 2-back minus 1-back).

| Outcome | Temporal measures | | | | | | | | Spatial measures | | |
|---|---|---|---|---|---|---|---|---|---|---|---|
| **Clinical score** | **CAP4 dwell** | **LZ complexity** | **Switching rate** | **CAP2 entry** | **CAP3 dwell** | **Δ CAP2 entry** | **CAP4→2 probability** | **CAP2 phase** | **CAP3 similarity** | **CAP map distance** | **CAP2 HbO change** |
| Overall depression | 95 / 0.331<br>q = 0.0011 | 96 / −0.335<br>q = 0.0021 | 96 / −0.327<br>q = 0.0033 | 96 / −0.345<br>q = 0.0085 | 96 / 0.174<br>q = 0.0966 | 96 / −0.221<br>q = 0.0499 | 96 / −0.203<br>q = 0.0956 | 96 / −0.293<br>q = 0.0050 | 96 / −0.254<br>q = 0.0623 | 57 / 0.408<br>q = 0.0546 | 76 / 0.349<br>q = 0.0085 |
| Physiosomatic symptoms | 95 / 0.315<br>q = 0.0052 | 96 / −0.356<br>q = 0.0036 | 96 / −0.346<br>q = 0.0036 | 96 / −0.354<br>q = 0.0091 | 96 / 0.216<br>q = 0.0688 | 96 / −0.214<br>q = 0.0518 | 96 / −0.234<br>q = 0.0518 | 96 / −0.277<br>q = 0.0098 | 96 / −0.196<br>q = 0.1271 | 57 / 0.348<br>q = 0.0827 | 76 / 0.314<br>q = 0.0156 |
| Affective symptoms | 96 / 0.275<br>q = 0.0091 | 97 / −0.297<br>q = 0.0066 | 97 / −0.281<br>q = 0.0095 | 97 / −0.295<br>q = 0.0209 | 97 / 0.160<br>q = 0.1128 | 97 / −0.215<br>q = 0.0518 | 97 / −0.139<br>q = 0.2829 | 97 / −0.313<br>q = 0.0066 | 97 / −0.265<br>q = 0.0743 | 58 / 0.483<br>q = 0.0267 | 76 / 0.357<br>q = 0.0085 |
| Pure FibroFatigue | 99 / 0.232<br>q = 0.0524 | 100 / −0.352<br>q = 0.0066 | 100 / −0.326<br>q = 0.0098 | 100 / −0.364<br>q = 0.0066 | 100 / 0.340<br>q = 0.0206 | 100 / −0.291<br>q = 0.0066 | 100 / −0.155<br>q = 0.1775 | 99 / −0.157<br>q = 0.1679 | 100 / −0.073<br>q = 0.5503 | 60 / 0.251<br>q = 0.1775 | 76 / 0.108<br>q = 0.3888 |
| Cognitive-affective symptoms | 96 / 0.237<br>q = 0.0518 | 97 / −0.192<br>q = 0.0896 | 97 / −0.185<br>q = 0.0903 | 97 / −0.193<br>q = 0.1022 | 97 / 0.101<br>q = 0.3200 | 97 / −0.187<br>q = 0.0794 | 97 / −0.052<br>q = 0.6704 | 97 / −0.257<br>q = 0.0189 | 97 / −0.288<br>q = 0.0605 | 58 / 0.422<br>q = 0.0802 | 76 / 0.304<br>q = 0.0211 |
| Illness recurrence | 96 / 0.208<br>q = 0.0717 | 97 / −0.176<br>q = 0.0760 | 97 / −0.173<br>q = 0.0717 | 97 / −0.236<br>q = 0.0499 | 97 / 0.072<br>q = 0.4235 | 97 / −0.226<br>q = 0.0432 | 97 / −0.067<br>q = 0.5551 | 97 / −0.294<br>q = 0.0039 | 97 / −0.162<br>q = 0.2448 | 58 / 0.344<br>q = 0.0868 | 76 / 0.298<br>q = 0.0272 |
| Current suicidal ideation | 96 / 0.287<br>q = 0.0856 | 97 / −0.189<br>q = 0.1633 | 97 / −0.179<br>q = 0.1633 | 97 / −0.183<br>q = 0.1906 | 97 / 0.140<br>q = 0.2222 | 97 / −0.175<br>q = 0.1633 | 97 / −0.016<br>q = 0.9127 | 97 / −0.117<br>q = 0.3117 | 97 / −0.143<br>q = 0.3117 | 58 / 0.298<br>q = 0.1906 | 76 / 0.251<br>q = 0.1633 |
| Total suicidal behavior | 96 / 0.228<br>q = 0.1633 | 97 / −0.147<br>q = 0.1906 | 97 / −0.147<br>q = 0.1906 | 97 / −0.185<br>q = 0.1633 | 97 / 0.098<br>q = 0.3117 | 97 / −0.183<br>q = 0.1633 | 97 / 0.011<br>q = 0.9127 | 97 / −0.143<br>q = 0.2099 | 97 / −0.065<br>q = 0.7237 | 58 / 0.233<br>q = 0.2432 | 76 / 0.212<br>q = 0.1633 |
| Neuroticism | 96 / 0.231<br>q = 0.0216 | 97 / −0.288<br>q = 0.0125 | 97 / −0.300<br>q = 0.0115 | 97 / −0.250<br>q = 0.0216 | 97 / 0.224<br>q = 0.0276 | 97 / −0.205<br>q = 0.0344 | 97 / −0.024<br>q = 0.8155 | 96 / −0.207<br>q = 0.0243 | 97 / −0.156<br>q = 0.2344 | 58 / 0.355<br>q = 0.0344 | 76 / 0.262<br>q = 0.0216 |
| Childhood sexual abuse | 99 / 0.229<br>q = 0.2357 | 100 / −0.162<br>q = 0.2357 | 100 / −0.149<br>q = 0.2357 | 100 / −0.072<br>q = 0.7072 | 100 / 0.173<br>q = 0.2357 | 100 / −0.123<br>q = 0.4468 | 100 / −0.074<br>q = 0.7072 | 99 / −0.041<br>q = 0.8402 | 100 / −0.012<br>q = 0.9402 | 60 / −0.015<br>q = 0.9402 | 76 / 0.042<br>q = 0.8402 |
| Four other adversities | 99 / 0.093<br>q = 0.4793 | 100 / −0.169<br>q = 0.2357 | 100 / −0.174<br>q = 0.2357 | 100 / −0.185<br>q = 0.2357 | 100 / 0.207<br>q = 0.3041 | 100 / −0.184<br>q = 0.2357 | 100 / −0.007<br>q = 0.9402 | 99 / −0.152<br>q = 0.3337 | 100 / −0.039<br>q = 0.8402 | 60 / 0.162<br>q = 0.5679 | 76 / 0.186<br>q = 0.2357 |
| Total childhood adversity | 99 / 0.106<br>q = 0.4279 | 100 / −0.175<br>q = 0.2357 | 100 / −0.184<br>q = 0.2357 | 100 / −0.177<br>q = 0.2357 | 100 / 0.222<br>q = 0.2357 | 100 / −0.174<br>q = 0.2357 | 100 / −0.009<br>q = 0.9402 | 99 / −0.148<br>q = 0.3337 | 100 / −0.055<br>q = 0.8128 | 60 / 0.168<br>q = 0.5679 | 76 / 0.187<br>q = 0.2357 |

#### Table S11. Separate associations of each CAP composite with clinical scores

Each regression included one composite plus age, sex, body mass index, metabolic syndrome and smoking. $\beta$ denotes the standardized coefficient with its 95% confidence interval from HC3 robust standard errors. $\Delta R^2$ is the additional percentage of total variance explained by that composite. Benjamini–Hochberg correction covered the three single-composite models across outcomes within each clinical family. Sample sizes reflect complete records for each composite and score.

| Outcome | Temporal rigidity | | | | CAP2 recruitment | | | | Spatial reorganization | | | |
|---|---|---|---|---|---|---|---|---|---|---|---|---|
| **Clinical score** | **n** | **$\beta$ [95% CI]** | **$\Delta R^2$ (%)** | **q** | **n** | **$\beta$ [95% CI]** | **$\Delta R^2$ (%)** | **q** | **n** | **$\beta$ [95% CI]** | **$\Delta R^2$ (%)** | **q** |
| Overall depression | 95 | 0.363<br>[0.194, 0.532] | 12.26 | 0.0003 | 96 | −0.391<br>[−0.600, −0.182] | 13.62 | 0.0007 | 57 | 0.404<br>[0.114, 0.694] | 11.89 | 0.0108 |
| Physiosomatic symptoms | 95 | 0.385<br>[0.218, 0.552] | 13.83 | <0.0001 | 96 | −0.391<br>[−0.586, −0.196] | 13.60 | 0.0006 | 57 | 0.352<br>[0.053, 0.650] | 8.99 | 0.0262 |
| Affective symptoms | 96 | 0.307<br>[0.134, 0.481] | 8.81 | 0.0016 | 97 | −0.361<br>[−0.578, −0.143] | 11.47 | 0.0028 | 58 | 0.480<br>[0.187, 0.774] | 16.81 | 0.0031 |
| Pure FibroFatigue | 99 | 0.385<br>[0.172, 0.599] | 13.83 | 0.0016 | 99 | −0.384<br>[−0.549, −0.220] | 12.89 | <0.0001 | 60 | 0.249<br>[−0.044, 0.541] | 4.40 | 0.0939 |
| Cognitive-affective symptoms | 96 | 0.208<br>[0.003, 0.413] | 4.04 | 0.0511 | 97 | −0.282<br>[−0.496, −0.068] | 7.02 | 0.0154 | 58 | 0.418<br>[0.077, 0.759] | 12.73 | 0.0231 |
| Illness recurrence | 96 | 0.187<br>[0.014, 0.359] | 3.26 | 0.0342 | 97 | −0.349<br>[−0.536, −0.162] | 10.74 | 0.0007 | 58 | 0.389<br>[0.062, 0.716] | 11.04 | 0.0247 |
| Current suicidal ideation | 96 | 0.230<br>[0.037, 0.422] | 4.92 | 0.0423 | 97 | −0.232<br>[−0.445, −0.019] | 4.75 | 0.0423 | 58 | 0.350<br>[0.036, 0.664] | 8.92 | 0.0423 |
| Total suicidal behavior | 96 | 0.181<br>[0.013, 0.350] | 3.07 | 0.0423 | 97 | −0.258<br>[−0.448, −0.068] | 5.86 | 0.0423 | 58 | 0.328<br>[0.001, 0.655] | 7.83 | 0.0495 |
| Neuroticism | 96 | 0.327<br>[0.148, 0.506] | 9.96 | 0.0014 | 96 | −0.268<br>[−0.465, −0.072] | 6.41 | 0.0080 | 58 | 0.372<br>[0.109, 0.636] | 9.80 | 0.0080 |
| Childhood sexual abuse | 99 | 0.218<br>[0.022, 0.414] | 4.43 | 0.0768 | 99 | −0.193<br>[−0.405, 0.019] | 3.25 | 0.1114 | 60 | −0.043<br>[−0.316, 0.230] | 0.13 | 0.7534 |
| Four other adversities | 99 | 0.189<br>[0.000, 0.378] | 3.33 | 0.0891 | 99 | −0.249<br>[−0.447, −0.051] | 5.43 | 0.0743 | 60 | 0.203<br>[−0.167, 0.572] | 2.92 | 0.3132 |
| Total childhood adversity | 99 | 0.203<br>[0.016, 0.391] | 3.85 | 0.0768 | 99 | −0.242<br>[−0.439, −0.045] | 5.13 | 0.0743 | 60 | 0.203<br>[−0.169, 0.574] | 2.92 | 0.3132 |

#### Table S12. Joint associations of temporal rigidity and CAP2 recruitment with clinical scores

Both composites entered the model together after age, sex, body mass index, metabolic syndrome and smoking. Joint $\Delta R^2$ and q refer to their combined contribution. Wild q is the adjusted joint test from 19,999 wild bootstrap resamples. The standardized coefficients and HC3 95% confidence intervals account for the other composite. Joint tests and coefficient tests used separate within-family Benjamini–Hochberg corrections across the two- and three-composite models. CV $R^2$ is the mean held-out $R^2$ over 20 repeats of fivefold cross-validation. The sensitivity analysis added diagnosis to both nested models in the same participants.

| Pooled sample | | Joint model | | | | Temporal rigidity | | CAP2 recruitment | | Internal | With diagnosis | |
|---|---|---|---|---|---|---|---|---|---|---|---|---|
| **Clinical score** | **n (MDD/HC)** | **Full $R^2$** | **$\Delta R^2$ (%)** | **q** | **Wild q** | **β [95% CI]** | **q** | **β [95% CI]** | **q** | **CV $R^2$** | **$\Delta R^2$ (%)** | **q** |
| Overall depression | 95 (62/33) | 0.242 | 18.89 | 0.0001 | 0.0006 | 0.256 [0.068, 0.444] | 0.0369 | −0.294 [−0.519, −0.069] | 0.0369 | 0.068 | 0.11 | 0.8135 |
| Physiosomatic symptoms | 95 (62/33) | 0.241 | 19.92 | <0.0001 | 0.0002 | 0.283 [0.093, 0.473] | 0.0399 | −0.282 [−0.494, −0.070] | 0.0648 | 0.068 | 0.54 | 0.7859 |
| Affective symptoms | 96 (63/33) | 0.202 | 15.35 | 0.0011 | 0.0014 | 0.203 [0.013, 0.392] | 0.0819 | −0.293 [−0.529, −0.057] | 0.0754 | 0.039 | 0.16 | 0.7859 |
| Pure FibroFatigue | 98 (65/33) | 0.225 | 19.64 | <0.0001 | 0.0002 | 0.284 [0.039, 0.528] | 0.0788 | −0.279 [−0.463, −0.096] | 0.0399 | 0.061 | 1.92 | 0.7797 |
| Cognitive-affective symptoms | 96 (63/33) | 0.129 | 8.81 | 0.0280 | 0.0213 | 0.119 [−0.101, 0.338] | 0.3357 | −0.250 [−0.484, −0.017] | 0.0819 | −0.046 | 0.43 | 0.7859 |
| Illness recurrence | 96 (63/33) | 0.249 | 11.61 | 0.0019 | 0.0025 | 0.068 [−0.120, 0.257] | 0.5261 | −0.331 [−0.537, −0.126] | 0.0191 | 0.098 | 1.79 | 0.4249 |
| Current suicidal ideation | 96 (63/33) | 0.169 | 7.55 | 0.0274 | 0.0278 | 0.163 [−0.043, 0.369] | 0.2373 | −0.186 [−0.414, 0.042] | 0.2373 | 0.007 | 0.01 | 0.9923 |
| Total suicidal behavior | 96 (63/33) | 0.174 | 7.08 | 0.0209 | 0.0213 | 0.099 [−0.089, 0.287] | 0.2977 | −0.230 [−0.441, −0.018] | 0.2373 | 0.018 | 0.43 | 0.9088 |
| Neuroticism | 95 (62/33) | 0.329 | 12.19 | 0.0019 | 0.0027 | 0.269 [0.073, 0.465] | 0.0382 | −0.165 [−0.380, 0.049] | 0.1620 | 0.177 | 0.71 | 0.5281 |
| Childhood sexual abuse | 98 (65/33) | 0.148 | 5.92 | 0.0614 | 0.0625 | 0.177 [−0.029, 0.382] | 0.1897 | −0.130 [−0.348, 0.089] | 0.3184 | −0.032 | 1.35 | 0.8467 |
| Four other adversities | 98 (65/33) | 0.213 | 6.96 | 0.0215 | 0.0287 | 0.119 [−0.087, 0.326] | 0.3184 | −0.212 [−0.428, 0.003] | 0.1596 | 0.037 | 0.42 | 0.8832 |
| Total childhood adversity | 98 (65/33) | 0.228 | 7.05 | 0.0215 | 0.0287 | 0.139 [−0.064, 0.342] | 0.2639 | −0.197 [−0.407, 0.013] | 0.1638 | 0.058 | 0.21 | 0.8832 |

### Table S13. Incremental contribution of spatial reorganization in the matched sample

Two denotes temporal rigidity and CAP2 recruitment. Three adds spatial reorganization. Both models used the same participants and included age, sex, body mass index, metabolic syndrome and smoking. Spatial gain is the difference between the two $\Delta R^2$ estimates before rounding. The spatial coefficient q tests this increment. Joint q tests all three composites together. Within-family Benjamini–Hochberg correction was applied separately to model and coefficient tests. CV $R^2$ gives mean held-out performance over 20 repeats of the same fivefold splits. The final two columns show the joint contribution of all three composites after adding diagnosis to the baseline and full models.

| Matched sample | | Variance added by CAP composites | | | | Three-composite model, β and q | | | CV $R^2$ | | With diagnosis | |
|---|---|---|---|---|---|---|---|---|---|---|---|---|
| **Clinical score** | **n (MDD/HC)** | **Two $\Delta R^2$ (%)** | **Three $\Delta R^2$ (%)** | **Joint q (three)** | **Spatial gain (%)** | **Rigidity** | **Recruitment** | **Spatial** | **Two** | **Three** | **$\Delta R^2$ (%)** | **Joint q** |
| Overall depression | 56 (33/23) | 26.71 | 29.70 | 0.0005 | 3.00 | 0.215<br>q = 0.1783 | −0.347<br>q = 0.0646 | 0.218<br>q = 0.1951 | 0.167 | 0.170 | 0.53 | 0.8135 |
| Physiosomatic symptoms | 56 (33/23) | 26.53 | 28.21 | 0.0007 | 1.68 | 0.292<br>q = 0.0754 | −0.293<br>q = 0.0975 | 0.163<br>q = 0.3357 | 0.158 | 0.152 | 1.62 | 0.7797 |
| Affective symptoms | 57 (34/23) | 21.93 | 28.83 | 0.0013 | 6.90 | 0.107<br>q = 0.4815 | −0.336<br>q = 0.0819 | 0.331<br>q = 0.0819 | 0.011 | 0.031 | 1.43 | 0.7859 |
| Pure FibroFatigue | 58 (35/23) | 21.77 | 22.01 | 0.0049 | 0.25 | 0.282<br>q = 0.1346 | −0.282<br>q = 0.1178 | 0.062<br>q = 0.7259 | 0.066 | 0.023 | 2.58 | 0.7797 |
| Cognitive-affective symptoms | 57 (34/23) | 11.20 | 17.88 | 0.0426 | 6.68 | 0.027<br>q = 0.8594 | −0.241<br>q = 0.2556 | 0.325<br>q = 0.1472 | −0.237 | −0.237 | 2.45 | 0.7859 |
| Illness recurrence | 57 (34/23) | 18.22 | 21.95 | 0.0087 | 3.73 | 0.081<br>q = 0.5381 | −0.338<br>q = 0.0756 | 0.243<br>q = 0.1951 | 0.013 | −0.013 | 1.05 | 0.8135 |
| Current suicidal ideation | 57 (34/23) | 18.38 | 21.07 | 0.0209 | 2.68 | 0.192<br>q = 0.2687 | −0.268<br>q = 0.2373 | 0.206<br>q = 0.2977 | −0.041 | −0.075 | 2.58 | 0.9088 |
| Total suicidal behavior | 57 (34/23) | 16.84 | 18.87 | 0.0209 | 2.03 | 0.137<br>q = 0.2977 | −0.301<br>q = 0.2373 | 0.179<br>q = 0.2977 | −0.047 | −0.082 | 2.37 | 0.9088 |
| Neuroticism | 56 (33/23) | 11.58 | 16.87 | 0.0105 | 5.28 | 0.213<br>q = 0.1620 | −0.102<br>q = 0.4903 | 0.289<br>q = 0.0995 | 0.180 | 0.229 | 1.85 | 0.5281 |
| Childhood sexual abuse | 58 (35/23) | 21.53 | 25.22 | 0.0187 | 3.69 | 0.320<br>q = 0.0599 | −0.356<br>q = 0.0926 | −0.242<br>q = 0.1897 | 0.076 | 0.085 | 15.89 | 0.3408 |
| Four other adversities | 58 (35/23) | 18.46 | 18.89 | 0.0077 | 0.44 | 0.115<br>q = 0.4228 | −0.372<br>q = 0.0599 | 0.083<br>q = 0.6531 | 0.195 | 0.163 | 6.37 | 0.3408 |
| Total childhood adversity | 58 (35/23) | 18.88 | 19.31 | 0.0077 | 0.43 | 0.164<br>q = 0.2639 | −0.342<br>q = 0.0599 | 0.082<br>q = 0.6531 | 0.209 | 0.172 | 5.14 | 0.3408 |

#### Table S14. Within-MDD associations of CAP features with quantitative clinical scores

Rows A–F correspond to Figure S19A–F. Panels C and F refer to distinct right postcentral channels (ROI23 and ROI29, respectively). Panel E uses the cognitive-affective depressive symptom score (Pure BDI). Each displayed association is reported with both Spearman and complementary Pearson estimates. Analyses are restricted to MDD and use available participant pairs. Two-sided permutation p-values and the original FDR q-values are retained; the six plotted pairs do not form a new correction family. Clinical measures are the supplied transformed scores defined in the Methods.

| Panel / clinical measure | CAP feature/contrast | n | ρ | pρ | qρ | r | pr | qr |
| --- | --- | --- | --- | --- | --- | --- | --- | --- |
| A / Recurrence of illness | Entry rate ($min^{-1}$); CAP2; Mean task − rest | 64 | 0.364 | 0.0032 | 0.0127 | 0.361 | 0.0032 | 0.0128 |
| B / Physiosomatic symptoms | SD of frame–centroid cosine similarity; CAP2; Load curvature | 56 | 0.385 | 0.0036 | 0.0108 | 0.354 | 0.0074 | 0.0221 |
| C / Current suicidal ideation | Channel amplitude; CAP3 / HbO / ROI23; Rest | 53 | −0.560 | 1.60e-05 | 8.32e-04 | −0.522 | 5.60e-05 | 0.0029 |
| D / Total suicidal behavior | First-passage 75th percentile (s); CAP4→CAP2; Linear load | 55 | 0.405 | 0.0025 | 0.0025 | 0.383 | 0.0042 | 0.0042 |
| E / Cognitive-affective depressive symptoms | Transition asymmetry; Global; Rest | 64 | 0.347 | 0.0048 | 0.0287 | 0.324 | 0.0082 | 0.0494 |
| F / Total childhood adversity | Channel amplitude; CAP3 / HbR / ROI29; Linear load | 59 | 0.483 | 1.40e-04 | 0.0064 | 0.467 | 2.44e-04 | 0.0112 |

Linear load was (2-back − 0-back)/2. Load curvature was 2-back − 2 × 1-back + 0-back. Correlations were unadjusted. Screen-wide inference is described in Supplementary Methods SM**9** and the Figure S**19** legend.

### Table S15. PLS-DA performance and paired comparisons of discrimination

Related to Figure S21, Figure S23 and Figure S24. The reference model in the matched sample included joint fNIRS CAP features, sex, BMI and MetS. The extended model added the total ACE score. Fixed-atlas metrics use mean participant scores across five repeated nested fivefold cross-validations; permutation p and q refer to first-repetition AUC (499 permutations). Training-fold validation uses one fivefold partition and 999 permutations. MDD is the positive class; the decision threshold is 0.5.

#### Fixed-atlas imaging sample

| Model | n | AUC | Acc. % | Bal. acc. % | Sens. % | Spec. % | Test AUC | p | q |
|---|---|---|---|---|---|---|---|---|---|
| HbO | 105 | 0.671 | 68.6 | 59.1 | 85.9 | 32.4 | 0.687 | 0.0060 | 0.0120 |
| HbR | 105 | 0.466 | 61.9 | 51.1 | 81.7 | 20.6 | 0.547 | 0.2680 | 0.2680 |
| Separate-atlas feature fusion | 105 | 0.609 | 64.8 | 55.6 | 81.7 | 29.4 | 0.669 | 0.0120 | 0.0160 |
| Joint HbO–HbR | 105 | 0.694 | 67.6 | 59.2 | 83.1 | 35.3 | 0.710 | 0.0040 | 0.0120 |

#### Training-fold CAP validation

| Model | n | AUC | Acc. % | Bal. acc. % | Sens. % | Spec. % | Test AUC | p | q |
|---|---|---|---|---|---|---|---|---|---|
| HbO | 105 | 0.694 | 73.3 | 63.4 | 91.5 | 35.3 | 0.694 | 0.0030 | 0.0120 |
| HbR | 105 | 0.461 | 62.9 | 51.1 | 84.5 | 17.6 | 0.461 | 0.6450 | 0.6450 |
| Joint HbO–HbR | 105 | 0.657 | 69.5 | 57.5 | 91.5 | 23.5 | 0.657 | 0.0120 | 0.0240 |
| Separate-atlas feature fusion | 105 | 0.618 | 68.6 | 56.8 | 90.1 | 23.5 | 0.618 | 0.0360 | 0.0480 |

#### Paired models in the ACE sample

| Model | n | AUC | Acc. % | Bal. acc. % | Sens. % | Spec. % | Test AUC | p | q |
|---|---|---|---|---|---|---|---|---|---|
| Reference | 100 | 0.592 | 68.0 | 57.7 | 88.1 | 27.3 | 0.569 | 0.2060 | 0.2060 |
| Reference + ACE | 100 | 0.788 | 71.0 | 64.5 | 83.6 | 45.5 | 0.751 | 0.0020 | 0.0040 |

#### Paired AUC comparisons for imaging representations and the total ACE score

| Sample/model | Comparator | n | ΔAUC [95% CI] | p | q |
|---|---|---|---|---|---|
| Imaging / Joint HbO–HbR | HbO | 105 | 0.0228 [−0.0406, 0.0874] | 0.5074 | 0.5074 |
| Imaging / Joint HbO–HbR | HbR | 105 | 0.2287 [0.0866, 0.3708] | 0.0022 | 0.0109 |
| Imaging / Joint HbO–HbR | Separate-atlas feature fusion | 105 | 0.0857 [0.0087, 0.1641] | 0.0396 | 0.0567 |
| Reference + ACE | Reference | 100 | 0.1958 [0.0628, 0.3229] | 0.0039 | — |

Positive ΔAUC favors the first model. Comparisons use the same participants and fixed out-of-fold scores. CIs use 1,000 stratified paired bootstrap samples; p values are from paired DeLong tests. The imaging-only q values cover five comparisons. The single ACE contrast used an unadjusted p value.
